# Dissecting genetic and pharmacological discordance at the *SLC5A2* locus: implications for drug-target validation

**DOI:** 10.64898/2026.12.28.26371597

**Authors:** Nismabi A. Nisamudheen, Aayami Jaguri, Fatima Al-Khawaja, Dinesh Velayutham, Puthen Veettil Jithesh

**Affiliations:** College of Health and Life Sciences, Hamad Bin Khalifa University, Doha, Qatar; Weill Cornell Medicine-Qatar, Doha, Qatar; Hamad Medical Corporation, Doha, Qatar; Qatar Precision Health Institute, Doha, Qatar; Pharmacology and Therapeutics, Institute of Systems, Molecular and Integrative Biology, University of Liverpool, Liverpool, United Kingdom

**Author notes:** **Corresponding author:** Professor Puthen Veettil Jithesh, PhD FRSB, College of Health & Life Sciences, Hamad Bin Khalifa University, Education City, Doha, Qatar.

**Keywords:** Mendelian randomization, SGLT2 inhibitors, SLC5A2, blood pressure, hypertension, colocalization, eQTL, drug target, HbA1c, red blood cells

## Abstract

**Background:** Genetic proxies of drug targets are increasingly used to prioritize cardiovascular therapies, but validation against a single pharmacological phenotype may not establish target specificity. We examined whether genetic proxies of sodium–glucose cotransporter 2 (SGLT2) inhibition reproduce established glycemic and blood pressure (BP) effects.

**Methods:** Fourteen HbA1c-associated *SLC5A2* cis-variants were evaluated against systolic and diastolic BP and hypertension in UK Biobank, and hypertension and type 2 diabetes in FinnGen. Linkage disequilibrium–adjusted Mendelian randomization was complemented by colocalization, expression-anchored analyses, tissue-specific expression look-ups, and assessment of neighboring-gene and erythrocytic associations.

**Results:** Per genetically predicted SD lower HbA1c, systolic BP was higher by 0.42 SD (95% CI, 0.19–0.65) and diastolic BP by 0.27 SD (0.10–0.43). Independent hypertension and type 2 diabetes estimates were imprecise. Instruments were associated with lower random glucose and substantially lower red cell distribution width. Whole-blood SLC5A2 expression and HbA1c signals showed evidence of distinct causal variants (posterior probability >0.99). Lower genetically predicted blood SLC5A2 expression was associated with lower systolic BP but higher HbA1c. Shared regulatory signals involving neighboring genes limited target-specific attribution. Kidney and blood expression associations differed in direction.

**Conclusions:** HbA1c-anchored and expression-anchored genetic proxies at the SLC5A2 locus exhibit discordant glycemic and cardiovascular association profiles. Erythrocytic associations, tissue-dependent regulation, and shared cis-regulatory architecture limit confident target-specific attribution. These findings highlight the distinction between biomarker association and pharmacological target modulation and support multidimensional evaluation of genetic drug-target proxies in genomics-driven therapeutic development and precision medicine.

## Background

Human genetic evidence is increasingly used to inform cardiovascular therapeutic development, including drug-target prioritization, identification of repurposing opportunities, and prediction of adverse effects. Drug-target Mendelian randomization (MR) provides a means of investigating the potential consequences of therapeutic target modulation using naturally occurring genetic variation in or near genes encoding drug targets [1–3]. Genetic instruments are commonly selected based on their associations with target gene expression, protein abundance, or downstream biomarkers of pharmacological activity. However, the interpretation of such analyses depends on the extent to which the selected variants capture the biological processes relevant to the intended therapeutic intervention. Association with an established pharmacological biomarker does not necessarily establish target specificity, particularly when the biomarker is influenced by multiple biological pathways or the target locus exhibits complex regulatory architecture.

Sodium–glucose cotransporter 2 (SGLT2), encoded by *SLC5A2*, provides a particularly informative model for investigating this challenge. SGLT2 is predominantly expressed in the renal proximal tubule, where it mediates glucose and sodium reabsorption [4,5]. Although initially developed as glucose-lowering agents, SGLT2 inhibitors have demonstrated substantial cardiovascular and renal benefits in randomized controlled trials [6–8]. Meta-analyses have also consistently reported reductions in systolic blood pressure (BP) of approximately 3–4 mmHg and diastolic BP of 1.5–2 mmHg [9–11]. Several mechanisms may contribute to these effects, including natriuresis, osmotic diuresis, modulation of neurohormonal pathways, and changes in body weight [5,12]. The well-characterized glycemic and hemodynamic effects of SGLT2 inhibitors therefore provide complementary pharmacological benchmarks against which candidate genetic proxies can be evaluated.

Previous drug-target MR studies have predominantly used *SLC5A2* cis-variants associated with lower glycated hemoglobin (HbA1c) to proxy SGLT2 inhibition [13,14]. These instruments have been associated with several cardiovascular and renal outcomes, including coronary artery disease, heart failure, atrial fibrillation, stroke, and estimated glomerular filtration rate [13–16]. However, their associations with BP and hypertension have received comparatively limited attention [17–19]. Whether HbA1c-anchored genetic instruments reproduce the broader pharmacological profile of SGLT2 inhibition remains incompletely understood.

Several biological and methodological considerations complicate the interpretation of these instruments. First, HbA1c reflects both glycemic exposure and erythrocyte physiology; genetic associations with HbA1c may therefore arise independently of glucose metabolism [20]. Second, cis-variants can influence the expression of multiple neighboring genes, limiting confident attribution of their associations to a single therapeutic target. Third, genetically regulated gene expression may differ across tissues, and lifelong genetically mediated changes in target expression need not reproduce the functional consequences of pharmacological protein inhibition [2,3]. Finally, correlation among cis-variants, exposure–outcome sample overlap, and uncertainty regarding shared causal variants may affect the reliability and biological attribution of drug-target MR estimates [21–23]. These considerations are particularly relevant to SGLT2, given its specialized renal function and previous reports of inconsistent associations across genetic instrument strategies [24,25].

In this study, we used the *SLC5A2* locus to investigate the biological and pharmacological validity of genetic drug-target proxies. We evaluated HbA1c-anchored instruments against BP, hypertension, and glycemic phenotypes using linkage disequilibrium–aware MR and independent outcome assessment, and complemented these analyses with regional colocalization, expression-anchored MR, tissue-specific expression, neighboring-gene regulatory characterization, and glycemic and erythrocytic association profiles. We hypothesized that evaluating genetic instruments across complementary pharmacological phenotypes and molecular characteristics would provide greater insight into proxy validity than reliance on glycemic associations alone, and we used the findings to inform a multidimensional approach to the interpretation of cardiovascular drug-target MR studies.

## Methods

### Study design and analytical framework

The study comprised four analytical stages (Figure 1A). First, previously published HbA1c-associated cis-variants at the *SLC5A2* locus were selected as candidate genetic proxies of sodium–glucose cotransporter 2 (SGLT2) inhibition [13,14]. Second, associations with hypertension, systolic blood pressure (SBP), and diastolic blood pressure (DBP) were estimated in UK Biobank using linkage disequilibrium (LD)–aware MR. Third, hypertension associations were evaluated in an independent outcome population from FinnGen, and type 2 diabetes was examined as a glycemic pharmacological benchmark. Fourth, potential sources of pharmacological discordance were investigated through regional colocalization, expression-anchored MR, tissue-specific expression analyses, neighboring-gene regulatory characterization, and assessment of glycemic and erythrocytic associations.

**Figure 1.**
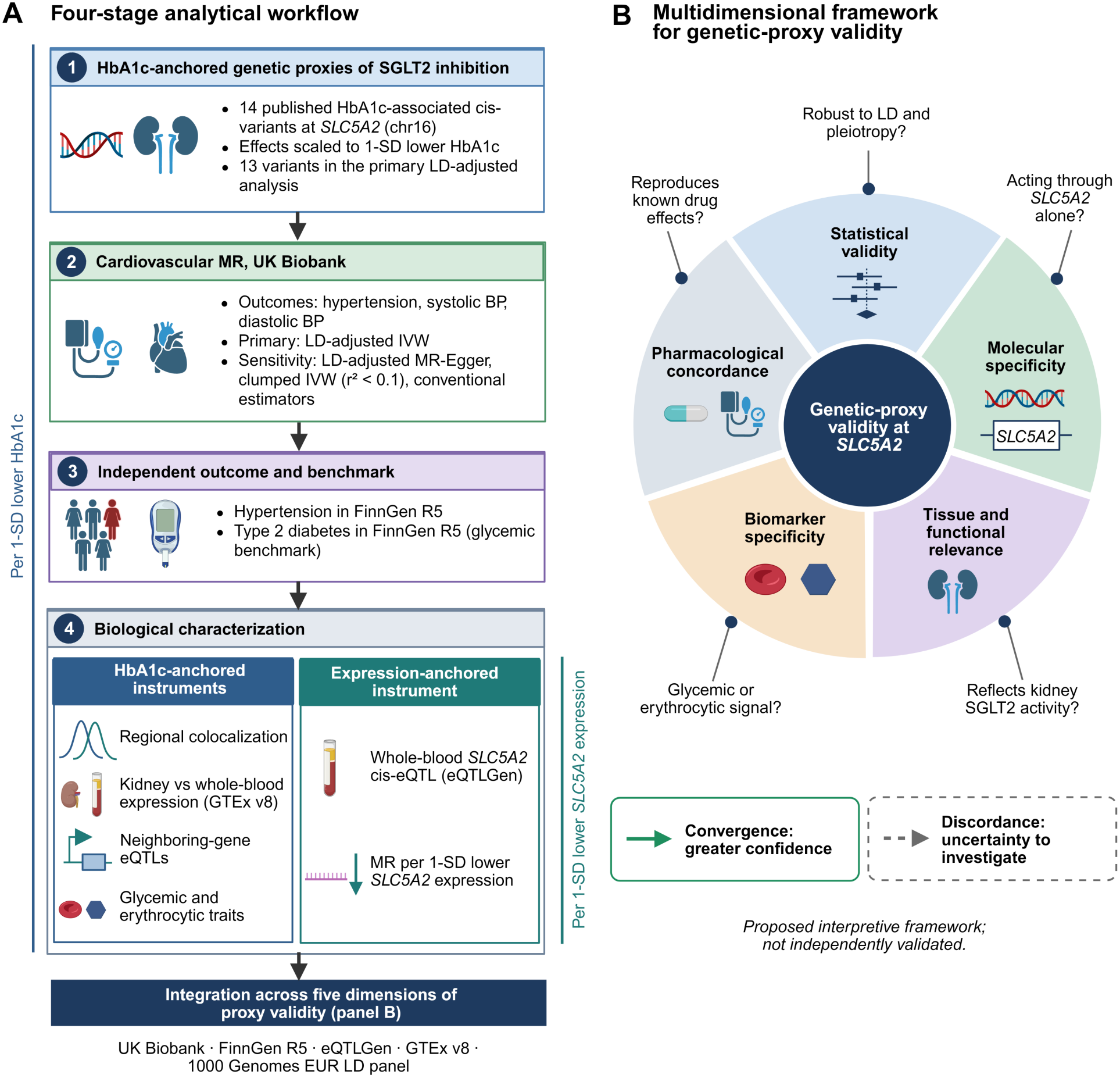
Study design and multidimensional framework for evaluating genetic drug-target proxy validity at the *SLC5A2* locus. (A) Four-stage analytical workflow. HbA1c-associated cis-variants at the *SLC5A2* locus were selected as candidate genetic proxies of SGLT2 inhibition and evaluated against established glycemic and cardiovascular pharmacological benchmarks. Cardiovascular associations were estimated using linkage disequilibrium (LD)–adjusted Mendelian randomization (MR), complemented by sensitivity analyses and independent outcome assessment in FinnGen. Biological characterization incorporated regional colocalization, expression-anchored MR, tissue-specific expression, neighboring-gene regulation, and glycemic and erythrocytic trait associations. Of the 14 selected cis-variants, 13 were included in the primary LD-adjusted analysis because rs6565234 was unavailable in the LD reference panel. (B) Proposed multidimensional framework integrating five complementary dimensions of genetic-proxy validity: statistical validity, molecular specificity, tissue and functional relevance, biomarker specificity, and pharmacological concordance. Convergence across these dimensions may strengthen confidence in target-specific biological interpretation, whereas discordance identifies uncertainty requiring further investigation. Pharmacological discordance alone does not establish instrument invalidity. The framework represents a proposed interpretive approach rather than an independently validated assessment system. Created with BioRender.com. BP indicates blood pressure; DBP, diastolic blood pressure; eQTL, expression quantitative trait locus; GTEx, Genotype-Tissue Expression project; HbA1c, glycated hemoglobin; IVW, inverse-variance weighted; LD, linkage disequilibrium; MR, Mendelian randomization; SBP, systolic blood pressure; and SGLT2, sodium–glucose cotransporter 2.

The findings were subsequently interpreted within a proposed multidimensional framework comprising statistical instrument validity, molecular target specificity, tissue and functional relevance, biomarker specificity, and pharmacological concordance (Figure 1B). This framework was developed through integration of the study findings and was not prospectively specified or independently validated.

MR interpretation was based on three instrumental variable assumptions: (1) genetic variants are associated with the exposure; (2) genetic variants are independent of confounders of the exposure–outcome relationship; and (3) genetic variants influence the outcome exclusively through the exposure [26]. For drug-target interpretation, an additional biological consideration was whether the genetically proxied exposure adequately represented modulation of the intended therapeutic target.

The study was reported according to the Strengthening the Reporting of Observational Studies in Epidemiology using Mendelian Randomization (STROBE-MR) guidelines [27]. The study protocol was not preregistered, and no a priori power calculation was performed.

### Selection and characterization of HbA1c-anchored genetic instruments

Fourteen previously published *SLC5A2* cis-variants were obtained from Guo et al. [14], who selected genetic instruments for SGLT2 inhibition following the approach described by Xu et al. [13]: variants within ±250 kb of *SLC5A2* associated with gene expression in GTEx or eQTLGen (P < 0.001) and with HbA1c in UK Biobank (P < 1 × 10⁻⁴), with reported expression–HbA1c colocalization (posterior probability > 0.70), LD clumping at r² < 0.8, and individual variant F-statistics > 10 [14]. The variants were located on chromosome 16 between 31.38 and 31.62 Mb (GRCh37) and were treated as candidate genetic proxies rather than established instruments specific to SGLT2 inhibition.

Variant–HbA1c associations were obtained from the UK Biobank Neale laboratory GWAS of inverse-rank-normalized HbA1c (n = 344,182; OpenGWAS identifier ukb-d-30750_irnt). Exposure coefficients were multiplied by −1 to express MR estimates per 1-SD genetically lower HbA1c on the transformed phenotype scale. For variant-level biological characterization, associations were separately aligned to the HbA1c-lowering allele.

Marginal instrument strength was summarized using variant-level F-statistics and variance explained (Additional file 1: Supplementary Methods). Pairwise LD correlations were estimated using PLINK v1.9 and the 1000 Genomes Phase 3 European reference panel (n = 503) [28,29]. Because the original instrument-selection procedure permitted substantial residual LD, the variants were not assumed to be statistically independent, and F-statistics were interpreted as measures of marginal, rather than collective, instrument strength.

### GWAS and molecular data sources

Publicly available GWAS and molecular quantitative trait locus summary statistics were obtained from UK Biobank, FinnGen, eQTLGen, and GTEx (Additional file 1: Table S2). The principal cardiovascular and glycemic outcome GWASs were based on participants of European ancestry, and analyses used sex-combined summary statistics.

### Primary cardiovascular outcomes

The primary cardiovascular outcomes were hypertension, SBP, and DBP in UK Biobank [30]. Hypertension summary statistics were obtained from Dönertaş et al. [31] (129,909 cases and 354,689 controls; GWAS Catalog identifier GCST90038604). The source GWAS adjusted for age, body mass index, assessment center, ethnicity, genotyping batch, and 20 genetic principal components.

Because the hypertension GWAS used a linear mixed model for a binary phenotype, coefficients and standard errors were approximately transformed to the log-odds scale by dividing by s(1 − s), where s represents the sample case fraction (0.268) [32]. SBP and DBP summary statistics (436,419 and 436,424 participants, respectively) were obtained from the MRC Integrative Epidemiology Unit (MRC-IEU) UK Biobank GWAS pipeline; both were derived from automated BP measurements, expressed in standardized units, and not corrected for antihypertensive medication use (Additional file 1: Supplementary Methods).

### Independent outcome assessment

Hypertension summary statistics from FinnGen release 5 (I9_HYPTENS; 55,917 cases and 162,837 controls) were used to assess the hypertension association in an outcome population independent of UK Biobank [33]. No suitable independent European-ancestry SBP or DBP dataset without participant overlap was identified among the OpenGWAS resources examined (Additional file 1: Table S18); independent outcome assessment was therefore restricted to hypertension.

### Glycemic pharmacological benchmarks

Type 2 diabetes summary statistics were obtained from FinnGen release 5 (E4_DM2; 32,469 cases and 183,185 controls) [33], and random glucose summary statistics from the UK Biobank Neale laboratory GWAS resource. These phenotypes were used to characterize the glycemic association profile of the HbA1c-anchored instruments against the established glucose-lowering pharmacology of SGLT2 inhibitors. Concordance was considered supportive of a glycemic component but not sufficient evidence of SGLT2-specific target modulation.

### Erythrocytic phenotypes

Seven erythrocytic traits were obtained from inverse-rank-normalized UK Biobank GWAS summary statistics: hemoglobin, red blood cell count, hematocrit, mean corpuscular volume, mean corpuscular hemoglobin, red cell distribution width, and reticulocyte count (Data-Field identifiers in Additional file 1: Supplementary Methods). These traits were selected to investigate whether the instruments also captured erythrocytic processes that could influence HbA1c independently of glucose metabolism [20].

### Gene-expression data

Whole-blood cis-expression quantitative trait locus (cis-eQTL) summary statistics for *SLC5A2* and neighboring genes were obtained from the eQTLGen consortium, comprising up to 31,684 participants [34]. Tissue-specific eQTL associations were obtained from GTEx version 8 for kidney cortex (n = 73 donors) and whole blood (n = 670 donors) [35]. Expression data for *PDZK1IP1* and *SLC9A3*, encoding proteins functionally related to SGLT2 activity, were also obtained from eQTLGen for exploratory supporting analyses.

### Sample overlap and data access

Substantial participant overlap was expected between the HbA1c exposure GWAS and the UK Biobank cardiovascular and mechanistic outcomes, whereas FinnGen outcome data and eQTLGen expression data were treated as nonoverlapping with the exposure sample. The potential for weak-instrument bias arising from sample overlap was considered when interpreting MR estimates [23]. Summary statistics were accessed through the IEU OpenGWAS database (API version 4.0.0) [36,37] and the corresponding molecular data resources in September 2026.

### Allele harmonization and effect scaling

Genetic associations were harmonized using the TwoSampleMR package (action = 2) [37]; all 14 instruments were available for the principal cardiovascular and glycemic outcomes, so proxy substitution was not required (Additional file 1: Supplementary Methods). Estimates were expressed per 1-SD genetically lower HbA1c on the inverse-rank-normalized phenotype scale, as odds ratios (ORs) with 95% confidence intervals (CIs) for binary outcomes and in standardized units for SBP and DBP. Approximate conversions to mmHg used UK Biobank reference standard deviations of 19.5 mmHg for SBP and 10.6 mmHg for DBP and were used for descriptive interpretation only, not to establish quantitative equivalence with drug-induced changes in HbA1c or BP.

### Primary LD-aware Mendelian randomization analysis

Inverse-variance weighted (IVW) MR for correlated genetic instruments was the primary estimator [22,38], incorporating the pairwise LD correlation matrix in the MendelianRandomization package (correl = TRUE) to account for covariance between variant–outcome estimates. Near-duplicate variants with absolute pairwise correlations > 0.95 were eligible for exclusion. One variant, rs6565234, was unavailable in the 1000 Genomes LD reference panel, so the primary analysis included 13 of the 14 instruments. MR-Egger regression accommodating correlated instruments was performed using the same instrument set [38,39] to assess sensitivity to directional pleiotropy. Attribution of the resulting estimates specifically to SGLT2 inhibition was considered conditional on the supporting molecular and biological evidence.

### Statistical sensitivity analyses and instrument diagnostics

Sensitivity analyses examined the influence of LD, individual variants, and alternative estimators. First, instruments were clumped at r² < 0.1, < 0.01, and < 0.001, prioritizing variants with the strongest HbA1c associations, and IVW estimates were compared with the primary estimates. Second, conventional IVW, MR-Egger, weighted median, and mode-based estimators were applied to the 14-variant instrument set [37,40,41] for comparison with previously published SGLT2 drug-target MR studies. Third, Cochran’s Q, MR-Egger intercept tests, single-variant Wald ratios, leave-one-out analyses [42], the I²GX statistic [43], and Steiger directionality tests [44] were examined. Because these conventional methods assume independent instruments, they were considered exploratory rather than independent confirmation of the LD-aware findings, and MR-PRESSO was not applied for the same reason. Conventional IVW, MR-Egger, and weighted median estimates were additionally cross-checked against independently coded estimators (Additional file 1: Table S16).

### Independent hypertension assessment and meta-analysis

The primary LD-aware analysis of hypertension was repeated using FinnGen release 5 and compared with the UK Biobank estimate with respect to direction, magnitude, and precision. After transformation of the UK Biobank coefficients to the approximate log-odds scale, the two estimates were combined using fixed-effect inverse-variance meta-analysis, with heterogeneity assessed using Cochran’s Q and I². Because both analyses reused the same SNP–exposure associations and hypertension definitions differed between datasets, pooled estimates were interpreted as supportive summaries rather than independent confirmation.

### Regional colocalization and molecular target specificity

Bayesian colocalization was performed within ±100 kb and ±500 kb of *SLC5A2* for whole-blood *SLC5A2* expression and HbA1c, for HbA1c and the cardiovascular outcomes (hypertension in UK Biobank and FinnGen, SBP, and DBP), and for whole-blood *SLC5A2* expression and the same cardiovascular outcomes. Colocalization with type 2 diabetes or other glycemic outcomes was not performed.

Single-causal-variant colocalization used coloc.abf [21] with prior probabilities p₁ = p₂ = 1 × 10⁻⁴ and p₁₂ = 1 × 10⁻⁵; p₁₂ was varied between 1 × 10⁻⁶ and 1 × 10⁻⁴ in sensitivity analyses. The variant rs8050500 was excluded as a probable genotyping or imputation artifact; variant filtering and input data are described in Additional file 1: Supplementary Methods. Posterior probabilities were evaluated for no association (H0), association with only the first (H1) or second trait (H2), distinct causal variants (H3), and a shared causal variant (H4).

A PP.H4 ≥ 0.80 was considered evidence supporting a shared causal variant and values between 0.50 and 0.80 moderate evidence, whereas a PP.H3 ≥ 0.80 was considered evidence supporting distinct causal variants. Multi-signal colocalization was performed using coloc.susie [45,46] with LD from the 1000 Genomes European reference panel (Additional file 1: Table S13). To keep the LD matrix computationally tractable, the panel for each window comprised the 300 variants with the smallest P value for any trait among variants present in all regional datasets; variants with minor allele frequency ≤ 0.01 or alleles discordant with the reference panel were then excluded before fine-mapping. Colocalization was interpreted as evidence of shared regional genetic architecture rather than proof of mediation through a particular gene.

### Expression-anchored genetic instruments and pharmacological concordance

Whole-blood *SLC5A2* cis-eQTLs from eQTLGen [34] were used to construct an alternative, molecularly anchored instrument. Variants were selected at P < 5 × 10⁻⁸, with P < 1 × 10⁻⁵ examined in sensitivity analyses, and clumped at r² < 0.1; both thresholds identified the same independent lead variant, rs6565236, so expression-anchored estimates were derived from a single instrument. Associations were estimated using the Wald ratio and the summary-data-based MR (SMR) test [47], oriented to lower genetically predicted whole-blood *SLC5A2* expression, for hypertension, SBP, DBP, and HbA1c in UK Biobank and hypertension and type 2 diabetes in FinnGen. Lower whole-blood expression was considered an alternative molecular perturbation rather than biologically equivalent to pharmacological inhibition of renal SGLT2.

### Tissue-specific expression and biological relevance

Associations of the 14 instruments with *SLC5A2* expression in GTEx version 8 kidney cortex and whole blood [35] were retrieved through the GTEx Portal API, aligned to the HbA1c-lowering allele, and compared across tissues. Concordance between genetically lower HbA1c and lower renal *SLC5A2* expression was considered supportive of biological relevance but not sufficient to establish target mediation; these analyses were tissue-specific eQTL look-ups rather than kidney expression–anchored MR or kidney-specific colocalization.

### Neighboring-gene regulatory architecture

Protein-coding genes within ±500 kb of *SLC5A2* were identified using the Ensembl GRCh37 REST API [48]. Associations of the 14 HbA1c-anchored instruments and the *SLC5A2* expression lead variant rs6565236 with whole-blood expression of these genes were obtained from eQTLGen [34] and aligned to the HbA1c-lowering or *SLC5A2* expression-lowering allele, respectively. Genes with at least one association at P < 1 × 10⁻⁵ were tested for colocalization with HbA1c, SBP, DBP, hypertension, and whole-blood *SLC5A2* expression within ±100 kb of *SLC5A2*, using the priors and thresholds described above. These analyses were exploratory and intended to characterize shared regulatory architecture rather than establish causal effects of neighboring genes.

### Glycemic and erythrocytic characterization of biomarker specificity

Because HbA1c reflects both circulating glucose exposure and erythrocyte physiology [20], associations with random glucose and seven erythrocytic phenotypes were estimated using LD-adjusted IVW, with conventional estimators provided for comparison. Variant-level association z-scores aligned to the HbA1c-lowering allele were compared across glycemic, erythrocytic, cardiovascular, and molecular phenotypes. Because SGLT2 inhibition itself can influence erythropoiesis and red blood cell physiology, erythrocytic associations were not automatically classified as horizontal pleiotropy.

### Exploratory analysis of functionally related genes

As exploratory supporting analyses, expression-anchored MR was performed for *PDZK1IP1*, encoding the accessory protein MAP17, and *SLC9A3*, encoding the sodium–hydrogen exchanger NHE3 [49,50], using eQTLGen whole-blood cis-eQTLs (P < 5 × 10⁻⁸; r² < 0.1) and the outcomes used for the *SLC5A2* expression-anchored analysis [47]. The SGLT2 protein association network was retrieved from STRING version 12 [51]. Settings are described in Additional file 1: Supplementary Methods, and results are shown in Additional file 1: Tables S27 and S28.

### Statistical inference and integrated proxy assessment

All statistical tests were two-sided. A Bonferroni-corrected significance threshold of P < 0.017 (0.05/3) was applied to the primary LD-adjusted IVW estimates for hypertension, SBP, and DBP in UK Biobank. Other analyses used a nominal threshold of P < 0.05 and were interpreted with consideration of effect direction, magnitude, confidence intervals, and consistency across analytical approaches. The partner-gene analyses used a Bonferroni threshold of approximately P < 0.004 (0.05/12). Neighboring-gene and erythrocytic analyses were considered hypothesis-generating.

Findings were then integrated qualitatively across the five dimensions of the proposed framework: statistical instrument validity, molecular target specificity, tissue and functional relevance, biomarker specificity, and pharmacological concordance. No numerical scoring system or formal decision threshold was applied. Concordance across dimensions was interpreted as supportive evidence for target-specific interpretation, whereas discordance was considered to indicate uncertainty requiring further investigation.

### Software and reproducibility

Analyses were performed using R version 4.5.1 with TwoSampleMR version 0.7.11 and MendelianRandomization version 0.10.0 [37,38], coloc version 5.2.3 and susieR version 0.14.2 [21,45,46], ieugwasr version 1.2.0 [36], and PLINK version 1.9 through plinkbinr [29]. The complete software list is provided in Additional file 1: Supplementary Methods. The random seed was set to 2026.

## Results

### Characteristics and statistical properties of candidate genetic proxies

All 14 previously reported HbA1c-associated *SLC5A2* cis-variants were available in the GWAS summary statistics for the principal cardiovascular and glycemic outcomes (Additional file 1: Table S4). Individual variant F-statistics ranged from 15.9 to 49.8 (mean, 28.2), indicating adequate marginal instrument strength according to conventional thresholds (Additional file 1: Table S1). However, substantial residual linkage disequilibrium (LD) was present among the variants, with pairwise r² values reaching 0.77 (Additional file 1: Table S17). Clumping at r² < 0.1 retained three variants, whereas more stringent thresholds of r² < 0.01 and r² < 0.001 retained a single variant. One variant, rs6565234, was unavailable in the LD reference panel, resulting in 13 variants being included in the primary LD-adjusted inverse-variance weighted (IVW) analysis. Unless otherwise specified, estimates for HbA1c-anchored instruments are expressed per 1-SD genetically lower HbA1c on the inverse-rank-normalized phenotype scale.

### Cardiovascular associations of HbA1c-anchored genetic instruments

In the primary LD-adjusted analysis, genetically lower HbA1c at the *SLC5A2* locus was associated with higher systolic blood pressure (SBP) and diastolic blood pressure (DBP) (Figure 2; Additional file 1: Table S5).

**Figure 2.**
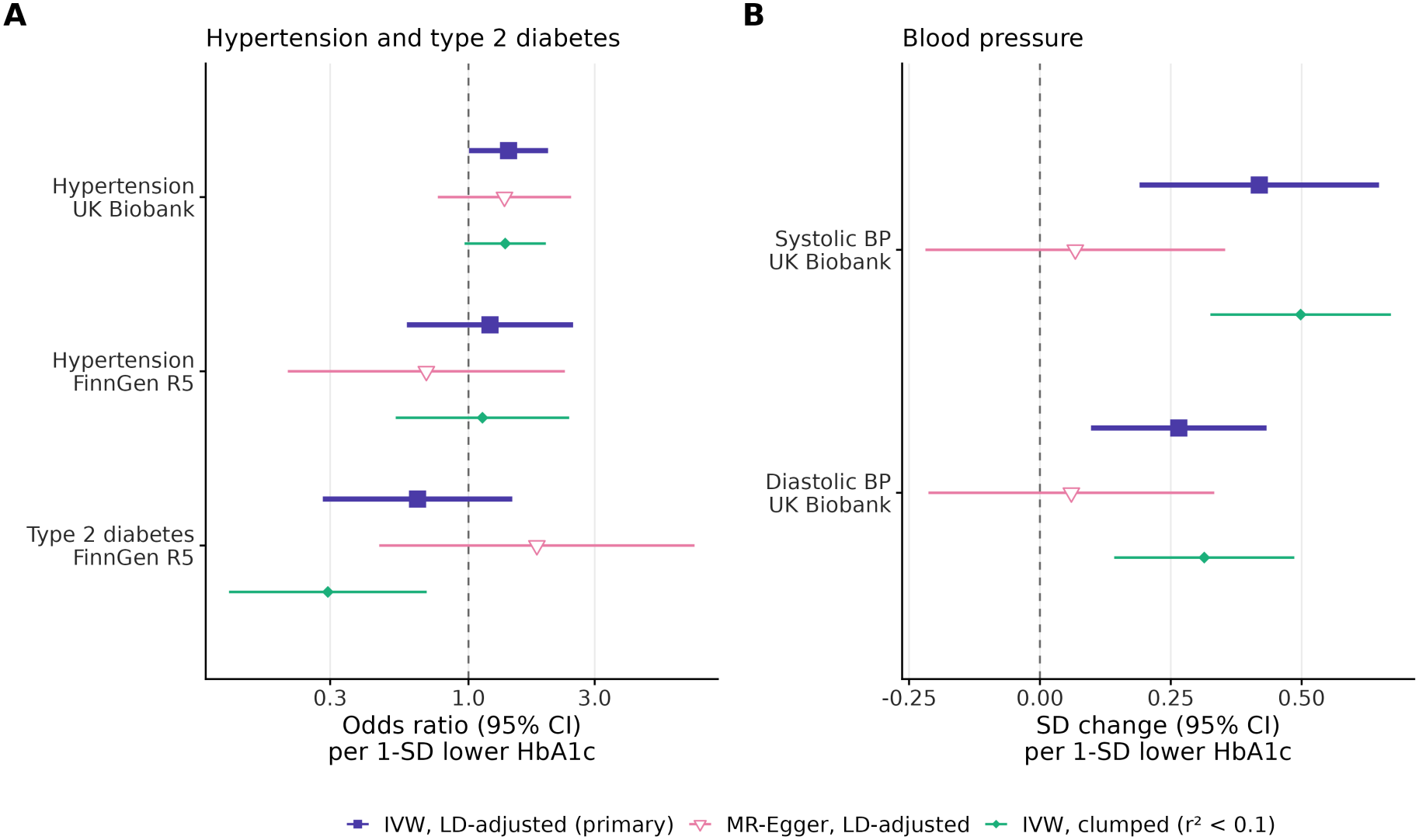
Mendelian randomization estimates for hypertension, type 2 diabetes and blood pressure from three principal estimators. Estimates are per 1-SD genetically lower HbA1c using *SLC5A2* cis-variants. (A) Odds ratios (log scale) for hypertension (UK Biobank and FinnGen R5) and type 2 diabetes (FinnGen R5; glycemic benchmark). (B) SD change in SBP and DBP (UK Biobank). The primary analysis was IVW for correlated instruments with LD adjustment (13 variants; larger marker). LD-adjusted MR-Egger (13 variants) and IVW with instruments clumped at r² < 0.1 (3 variants) are shown as sensitivity analyses. Lines show 95% CIs; the dashed line marks the null. 1 SD ≈ 19.5 mmHg for SBP and 10.6 mmHg for DBP. Conventional IVW, MR-Egger, weighted median and weighted mode estimates (14 variants) are shown in Additional file 1: Figure S5. Data are in Additional file 1: Table S5. BP indicates blood pressure; DBP, diastolic BP; IVW, inverse-variance weighted; LD, linkage disequilibrium; MR, Mendelian randomization; and SBP, systolic BP.

Per 1-SD genetically lower HbA1c, SBP was higher by 0.419 SD (95% CI, 0.190–0.648; P = 3.3 × 10⁻⁴; approximately 8.17 mmHg) and DBP by 0.265 SD (95% CI, 0.098–0.433; P = 1.9 × 10⁻³; approximately 2.81 mmHg); both associations remained statistically significant after Bonferroni correction. The odds of hypertension were also higher in UK Biobank (odds ratio [OR], 1.42; 95% CI, 1.00–2.00; P = 0.047), although this association did not meet the corrected threshold. Instruments clumped at r² < 0.1 gave directionally consistent associations with SBP (0.498 SD; 95% CI, 0.326–0.671; P = 1.5 × 10⁻⁸) and DBP (0.314 SD; 95% CI, 0.142–0.486; P = 3.5 × 10⁻⁴) and an imprecise hypertension estimate (OR, 1.38; 95% CI, 0.97–1.96; P = 0.077). Conventional IVW analyses that did not account for residual LD produced directionally similar but larger estimates (Additional file 1: Table S5). The direction of the observed BP associations contrasted with the established BP-lowering effects of pharmacological SGLT2 inhibition.

### Sensitivity of cardiovascular associations to instrument selection and statistical assumptions

The LD-adjusted MR-Egger estimates were substantially attenuated for SBP (0.068 SD; 95% CI, −0.219 to 0.354; P = 0.644) and DBP (0.060 SD; 95% CI, −0.213 to 0.333; P = 0.666) and imprecise for hypertension (OR, 1.37; 95% CI, 0.77–2.44; P = 0.290). In conventional analyses of the 14-variant instrument set, Cochran’s Q tests showed no statistically significant heterogeneity for hypertension (P = 0.99) or DBP (P = 0.20), with weaker evidence of heterogeneity for SBP (P = 0.07; Additional file 1: Table S6). Conventional MR-Egger intercept tests indicated potential directional pleiotropy for SBP (P = 0.001) and DBP (P = 0.007), but not for hypertension (Additional file 1: Table S7), and the I²GX statistic of 0.48 indicated susceptibility to regression dilution. Single-variant analyses identified rs6565234 as the only variant with a negative SBP estimate when oriented to lower HbA1c (Additional file 1: Figures S1–S3, Table S10). Leave-one-out analyses showed limited variation in the IVW estimates (Additional file 1: Figure S4, Table S9), Steiger tests supported the assumed exposure–outcome direction (Additional file 1: Table S8), and conventional estimates were reproduced using independently coded estimators (Additional file 1: Figure S5, Table S16). The attenuation under LD-adjusted MR-Egger indicated sensitivity of the principal BP findings to alternative assumptions concerning directional pleiotropy.

### Independent assessment of hypertension associations

In FinnGen, the primary LD-adjusted hypertension estimate was directionally consistent with that in UK Biobank but substantially less precise (OR, 1.21; 95% CI, 0.58–2.49; P = 0.612). Fixed-effect meta-analysis yielded a pooled OR of 1.38 (95% CI, 1.01–1.88; P = 0.044), with no statistically significant heterogeneity (Cochran’s Q P = 0.69; I² = 0%). Conventional IVW analysis produced a FinnGen estimate of OR 1.40 (95% CI, 0.93–2.09) and a pooled estimate of OR 1.40 (95% CI, 1.18–1.65; P = 8.7 × 10⁻⁵; Additional file 1: Table S5). Independent statistical replication of the hypertension association was therefore not established, and the continuous BP outcomes could not be assessed independently because no suitable nonoverlapping European-ancestry GWAS was identified (Additional file 1: Table S18).

### Regional genetic architecture and molecular target specificity

#### Colocalization of HbA1c and *SLC5A2* expression

Regional colocalization provided strong evidence that the HbA1c and whole-blood *SLC5A2* expression associations were attributable to distinct genetic signals (Figure 3B–C; Additional file 1: Tables S11–S12). The posterior probability supporting distinct causal variants (PP.H3) was 0.992 within the ±100-kb window and 0.997 within the ±500-kb window, with corresponding PP.H4 values of 0.007 and 0.002, and this evidence persisted under alternative prior specifications. The HbA1c signal was centered near rs9930811 and rs8050328 at approximately 31.40 Mb, whereas the whole-blood *SLC5A2* expression signal was centered near rs6565236 at approximately 31.52 Mb, approximately 120 kb away (Figure 3A). Multi-signal colocalization using coloc.susie also provided limited evidence of a shared signal, with maximum PP.H4 values of 0.175 and 0.278 and corresponding PP.H3 values of 0.825 and 0.720 within the two windows (Additional file 1: Table S13).

**Figure 3.**
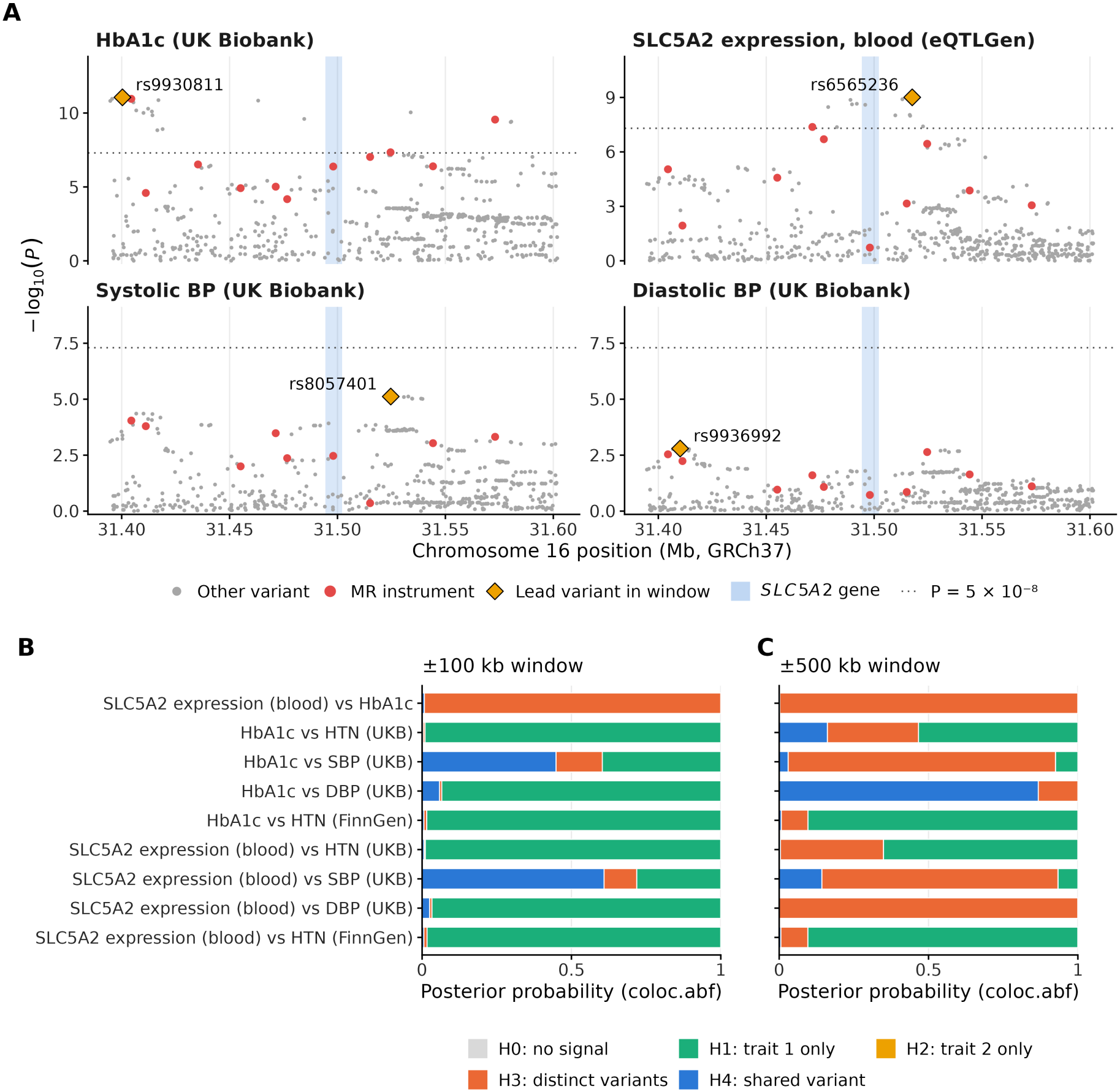
Regional association and colocalization analyses reveal distinct genetic signals at the *SLC5A2* locus. (A) Regional association (−log10 P) within ±100 kb of *SLC5A2* on chromosome 16 (GRCh37) for HbA1c (UK Biobank), whole-blood *SLC5A2* expression (eQTLGen), SBP and DBP (UK Biobank). Red points are the MR instruments, the labeled diamond is the lead variant in the window, the shaded band marks the *SLC5A2* gene and the dotted line marks P = 5 × 10⁻⁸. rs8050500 was excluded as a probable genotyping artifact. (B and C) coloc.abf posterior probabilities for each trait pair within ±100 kb (B) and ±500 kb (C) of *SLC5A2*. Bars show H0 (no signal), H1 (first trait only), H2 (second trait only), H3 (distinct causal variants) and H4 (a shared causal variant). Data are in Additional file 1: Table S11; prior-sensitivity and multiple-causal-variant (coloc.susie) analyses are in Additional file 1: Tables S12 and S13. DBP indicates diastolic blood pressure; eQTL, expression quantitative trait locus; HTN, hypertension; MR, Mendelian randomization; SBP, systolic blood pressure; and UKB, UK Biobank.

#### Colocalization with cardiovascular phenotypes

Within ±100 kb of *SLC5A2*, there was limited evidence of a regional hypertension association in either UK Biobank or FinnGen. For SBP, moderate evidence of colocalization was observed with whole-blood *SLC5A2* expression (PP.H4 = 0.609) and weaker evidence with HbA1c (PP.H4 = 0.448); neither reached the threshold for strong evidence. In the ±500-kb window, these probabilities decreased to 0.143 and 0.030, respectively (HbA1c–SBP PP.H3 = 0.895), whereas the HbA1c–DBP comparison changed from limited (PP.H4 = 0.058) to strong evidence of colocalization (PP.H4 = 0.867). The highest-posterior variant in this wider-window analysis was rs8062719, and none of the selected instruments was included in the 95% credible set. Colocalization of whole-blood *SLC5A2* expression with DBP remained limited (PP.H4 < 0.001). Multi-signal analyses did not identify credible sets for the continuous BP phenotypes using the available 300-variant LD panels (Additional file 1: Table S13), so the wider-window HbA1c–DBP result could not be resolved further.

### Pharmacological concordance of expression-anchored instruments

Selection of whole-blood *SLC5A2* cis-eQTLs identified a single independent lead variant, rs6565236 (P = 9.9 × 10⁻¹⁰; Additional file 1: Table S19), at both instrument-selection thresholds. The expression-anchored association profile differed from that of the HbA1c-anchored instruments (Figure 4; Additional file 1: Table S20). Per 1-SD genetically lower whole-blood *SLC5A2* expression, SBP was lower by 0.105 SD (95% CI, −0.168 to −0.041; P = 0.0012; approximately 2.04 mmHg) and DBP by 0.064 SD (95% CI, −0.121 to −0.006; nominal P = 0.030; approximately 0.68 mmHg). The hypertension estimates were also inverse, although neither was statistically significant (UK Biobank: OR, 0.92; 95% CI, 0.82–1.03; P = 0.139; FinnGen: OR, 0.93; 95% CI, 0.73–1.19; P = 0.572). In contrast, genetically lower whole-blood *SLC5A2* expression was associated with higher HbA1c (0.129 SD; 95% CI, 0.056–0.202; P = 5.0 × 10⁻⁴) and higher estimated odds of type 2 diabetes (OR, 1.41; 95% CI, 1.05–1.90; nominal P = 0.023). The expression-anchored instrument therefore exhibited BP associations directionally consistent with pharmacological SGLT2 inhibition but glycemic associations in the opposite direction, the reverse of the pattern observed for the HbA1c-anchored instruments.

**Figure 4.**
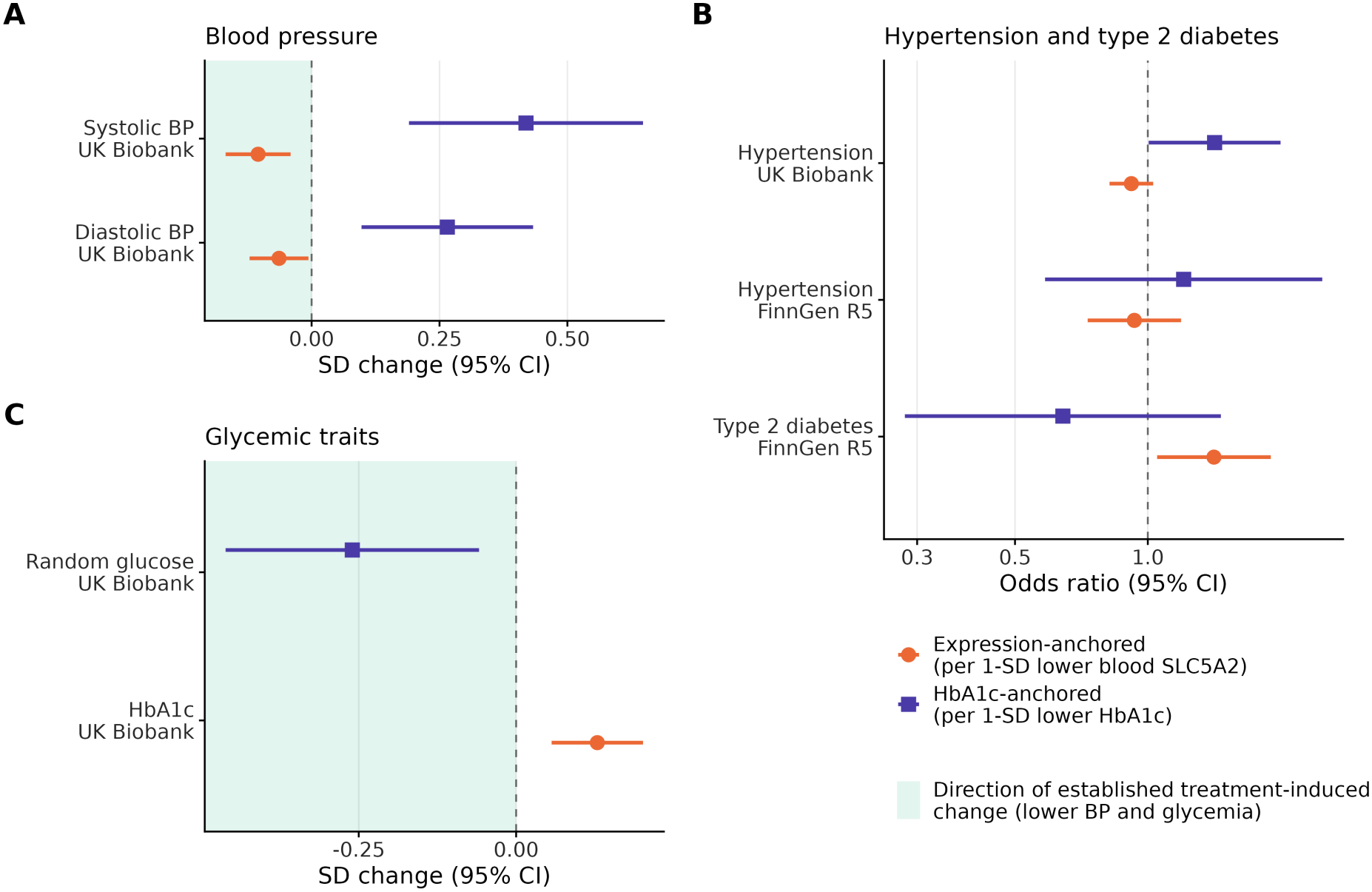
Discordant cardiovascular and glycemic association profiles of biomarker-anchored and expression-anchored genetic proxies. Squares show HbA1c-anchored estimates per 1-SD genetically lower HbA1c (LD-adjusted IVW, 13 variants). Circles show expression-anchored estimates per 1-SD genetically lower whole-blood *SLC5A2* expression (lead cis-eQTL rs6565236; Wald ratio, SMR test). (A) SD change in SBP and DBP (UK Biobank). (B) Odds ratios (log scale) for hypertension (UK Biobank and FinnGen R5) and type 2 diabetes (FinnGen R5). (C) SD change in glycemic traits. Random glucose is available for the HbA1c-anchored instruments only, and HbA1c for the expression-anchored instrument only, because the HbA1c-anchored instruments are defined by their HbA1c association. Shaded areas in A and C mark the direction of established treatment-induced change with SGLT2 inhibitors (lower BP and lower glycemia); hypertension and type 2 diabetes (B) are disease outcomes rather than established treatment effects and are not shaded. Lines show 95% CIs; the dashed line marks the null. Data are in Additional file 1: Tables S5, S20 and S25. BP indicates blood pressure; DBP, diastolic BP; eQTL, expression quantitative trait locus; IVW, inverse-variance weighted; LD, linkage disequilibrium; SBP, systolic BP; SGLT2, sodium–glucose cotransporter 2; and SMR, summary-data-based Mendelian randomization.

### Glycemic and erythrocytic association profiles of HbA1c-anchored instruments

#### Glycemic associations

The primary LD-adjusted IVW estimate for type 2 diabetes in FinnGen was directionally consistent with glucose-lowering pharmacology but was imprecise (OR, 0.64; 95% CI, 0.28–1.46; P = 0.292; Figure 2A), whereas instruments clumped at r² < 0.1 produced a lower estimated odds of type 2 diabetes (OR, 0.29; 95% CI, 0.12–0.70; P = 0.005) and conventional estimators also yielded inverse associations (Additional file 1: Table S5). Genetically lower HbA1c was associated with lower random glucose in the primary analysis (−0.260 SD; 95% CI, −0.461 to −0.059; P = 0.011; Figure 5A; Additional file 1: Table S25), with a conventional IVW estimate of −0.33 SD (95% CI, −0.43 to −0.22; P = 2.3 × 10⁻⁹). These findings provided evidence of a glycemic component among the HbA1c-anchored instruments.

**Figure 5.**
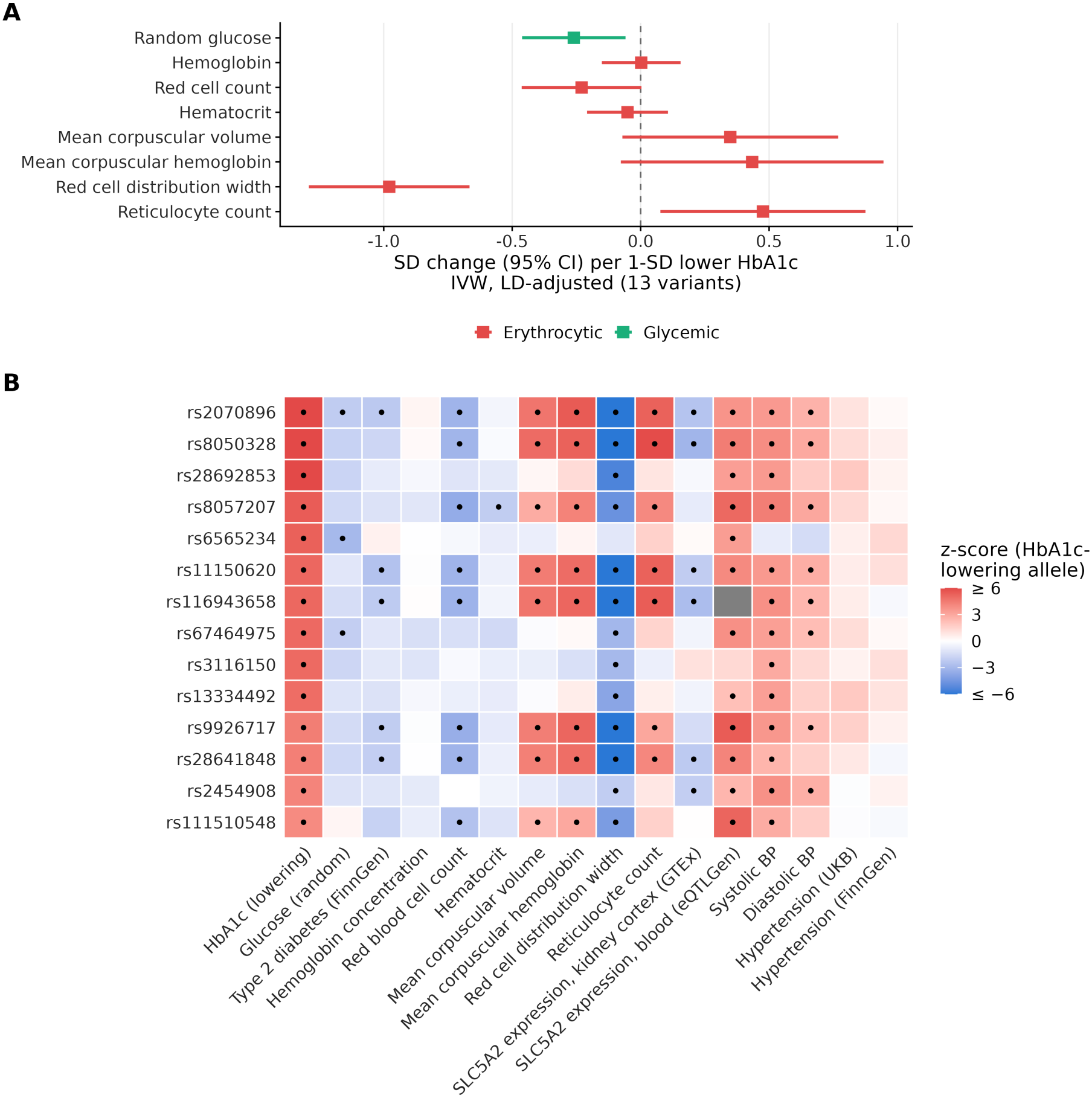
Glycemic and erythrocytic association profiles reveal biological heterogeneity of HbA1c-anchored genetic proxies. (A) SD change in random glucose and seven red-cell traits per 1-SD genetically lower HbA1c (LD-adjusted IVW, 13 variants), with 95% CIs; the dashed line marks the null. (B) Variant-level z-scores of the 14 instruments across glycemic, erythrocytic, *SLC5A2* expression and cardiovascular traits, aligned to the HbA1c-lowering allele. Rows are ordered by the HbA1c z-score. Colors are capped at |z| = 6, dots mark |z| > 1.96 (P < 0.05) and the grey cell marks a value not available (rs116943658 in eQTLGen). Data are in Additional file 1: Tables S25 and S26. BP indicates blood pressure; eQTL, expression quantitative trait locus; GTEx, Genotype-Tissue Expression project; IVW, inverse-variance weighted; LD, linkage disequilibrium; and UKB, UK Biobank.

### Erythrocytic associations

The HbA1c-anchored instruments also exhibited substantial associations with erythrocytic phenotypes. In the LD-adjusted analysis, the strongest association was with lower red cell distribution width (−0.979 SD; 95% CI, −1.291 to −0.666; P = 8.5 × 10⁻¹⁰), and reticulocyte count was higher (0.476 SD; 95% CI, 0.077–0.875; P = 0.019). Estimates for red blood cell count (−0.230 SD; P = 0.053), mean corpuscular volume (0.349 SD; P = 0.103), and mean corpuscular hemoglobin (0.434 SD; P = 0.096) were directionally consistent with the conventional IVW estimates but were not statistically significant after accounting for LD, and there was little evidence of associations with hematocrit (P = 0.525) or hemoglobin concentration (P = 0.978) (Figure 5A; Additional file 1: Table S25).

### Variant-level biological signatures

Variant-level characterization identified differences in the distribution of glycemic and erythrocytic associations across the 14 instruments (Figure 5B; Additional file 1: Table S26). Thirteen HbA1c-lowering alleles were nominally associated with lower red cell distribution width, eight with lower red blood cell count, and seven with higher reticulocyte count, whereas three were individually associated with lower random glucose. The variant rs6565234 showed a distinct pattern: its HbA1c-lowering allele was associated with lower random glucose (z = −3.0) without detectable associations with the seven erythrocytic traits, and it was the only instrument with a negative SBP estimate (single-variant SBP estimate, −0.13 SD; 95% CI, −0.47 to 0.20; hypertension OR, 1.21; 95% CI, 0.60–2.44; Additional file 1: Table S10). Its absence from the LD reference panel precluded inclusion in the primary correlated-instrument analysis.

### Tissue-dependent regulation of SLC5A2

The *SLC5A2* expression associations of the HbA1c-anchored instruments differed between kidney cortex and whole blood (Figure 6A; Additional file 1: Figure S6, Tables S14 and S21). In GTEx kidney cortex, 11 of the 14 HbA1c-lowering alleles were associated with lower *SLC5A2* expression, six of which met the nominal significance threshold of P < 0.05. In contrast, 13 of the 14 HbA1c-lowering alleles were associated with higher *SLC5A2* expression in GTEx whole blood, as were all 13 available instruments in eQTLGen. These analyses were based on variant-level expression associations rather than formal kidney-specific colocalization or renal expression-anchored MR.

**Figure 6.**
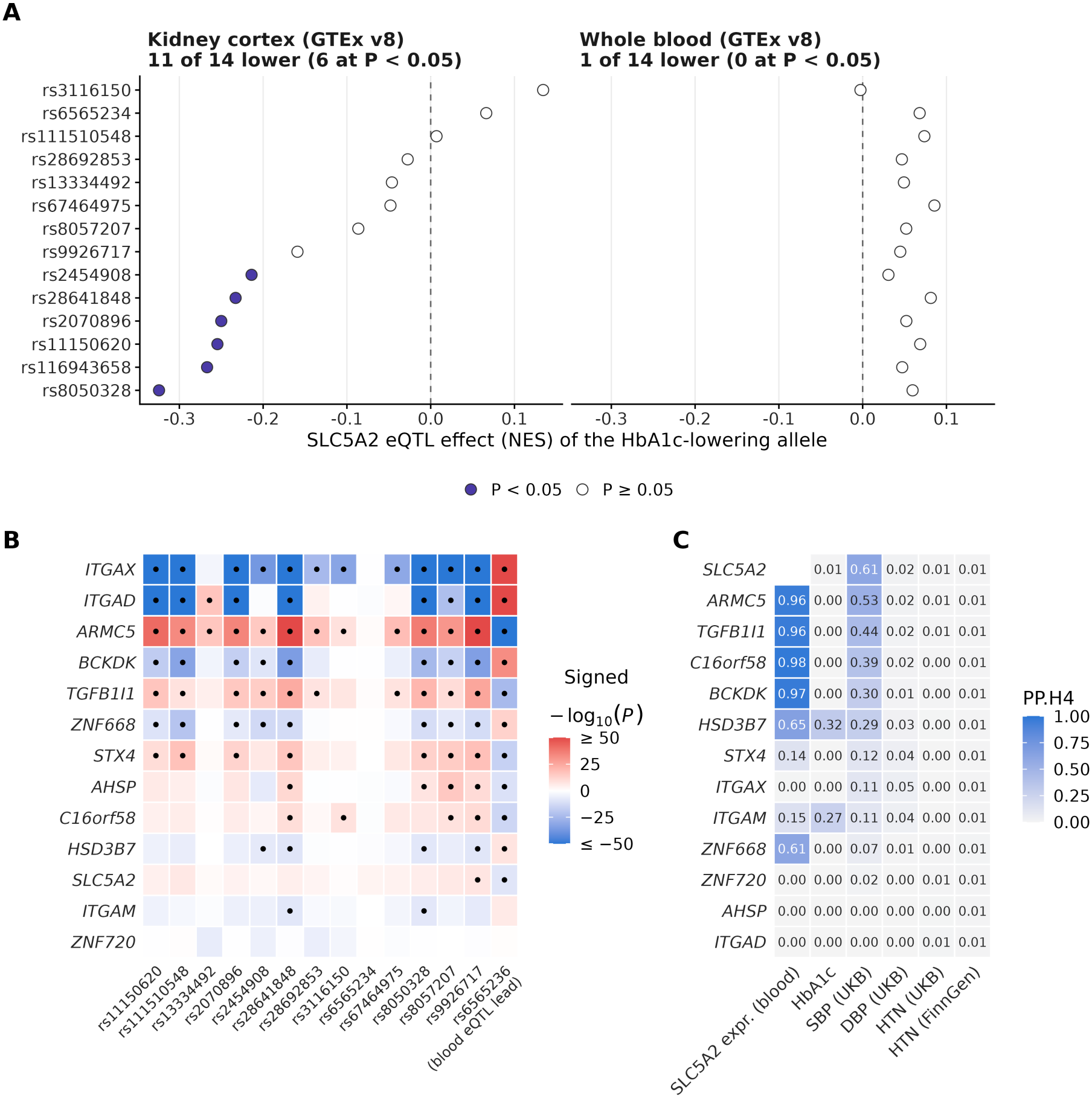
Tissue-dependent regulation and shared cis-regulatory architecture limit target-specific interpretation at the *SLC5A2* locus. (A) Normalized effect sizes (NES) on *SLC5A2* expression of the HbA1c-lowering allele of each instrument in GTEx v8 kidney cortex (n = 73) and whole blood (n = 670); filled points mark P < 0.05. The HbA1c-lowering allele was associated with lower *SLC5A2* expression for 11 of 14 instruments in kidney cortex (6 at P < 0.05) and for 1 of 14 in whole blood (none at P < 0.05). (B) Whole-blood eQTL associations (eQTLGen) with neighboring genes for the 13 HbA1c instruments available in eQTLGen, aligned to the HbA1c-lowering allele, and for the blood *SLC5A2* eQTL lead (rs6565236), aligned to the *SLC5A2* expression-lowering allele. Color shows the signed −log10 P (sign gives the direction of effect on expression; capped at 50); dots mark P < 5 × 10⁻⁸. (C) coloc.abf posterior probability of a shared causal variant (PP.H4) between the whole-blood expression of each gene and blood *SLC5A2* expression, HbA1c, SBP, DBP and hypertension; blank cells were not tested. Panels B and C show the 13 genes with colocalization results; the remaining 12 genes in the region had no testable cis-eQTL signal. Data are in Additional file 1: Tables S21, S23 and S24. DBP indicates diastolic blood pressure; eQTL, expression quantitative trait locus; GTEx, Genotype-Tissue Expression project; HTN, hypertension; NES, normalized effect size; SBP, systolic blood pressure; and UKB, UK Biobank.

### Shared regulatory architecture and neighboring-gene associations

Of the 25 protein-coding genes within ±500 kb of *SLC5A2* for which whole-blood eQTL data were available, 13, including *SLC5A2*, exhibited an expression association at P < 1 × 10⁻⁵ with at least one investigated variant (Figure 6B; Additional file 1: Tables S23–S24). The strongest association of an HbA1c-anchored instrument with *SLC5A2* expression was P = 4.2 × 10⁻⁸, whereas 11 neighboring genes showed more statistically significant associations, particularly *ITGAX* (minimum P = 2.4 × 10⁻¹⁷²), *ITGAD* (P = 8.0 × 10⁻¹⁵⁰), *ARMC5* (P = 1.7 × 10⁻⁶⁰), and *BCKDK* (P = 4.1 × 10⁻³⁶), with genome-wide significant associations for 11, eight, 12, and eight of the 14 instruments, respectively. The expression-anchored lead variant rs6565236 showed a similar pattern, with stronger associations with *ITGAX* (P = 1.5 × 10⁻¹⁴⁷), *ITGAD* (P = 8.1 × 10⁻¹⁰⁰), and *ARMC5* (P = 4.8 × 10⁻⁵⁸) expression than with *SLC5A2* expression (P = 9.9 × 10⁻¹⁰). Within ±100 kb, the whole-blood *SLC5A2* expression signal showed strong colocalization with expression signals for *C16orf58* (PP.H4 = 0.98), *BCKDK* (0.97), *TGFB1I1* (0.96), and *ARMC5* (0.96; Figure 6C). For SBP, the highest colocalization probabilities were with *SLC5A2* (PP.H4 = 0.61), *ARMC5* (0.53), and *TGFB1I1* (0.44), none reaching the threshold for strong colocalization, and no gene-expression signal colocalized strongly with HbA1c (all PP.H4 ≤ 0.32), DBP (≤0.05), or hypertension (≤0.01). The regional association and colocalization results therefore did not distinguish *SLC5A2* from several neighboring genes as the mediator of the observed SBP associations.

### Exploratory associations of functionally related genes

Exploratory expression-anchored analyses of *PDZK1IP1*, encoding MAP17, and *SLC9A3*, encoding NHE3, included 16 and 11 LD-clumped whole-blood cis-eQTL instruments, respectively (Additional file 1: Figure S7, Table S27). Lower genetically predicted *PDZK1IP1* expression was not significantly associated with SBP or DBP but was associated with slightly higher odds of hypertension in FinnGen (OR, 1.036; 95% CI, 1.013–1.060; P = 0.002) and type 2 diabetes (OR, 1.036; P = 0.002). Lower genetically predicted *SLC9A3* expression was associated with slightly higher SBP (0.011 SD; P = 1.5 × 10⁻⁷) and lower HbA1c (−0.013 SD; P = 4.2 × 10⁻⁴). In STRING, MAP17 was the highest-ranked SGLT2-associated protein (combined score, 0.925; experimental evidence score, 0.90), whereas NHE3 ranked highly without experimental or curated-database support (Additional file 1: Figures S8–S9, Table S28). These exploratory analyses did not identify a consistent BP-lowering association profile for either functionally related gene.

### Integrated assessment of genetic drug-target proxy validity

Integration of the findings across the five dimensions identified complementary sources of uncertainty for both instrument strategies (Figure 1B; Tables 1 and 2). For statistical instrument validity, the BP associations of the HbA1c-anchored instruments persisted after LD adjustment and clumping but were attenuated under LD-adjusted MR-Egger, and the FinnGen analysis did not establish replication. For molecular target specificity, colocalization identified distinct HbA1c and whole-blood *SLC5A2* expression signals, and both strategies were associated with expression of multiple neighboring genes. For tissue relevance, the HbA1c-lowering alleles were predominantly associated with lower *SLC5A2* expression in kidney cortex but higher expression in whole blood. For biomarker specificity, the HbA1c-anchored instruments showed both glycemic and erythrocytic associations. For pharmacological concordance, the HbA1c-anchored instruments showed glucose lowering with higher BP, whereas lower whole-blood *SLC5A2* expression was associated with lower BP but higher HbA1c and type 2 diabetes odds. Neither strategy was therefore consistently concordant with both the glycemic and BP-lowering effects of SGLT2 inhibition.

**Table 1.** Comparative assessment of HbA1c-anchored and expression-anchored genetic proxies at the *SLC5A2* locus.

| **Dimension** | **HbA1c-anchored instruments** | **Whole-blood expression-anchored instrument** |
|---|---|---|
| **Instrument number** | 13 in primary analysis | 1 |
| **Genetic exposure** | Lower HbA1c | Lower *SLC5A2* expression |
| **Systolic BP** | +0.419 SD | −0.105 SD |
| **Diastolic BP** | +0.265 SD | −0.064 SD |
| **Hypertension, UKB** | OR 1.42 | OR 0.92 |
| **Hypertension, FinnGen** | OR 1.21 | OR 0.93 |
| **Type 2 diabetes** | OR 0.64 | OR 1.41 |
| **HbA1c** | Instrument-selection phenotype | +0.129 SD |
| **Random glucose** | −0.260 SD | Not evaluated |
| **Erythrocytic associations** | Substantial | Not evaluated |
| **Kidney expression** | Predominantly lower | Not established |
| **Whole-blood expression** | Predominantly higher | Instrument-selection phenotype |
| **Neighboring-gene regulation** | Extensive | Extensive |
| **Target-specific mediation** | Not established | Not established |
| **Pharmacological concordance** | Glycemic component; discordant BP associations | Concordant BP direction; discordant glycemic associations |

**Table 2.**
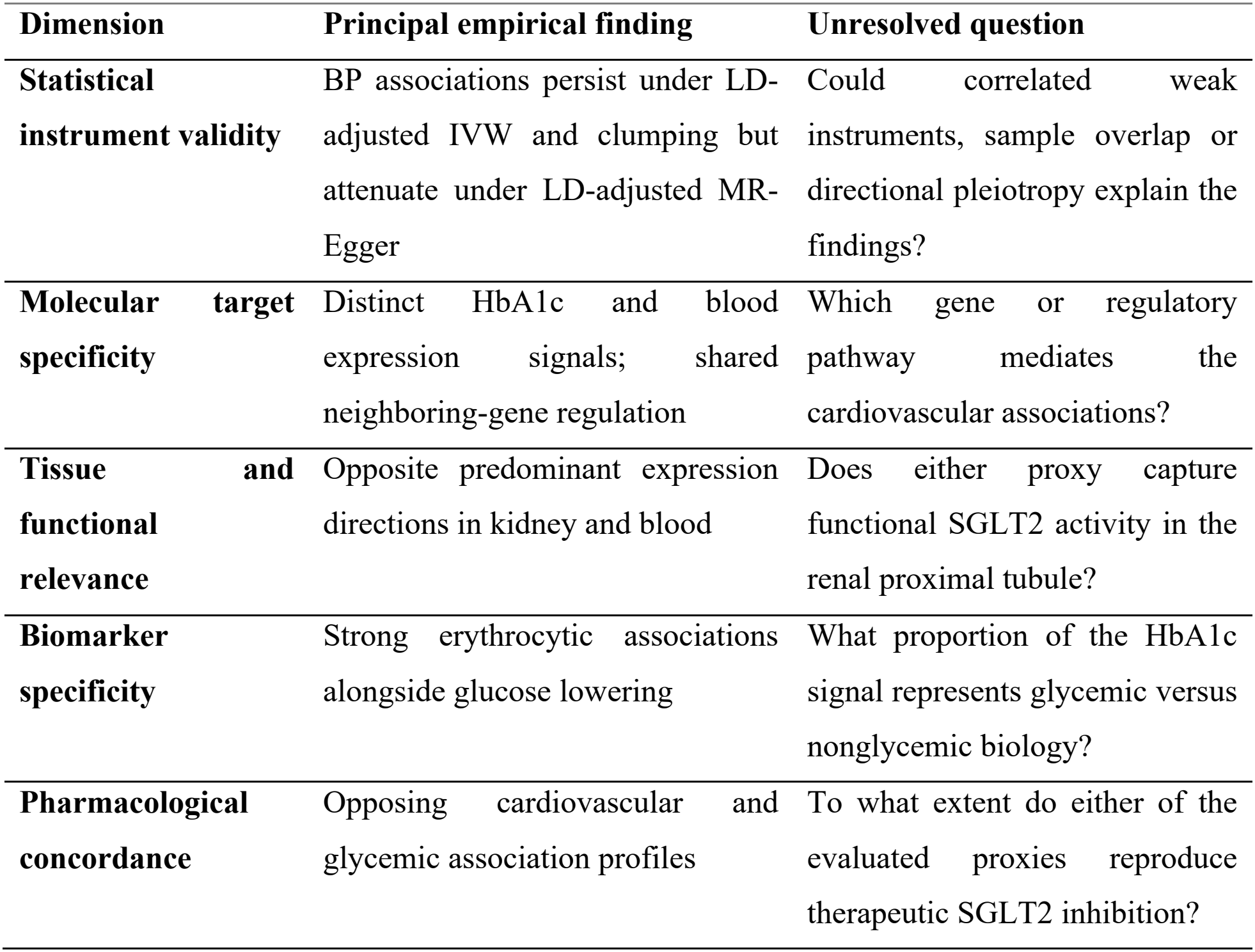
Multidimensional evaluation of genetic-proxy validity at the *SLC5A2* locus.

## Discussion

The increasing use of human genetic evidence to prioritize cardiovascular drug targets raises an important question: to what extent do genetic proxies reproduce the biological and pharmacological consequences of therapeutic target modulation? Using SGLT2 inhibition as a model, we demonstrate that genetic instruments derived from the same drug-target locus can exhibit contrasting associations across established pharmacological phenotypes. HbA1c-anchored SLC5A2 instruments were associated with higher systolic and diastolic BP despite evidence of glucose lowering and predominantly lower SLC5A2 expression in kidney cortex, whereas genetically lower whole-blood SLC5A2 expression was associated with lower BP but higher HbA1c and type 2 diabetes risk. Colocalization, tissue-specific expression, neighboring-gene regulation, and erythrocytic trait analyses identified several potential explanations for this discordance, highlighting the limitations of establishing genetic drug-target validity through a single downstream biomarker or molecular phenotype.

### Pharmacological discordance as a signal of uncertain genetic-proxy validity

SGLT2 inhibitors provide a particularly informative setting in which to examine genetic-proxy validity because their glycemic, hemodynamic, cardiovascular, and renal effects have been extensively characterized in randomized controlled trials [6–12], including reductions in systolic BP of approximately 3–4 mmHg and diastolic BP of 1.5–2 mmHg [9–11]. In contrast, the primary analysis in the present study associated genetically lower HbA1c at the SLC5A2 locus with higher systolic and diastolic BP, and the independent FinnGen hypertension analysis was directionally concordant but insufficiently precise to establish replication.

An important distinction is that discordance between genetic and pharmacological associations does not, by itself, demonstrate that a genetic instrument is invalid. Genetic variation generally represents lifelong, relatively small perturbations, whereas pharmacological inhibition is initiated at a particular life stage and produces dose-dependent changes in target activity [2,3]. Furthermore, the BP-lowering effects of SGLT2 inhibitors may depend on baseline glycemia, renal function, filtered glucose load, concomitant medications, and compensatory physiological responses [5,11,12]. The populations represented in general-population genome-wide association studies (GWASs) therefore differ from those enrolled in cardiovascular and diabetes outcome trials.

Nevertheless, the contrasting glycemic and BP association profiles of the two instrument strategies, together with evidence of complex regulatory architecture and substantial erythrocytic associations, raise concerns about whether either strategy exclusively represents SGLT2 modulation. Rather than interpreting the observed BP associations as evidence that lifelong SGLT2 inhibition increases BP, we propose that pharmacological discordance should prompt a more comprehensive assessment of instrument specificity. Established treatment phenotypes can therefore serve as complementary pharmacological benchmarks that inform, rather than replace, formal assessment of the instrumental variable assumptions.

### Biomarker-based instruments may capture biological pathways beyond the therapeutic target

A central finding of this study is that HbA1c-anchored SLC5A2 instruments capture substantial erythrocytic variation in addition to glycemic variation. HbA1c has consequently been used to construct genetic instruments for SGLT2 inhibition [13–16], but it represents the combined influence of circulating glucose concentrations, erythrocyte lifespan, and other determinants of red blood cell physiology [20]. The HbA1c-anchored instruments were associated with lower random glucose, but the association with type 2 diabetes was imprecise in the primary analysis, and the instruments showed a pronounced association with red cell distribution width that remained significant after accounting for LD, together with a nominal association with higher reticulocyte count. These findings suggest that the selected variants capture biological processes extending beyond glucose regulation.

The erythrocytic associations are particularly relevant because changes in erythrocyte turnover can influence HbA1c independently of circulating glucose. Consequently, scaling genetic estimates to changes in HbA1c may not provide a reliable measure of the degree of glycemic perturbation or therapeutic target engagement. This introduces uncertainty into both the biological interpretation and quantitative comparison of genetic estimates with pharmacological effects.

Importantly, erythrocytic associations cannot automatically be classified as horizontal pleiotropy. Pharmacological SGLT2 inhibition itself influences erythropoietin concentrations, iron metabolism, and red blood cell physiology [52]. Some erythrocytic associations could therefore represent downstream consequences of target modulation rather than pathways independent of SGLT2. Nevertheless, the absence of clear associations with hemoglobin or hematocrit in the primary genetic analysis contrasts with established hematological responses to SGLT2 inhibitors and warrants further investigation.

At the variant level, most HbA1c-anchored variants were associated with lower red cell distribution width and higher systolic BP, whereas rs6565234 was associated with lower glucose without detectable erythrocytic associations and showed no evidence of higher systolic BP. This pattern raises the possibility that BP associations differ between glycemic and erythrocytic components of the locus, but the low allele frequency and imprecision of the single-variant estimates, together with the absence of rs6565234 from the LD reference panel, preclude definitive conclusions.

Future signal-level colocalization and conditional analyses integrating glucose, HbA1c, erythrocytic traits, renal SLC5A2 expression, and BP could help determine whether the cardiovascular associations originate from distinct biological pathways. More broadly, these findings illustrate a challenge for drug-target MR: downstream biomarkers may be clinically informative without being sufficiently specific to establish genetic perturbation of their intended therapeutic targets.

### Cis-regulatory architecture limits target-specific attribution

The use of cis-acting variants is commonly intended to improve biological specificity in drug-target MR [1–3]. However, proximity to a target gene does not guarantee that the associated variants exert their effects exclusively through that gene. This distinction is particularly important in gene-dense regions containing shared regulatory elements and correlated molecular quantitative trait loci.

Our colocalization analyses indicated that the HbA1c and whole-blood SLC5A2 expression associations arise from distinct genetic signals, consistently across genomic windows, alternative prior specifications, and analyses allowing for multiple causal variants. The expression-anchored signal was also shared with expression signals for several neighboring genes, including ARMC5, BCKDK, TGFB1I1, and C16orf58.

The neighboring-gene analysis further showed that variants selected to represent SGLT2 inhibition exhibited substantially stronger statistical associations with expression of several adjacent genes than with SLC5A2 itself. Differences in statistical significance do not necessarily establish differences in biological mediation, because expression abundance and measurement precision vary between genes. Nevertheless, the extensive shared regulatory architecture limits confident attribution of the observed cardiovascular associations exclusively to SLC5A2.

ARMC5 is one potentially relevant alternative candidate given its established involvement in adrenal biology and previous genetic associations with hypertension [53,54]. However, the moderate colocalization probabilities for systolic BP with both ARMC5 and SLC5A2 do not distinguish between these candidate genes. The present findings therefore identify alternative regulatory explanations rather than establish a causal role for ARMC5 in the observed BP association.

The sensitivity of colocalization results to the genomic region examined further illustrates this complexity. Evidence of a shared HbA1c–diastolic BP signal emerged only in the wider window, with a credible set that did not contain the selected instruments, suggesting that additional regional signals may contribute to the relationship between glycemic and cardiovascular phenotypes without establishing mediation through SLC5A2.

More broadly, even when a molecular exposure and a cardiovascular outcome colocalize, the underlying variant may influence several genes. Integrating regional fine-mapping, neighboring-gene regulation, tissue-specific molecular data, and functional evidence is therefore important for distinguishing locus-level associations from target-specific effects.

### Tissue relevance and the distinction between gene expression and target activity

The divergent directions of SLC5A2 expression associations in kidney cortex and whole blood introduce another dimension of genetic-proxy validity, consistent with the tissue-dependent architecture of genetic regulation documented by GTEx [35]. Because the principal site of SGLT2 inhibitor action is the renal proximal tubule, whole-blood expression may provide a statistically accessible molecular phenotype without adequately representing regulation in the cells responsible for therapeutic activity, and the larger sample sizes of blood eQTL resources do not compensate for limited biological relevance. Although the kidney expression findings are directionally consistent with reduced SGLT2 activity, the small GTEx kidney cortex sample, correlation among the selected variants, and absence of kidney-specific colocalization prevent definitive attribution of the HbA1c signal to renal *SLC5A2* regulation.

A further consideration is that altered gene expression and pharmacological inhibition are not biologically interchangeable. SGLT2 inhibitors directly modulate transporter activity within the SGLT2–MAP17 complex [49]. Experimental evidence also implicates functional coupling with the sodium–hydrogen exchanger NHE3 in the natriuretic effects of SGLT2 inhibition [50,55]. Small lifelong differences in SLC5A2 transcription may therefore fail to reproduce changes in transporter activity, protein interactions, and renal sodium handling induced by pharmacological inhibition. Our exploratory partner-gene analyses did not resolve this distinction. Because these analyses used blood expression instruments, they cannot establish how genetic perturbation of MAP17 or NHE3 influences transporter function in the renal proximal tubule.

Collectively, these findings emphasize that the biological relevance of a genetic drug-target proxy depends on more than the presence of a statistically significant cis-eQTL. Relevant tissue, cell type, molecular function, and pharmacological mechanism should be considered when interpreting genetic estimates of therapeutic target modulation.

### Toward multidimensional evaluation of cardiovascular drug-target genetic proxies

Previous studies have reported associations between genetically proxied SGLT2 inhibition and cardiovascular, metabolic, and renal outcomes [13–19]. However, concerns regarding instrument construction, inconsistent glycemic associations, and the difficulty of identifying valid SGLT2 instruments have also emerged [24,25]. The present study extends these observations by examining several complementary dimensions of genetic-proxy validity within a single clinically established cardiovascular drug-target system.

We propose that evaluating cardiovascular drug-target proxies should encompass five complementary dimensions. First, statistical instrument validity requires adequate instrument strength, appropriate treatment of LD, accurate allele harmonization, and assessment of exposure–outcome sample overlap. Second, molecular target specificity requires investigation of regional genetic architecture, colocalization, and regulatory effects on neighboring genes. Third, tissue and functional relevance require evidence that the genetic perturbation operates in the biological context in which the therapeutic target acts. Fourth, biomarker specificity requires consideration of whether the downstream phenotype reflects target engagement or additional biological pathways. Finally, pharmacological concordance requires comparison of genetic associations across multiple established treatment phenotypes, while recognizing differences between lifelong genetic variation and pharmacological intervention.

These dimensions address distinct but interrelated sources of uncertainty. A statistically strong genetic association with a downstream biomarker may be biologically non-specific. A colocalized molecular association may implicate several neighboring genes. A tissue-relevant expression instrument may not reproduce the functional consequences of protein inhibition. Similarly, concordance with an established clinical treatment effect may arise through biological pathways other than the intended drug target.

Under this framework, discordance is not treated as definitive evidence against a therapeutic target or as automatic rejection of a genetic instrument; instead, it identifies uncertainty concerning the relationship between the genetic perturbation and the intended pharmacological intervention, and the degree of causal attribution should reflect the convergence of evidence across dimensions. This distinction is important for cardiovascular precision medicine: misattributing a locus-level association to a specific therapeutic target could lead to incorrect conclusions regarding drug efficacy or safety, whereas dismissing a target solely because a genetic proxy fails to reproduce a particular treatment phenotype could obscure a potentially valuable intervention.

Our findings do not challenge the established cardiovascular benefits of SGLT2 inhibitors. Rather, they highlight the need for careful interpretation of genetic evidence used to investigate additional indications, mechanisms, or adverse effects of this drug class. The proposed multidimensional approach may also be applicable to other cardiovascular drug targets for which genetic instruments are constructed using downstream biomarkers or molecular phenotypes, although its broader applicability requires evaluation across additional targets.

### Strengths and limitations

The principal strength of this study is the integration of complementary genetic and biological analyses to investigate drug-target proxy validity. Rather than relying solely on a conventional MR estimate, we evaluated correlated and clumped instruments, regional colocalization, tissue-dependent expression, neighboring-gene regulation, and glycemic and erythrocytic phenotypes, and examined directional agreement in an independent FinnGen outcome population.

Several limitations warrant consideration. First, the HbA1c and principal BP GWASs were derived from UK Biobank, resulting in substantial potential participant overlap. Although individual variant F-statistics exceeded conventional thresholds, correlation among the instruments may reduce their collective strength. Consequently, weak-instrument bias in the presence of sample overlap cannot be excluded [22,23]. Independent BP GWASs and weak-instrument-robust analyses are required to establish the robustness of the observed associations. Second, although the FinnGen hypertension estimate was directionally consistent with that from UK Biobank, its confidence interval was wide and included the null. The independent analysis therefore does not constitute definitive replication. Differences in hypertension definitions and covariate adjustment between the datasets, including BMI adjustment in the UK Biobank hypertension GWAS, may also influence comparability.

Third, the LD-adjusted MR-Egger estimates for systolic and diastolic BP were substantially attenuated. Although regression dilution may contribute to this attenuation [43], sensitivity to directional pleiotropy cannot be excluded. Conventional sensitivity estimators that do not explicitly account for LD should not be interpreted as independent confirmation of the primary correlated-instrument results. Additionally, the expression-anchored analysis relied on a single independent variant, limiting formal assessment of pleiotropy.

Fourth, colocalization probabilities were influenced by the genomic window examined, and the multi-signal analyses were restricted by the available LD reference data. Limited statistical power for regional BP and kidney expression associations may also have constrained the identification of shared causal variants. Larger tissue-relevant molecular datasets and more comprehensive regional fine-mapping are needed.

Fifth, the HbA1c exposure was inverse-rank normalized. Consequently, standardized genetic estimates cannot be directly equated with a fixed absolute change in HbA1c or compared quantitatively with drug-induced HbA1c reductions without additional assumptions. Similarly, approximate BP conversions do not establish equivalence between the magnitude of lifelong genetic perturbation and pharmacological treatment.

Sixth, the erythrocytic and neighboring-gene analyses are primarily hypothesis-generating. They identify potential alternative biological pathways but do not establish which pathway mediates the observed BP associations or whether the instrumental variable exclusion-restriction assumption is violated.

Finally, the analyses were based on predominantly European-ancestry populations and sex-combined GWAS summary statistics. Differences in LD architecture, allele frequencies, regulatory effects, and biological responses across populations may limit generalizability. The proposed multidimensional evaluation framework was derived from the SLC5A2 locus and requires assessment across other therapeutic targets.

## Conclusions

HbA1c-anchored and expression-anchored genetic instruments at the SLC5A2 locus exhibit discordant glycemic and cardiovascular association profiles. Evidence of erythrocytic associations, tissue-dependent expression, and shared neighboring-gene regulation limits confident attribution of these associations exclusively to SGLT2 modulation. These findings illustrate the limitations of validating genetic drug-target proxies using a single downstream biomarker or molecular phenotype. A multidimensional evaluation integrating statistical instrument validity, molecular specificity, tissue and functional relevance, biomarker specificity, and pharmacological concordance may improve the interpretation of human genetic evidence in cardiovascular therapeutic development and precision medicine.

## Data Availability

The GWAS summary statistics used in this study are publicly available through the IEU OpenGWAS database, FinnGen, eQTLGen, and GTEx. Dataset identifiers, sample characteristics, analytical scales, harmonized associations, and LD information are provided in Additional files 1 and 2. Protein association data are available through STRING, and the 1000 Genomes European LD reference panel is available through the MRC-IEU resource. The analysis code is available at https://github.com/NismabiG/SGLT2-drug-target-MR.

## Abbreviations

BP: blood pressure
DBP: diastolic blood pressure
eQTL: expression quantitative trait locus
GTEx: Genotype-Tissue Expression project
GWAS: genome-wide association study
HbA1c: glycated hemoglobin
IVW: inverse-variance weighted
LD: linkage disequilibrium
MCH: mean corpuscular hemoglobin
MCV: mean corpuscular volume
MR: Mendelian randomization
NHE3: sodium–hydrogen exchanger 3
PP.H3 / PP.H4: posterior probability of distinct / shared causal variants
RCT: randomized controlled trial
RDW: red cell distribution width
SBP: systolic blood pressure
SGLT2: sodium–glucose cotransporter 2
SMR: summary-data-based Mendelian randomization
STROBE-MR: Strengthening the Reporting of Observational Studies in Epidemiology using Mendelian Randomization

## Declarations

## Ethics approval and consent to participate

This study used publicly available summary-level data. Ethical approval and informed consent were obtained by the original contributing studies; no new ethical approval was required.

## Consent for publication

Not applicable.

## Authors’ contributions

NAN conceived the study, curated the data, developed the analysis code, performed the formal analysis, prepared the figures and wrote the original draft. AJ contributed to the conceptualization, initial analysis and critically reviewed the manuscript. FA-K contributed to figure design and critically reviewed the manuscript. DV provided supervision and critically reviewed the manuscript. PVJ contributed to the conceptualization, supervised the study, provided clarifications on the analysis and reviewed and edited the manuscript. All authors read and approved the final manuscript.

## Acknowledgements

We thank the participants and investigators of UK Biobank, FinnGen, the eQTLGen Consortium and the Genotype-Tissue Expression (GTEx) project, and all GWAS consortia that made their summary statistics publicly available.

## Use of artificial intelligence tools

Claude (Anthropic) was used to assist with R code development, figure preparation, checking of reported numbers against analysis outputs, and language editing. ChatGPT (OpenAI) helped in the formatting of final version of the manuscript and cross verification. All analyses, code, figures, and text were reviewed and verified by the authors, who take full responsibility for the content of this manuscript.

## Additional files

**Additional file 1 (.docx).** Supplementary figures and tables. Figures S1–S9 (funnel plots, single-variant estimates, scatter plots, leave-one-out analyses, extended estimator comparison, instrument effects on HbA1c and blood *SLC5A2* expression, partner-gene MR and STRING analyses) and Tables S1–S28 with notes.

**Additional file 2 (.xlsx).** Supplementary tables in spreadsheet format. Tables S1–S28, including the large tables S3, S9, S10, S12 and S23 that are provided only in this file.

**Additional file 3 (.docx).** STROBE-MR checklist. Completed Strengthening the Reporting of Observational Studies in Epidemiology using Mendelian Randomization checklist.

