## Supplementary material for "Dissecting genetic and pharmacological discordance at the *SLC5A2* locus: implications for drug-target validation": Suppl File 1

**ADDITIONAL FILE 1**

**Cardiovascular and glycemic association profiles of HbA1c-anchored genetic instruments at the *SLC5A2* locus**

#### Contents

- Supplementary Methods
- Notes on the Supplemental Tables
- Figure S1–S9
- Table S1–S28 (Tables S3, S9, S10, S12 and S23 are provided in Additional file 2, Excel workbook)

*Each figure and table title is listed below.*

- Figure S1. Funnel plots of single-variant estimates.
- Figure S2. Single-variant estimates for each outcome.
- Figure S3. Scatter plots of variant–outcome versus variant–HbA1c associations.
- Figure S4. Leave-one-out analyses.
- Figure S5. Extended comparison of Mendelian randomization estimators.
- Figure S6. Instrument effects on HbA1c and blood *SLC5A2* expression.
- Figure S7. Partner-gene expression-anchored MR.
- Figure S8. SGLT2 protein interaction network (STRING v12).
- Figure S9. SGLT2 interaction partners by evidence type.
- Table S1. Instrumental variables (*SLC5A2* cis-variants), oriented to HbA1c lowering
- Table S2. Data sources, sample sizes, units and conversions (unit audit)
- Table S3. Harmonized SNP-exposure and SNP-outcome associations
- Table S4. Instruments used per outcome (after harmonization)
- Table S5. Mendelian randomization estimates, all methods (incl. LD-corrected and clumped)
- Table S6. Heterogeneity (Cochran's Q) and instrument precision (I²GX)
- Table S7. Horizontal pleiotropy: MR-Egger intercept
- Table S8. Steiger directionality test
- Table S9. Leave-one-out analysis (IVW)
- Table S10. Single-SNP (Wald ratio) estimates
- Table S11. Colocalization (coloc.abf), ±500 kb and ±100 kb
- Table S12. Colocalization prior (p12) sensitivity
- Table S13. Colocalization allowing multiple causal variants (coloc.susie, 1000 Genomes EUR LD)
- Table S14. Instrument direction: HbA1c lowering vs *SLC5A2* expression (eQTLGen)
- Table S15. Cross-check: reproduction of the original analysis vs corrected analysis
- Table S16. Cross-check: manual estimators vs TwoSampleMR and leave-one-out bracketing
- Table S17. Pairwise LD (r, 1000 Genomes EUR) among instruments, aligned to effect alleles
- Table S18. Candidate blood pressure GWAS in OpenGWAS considered for replication outside UK Biobank
- Table S19. Expression-anchored instruments: *SLC5A2* cis-eQTLs (eQTLGen whole blood) and instrument sets
- Table S20. Expression-anchored MR: per 1-SD lower *SLC5A2* expression (inhibition-like) on BP, hypertension, type 2 diabetes and HbA1c
- Table S21. Kidney cortex and whole-blood eQTL look-up of the HbA1c instruments (GTEx v8), aligned to the HbA1c-lowering allele
- Table S22. *SLC5A2* median expression across GTEx v8 tissues
- Table S23. Neighboring-gene eQTL look-up (eQTLGen): HbA1c instruments and blood *SLC5A2* eQTL lead, aligned to the reference allele
- Table S24. Neighboring-gene summary and colocalization (PP.H3/PP.H4) with HbA1c, BP and hypertension (±100 kb of *SLC5A2*)
- Table S25. Effect of genetically lower HbA1c (*SLC5A2* instruments) on glucose and red-cell traits
- Table S26. Per-variant z-scores across traits, aligned to the HbA1c-lowering allele
- Table S27. Partner-gene expression-anchored MR: *PDZK1IP1* (MAP17) and *SLC9A3* (NHE3), per 1-SD lower expression
- Table S28. STRING v12 interaction partners of SGLT2 (*SLC5A2*)

### Supplementary Methods

**Instrument strength**

Marginal instrument strength was characterized using the individual variant F-statistic, F = β²/SE², where β and SE are the variant–exposure association and its standard error. The variance in HbA1c explained by each variant was estimated as R² = 2f(1 − f)β², where f is the effect allele frequency. Because the instruments were correlated, these quantities describe marginal rather than collective instrument strength.

**Outcome data**

UK Biobank hypertension summary statistics (Dönertaş et al.; GWAS Catalog GCST90038604) were adjusted for age, body mass index, assessment center, ethnicity, genotyping batch, and 20 genetic principal components. Because the GWAS used a linear mixed model for a binary phenotype, β and SE were divided by s(1 − s), with s = 0.268, to approximate the log-odds scale (Lloyd-Jones et al.).

SBP and DBP summary statistics were obtained from the MRC-IEU UK Biobank GWAS pipeline (OpenGWAS identifiers ukb-b-20175 and ukb-b-7992; 436,419 and 436,424 participants). Both were derived from automated BP measurements (UK Biobank Data-Fields 4080 and 4079), expressed in standardized units, and were not corrected for antihypertensive medication use.

Erythrocytic traits were inverse-rank-normalized UK Biobank GWAS of hemoglobin (Data-Field 30020), red blood cell count (30010), hematocrit (30030), mean corpuscular volume (30040), mean corpuscular hemoglobin (30050), red cell distribution width (30070), and reticulocyte count (30250).

Candidate independent SBP and DBP GWAS datasets in OpenGWAS were screened for ancestry compatibility and participant overlap with the HbA1c exposure GWAS (Table S18).

**Harmonization**

Palindromic variants were retained when allele frequencies permitted strand inference, using a minor allele frequency threshold of 0.42. Proxy variants with r² ≥ 0.8 were permitted when an instrument was unavailable in an outcome GWAS, but all 14 instruments were available for the principal outcomes and no proxies were used.

**Sensitivity analyses**

Conventional analyses of the 14-variant instrument set comprised IVW with fixed and multiplicative random effects, MR-Egger regression, weighted median, simple mode, and weighted mode estimators. Cochran’s Q statistics, MR-Egger intercept tests, single-variant Wald ratios, and leave-one-out IVW analyses characterized heterogeneity, potential directional pleiotropy, and the influence of individual variants. MR-PRESSO was not applied because its conventional implementation assumes independent instruments. Conventional IVW, MR-Egger, and weighted median estimates were cross-checked against independently coded estimators (Table S16).

**Colocalization**

Single-nucleotide variants with minor allele frequency > 0.01 were retained, and ambiguous palindromic variants with minor allele frequency > 0.42 were excluded. The variant rs8050500 was excluded because its exceptionally strong HbA1c association (P = 1.1 × 10⁻³⁰) was not supported by the association pattern of nearby LD-correlated variants, raising concern about a possible genotyping or imputation artifact. For UK Biobank hypertension, colocalization used association P-values and allele frequencies rather than regression coefficients.

coloc.susie analyses used LD from the 1000 Genomes European reference panel for 300 variants per genomic window. Credible-set pairs were evaluated where independent signals could be identified for both traits (Table S13).

**Tissue-specific expression look-up**

Associations of the 14 instruments with *SLC5A2* expression in GTEx version 8 kidney cortex (n = 73 donors) and whole blood (n = 670 donors) were retrieved through the GTEx Portal API (dyneqtl endpoint) in September 2026. Normalized effect sizes were aligned to the HbA1c-lowering allele.

**Functionally related genes and protein network**

For *PDZK1IP1* and *SLC9A3*, eQTLGen whole-blood cis-eQTLs within ±500 kb of each gene were selected at P < 5 × 10⁻⁸ and clumped at r² < 0.1 using the 1000 Genomes European reference panel. Associations with SBP, DBP, HbA1c, and hypertension in UK Biobank and hypertension and type 2 diabetes in FinnGen were estimated using the Wald ratio and SMR test for single-variant instruments and IVW for multiple-variant instruments. The Bonferroni threshold was P < 0.004 (0.05/12; two genes and six outcomes).

The SGLT2 protein association network was retrieved from STRING version 12 (Homo sapiens; minimum combined score 0.4; 15 highest-ranked partners). Combined, experimental, database, and text-mining evidence scores were examined. Protein association evidence was not interpreted as confirmation of direct physical interaction or causal mediation.

**Software**

Analyses were performed using R version 4.5.1. MR analyses used TwoSampleMR 0.7.11 and MendelianRandomization 0.10.0; colocalization used coloc 5.2.3 and susieR 0.14.2; GWAS summary statistics were accessed using ieugwasr 1.2.0; LD calculation and clumping used PLINK 1.9 through plinkbinr. Additional analyses and visualization used psych 2.6.5, httr, jsonlite, data.table 1.17.8, ggplot2 4.0.3, patchwork 1.3.2, and ggrepel. Supplementary documents were generated using openxlsx 4.2.9, officer 0.7.6, and flextable 0.10.1. The random seed was set to 2026. Code is available at https://github.com/NismabiG/SGLT2-drug-target-MR.

### Notes on the Supplemental Tables

- The exposure is genetically proxied HbA1c lowering through *SLC5A2* cis-variants; all estimates are per 1-SD genetically lower HbA1c (about 6.7 mmol/mol).
- Binary outcomes are reported as odds ratios. UK Biobank hypertension estimates (BOLT-LMM, linear 0/1 scale) were converted to log odds by dividing β and SE by s(1 − s), where s is the case fraction (0.268).
- Systolic and diastolic BP (UK Biobank, MRC-IEU pipeline) are in SD units; mmHg values are approximate (β × outcome SD).
- UK Biobank outcomes share participants with the HbA1c exposure GWAS (complete overlap); FinnGen and eQTLGen do not.
- Bonferroni threshold for the three primary outcomes: P < 0.017 (0.05/3).
- Abbreviations: BP, blood pressure; CI, confidence interval; DBP, diastolic blood pressure; EA, effect allele; EAF, effect allele frequency; eQTL, expression quantitative trait locus; HTN, hypertension; IVW, inverse-variance weighted; LD, linkage disequilibrium; LOO, leave-one-out; NES, normalized effect size; OA, other allele; OR, odds ratio; PP, posterior probability; SBP, systolic blood pressure; SE, standard error; UKB, UK Biobank.

### Supplementary Figures

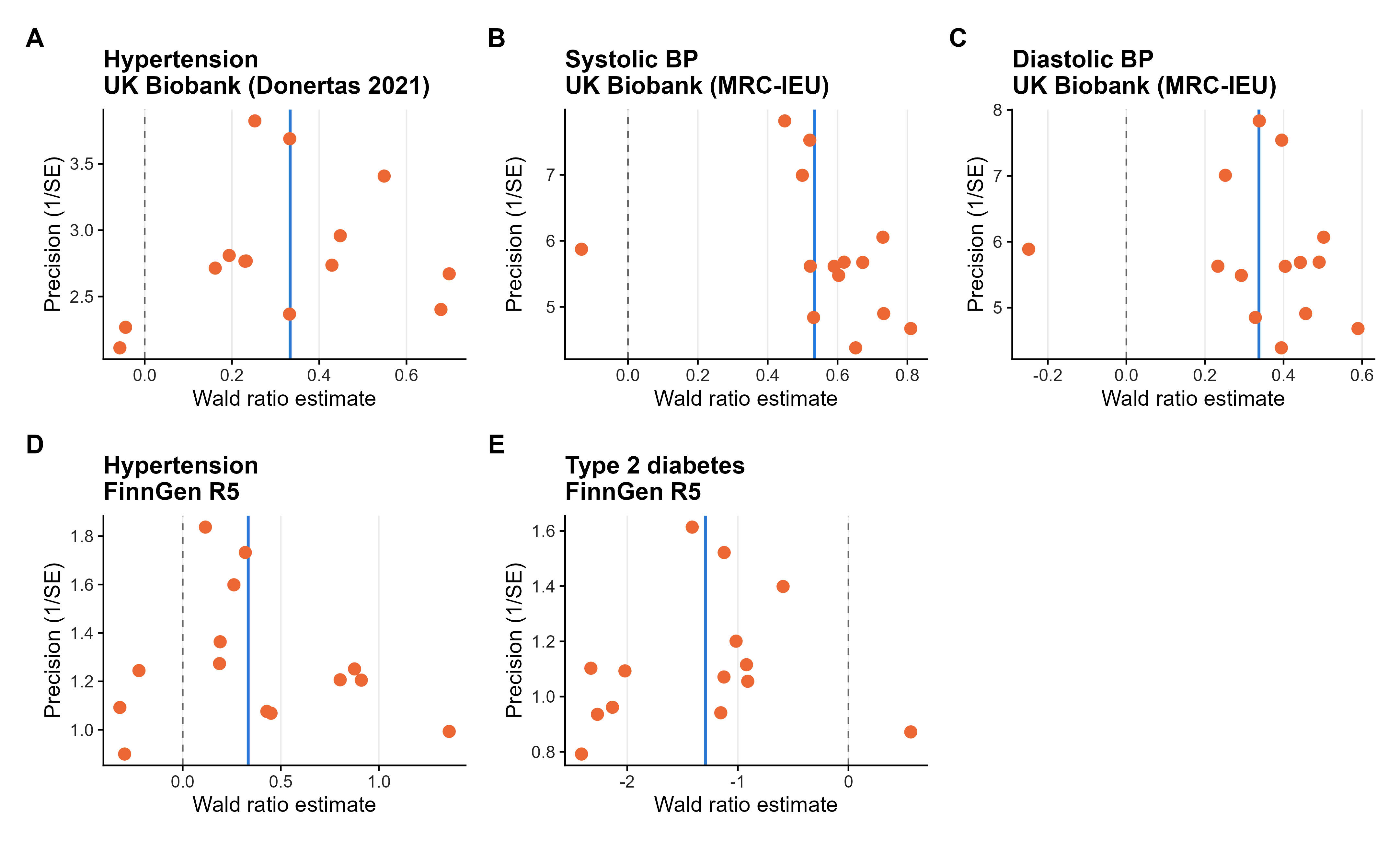

**Figure S1. Funnel plots of single-variant estimates.** Single-variant Wald ratio estimates for the 14 *SLC5A2* instruments are plotted against their precision (1/SE) for (A) hypertension in UK Biobank, (B) systolic BP, (C) diastolic BP, (D) hypertension in FinnGen R5 and (E) type 2 diabetes in FinnGen R5. The solid blue line shows the inverse-variance weighted estimate and the dashed line the null. Estimates are per 1-SD genetically lower HbA1c, on the log-odds scale for binary outcomes and in SD units for BP. BP indicates blood pressure.

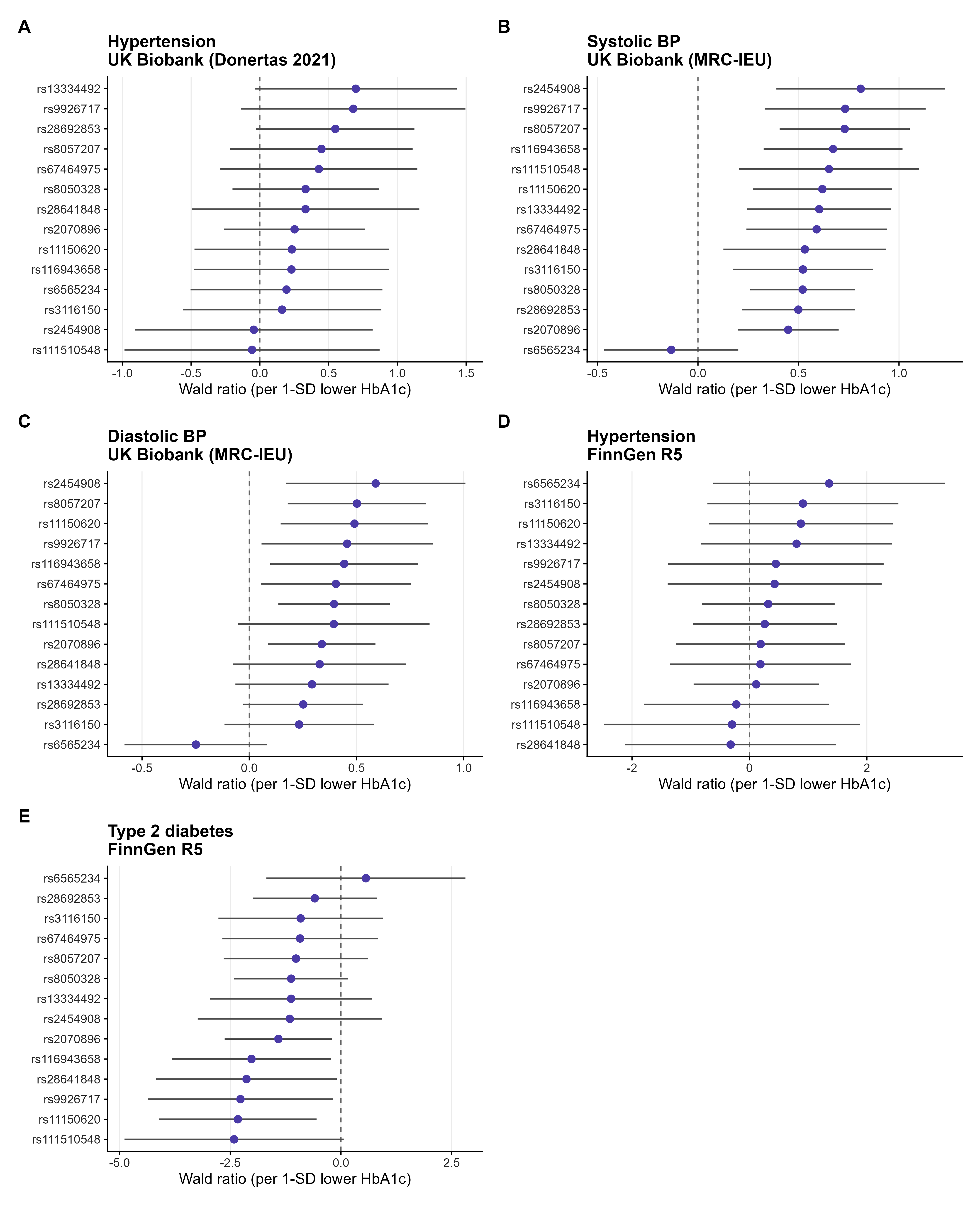

**Figure S2. Single-variant estimates for each outcome.** Wald ratio estimates (points) with 95% CIs (lines) per 1-SD genetically lower HbA1c for each of the 14 instruments, for (A) hypertension in UK Biobank, (B) systolic BP, (C) diastolic BP, (D) hypertension in FinnGen R5 and (E) type 2 diabetes in FinnGen R5. The dashed line marks the null. rs6565234 was the only variant with an inverse association with BP. Estimates are given in Table S10.

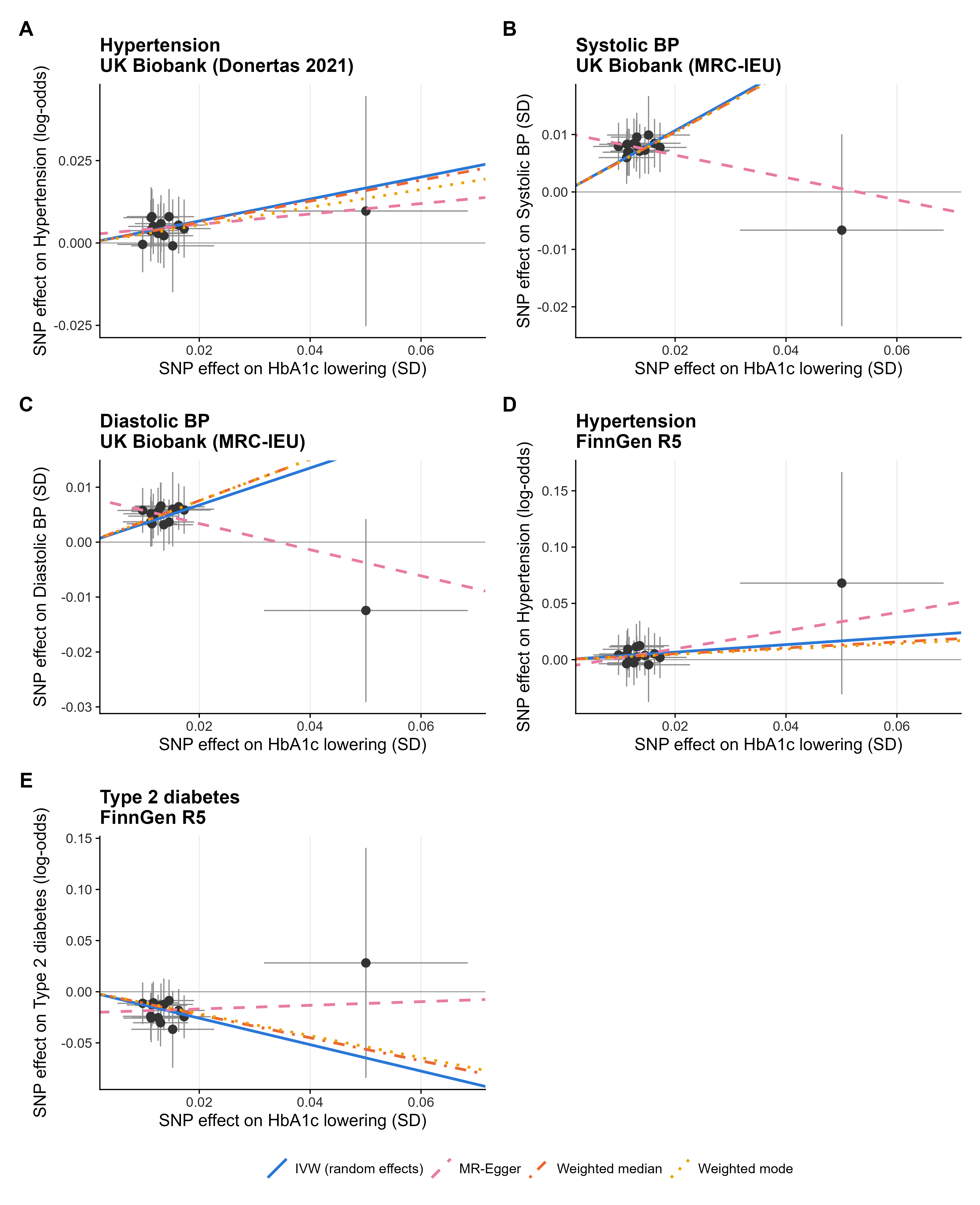

**Figure S3. Scatter plots of variant–outcome versus variant–HbA1c associations.** Each point is one instrument, with 95% CIs. Lines show the conventional IVW, MR-Egger, weighted median and weighted mode slopes for (A) hypertension in UK Biobank, (B) systolic BP, (C) diastolic BP, (D) hypertension in FinnGen R5 and (E) type 2 diabetes in FinnGen R5. The outlying variant is rs6565234. Associations are given in Table S3. BP indicates blood pressure; and IVW, inverse-variance weighted.

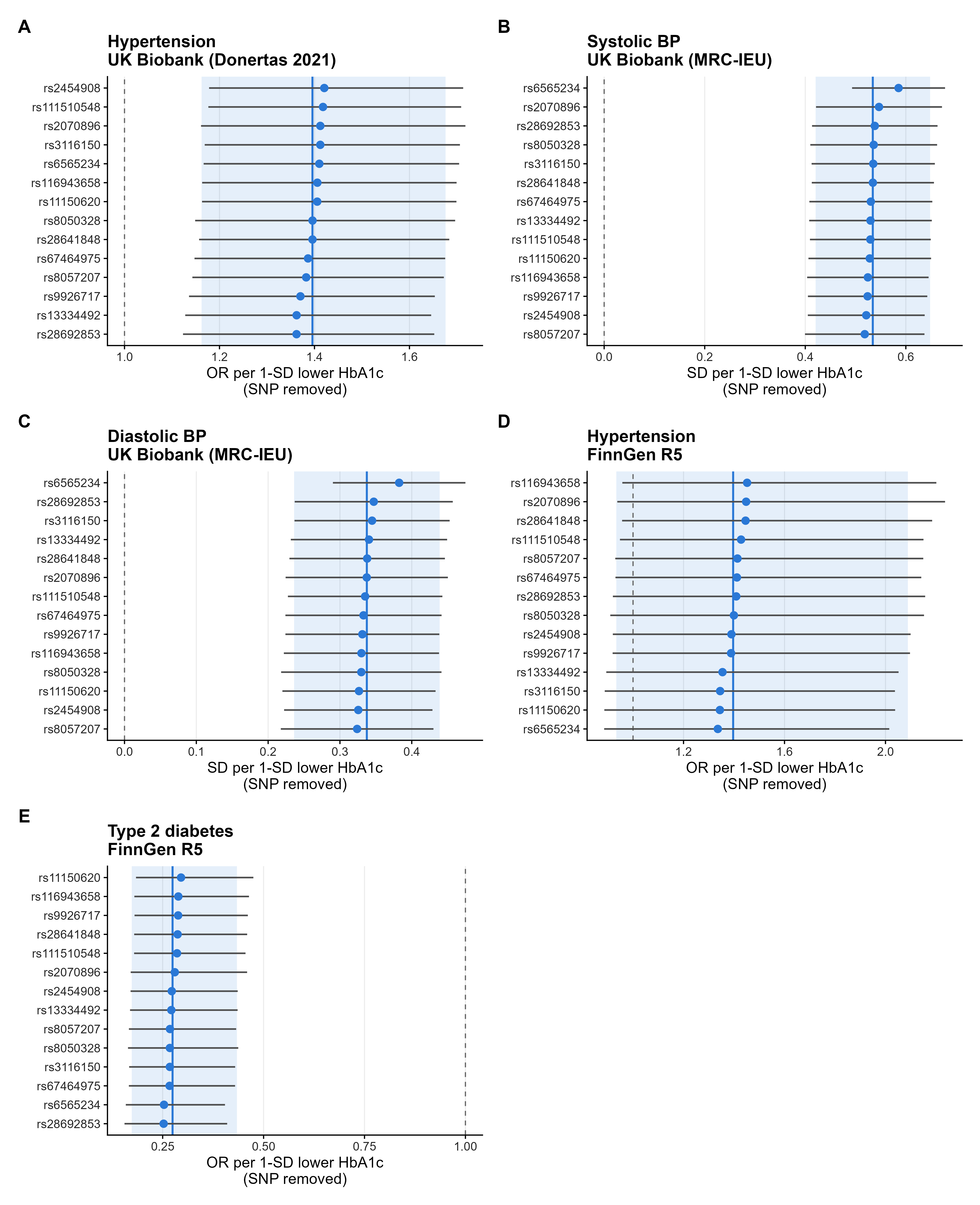

**Figure S4. Leave-one-out analyses.** IVW estimates with 95% CIs after removing each instrument in turn, for (A) hypertension in UK Biobank, (B) systolic BP, (C) diastolic BP, (D) hypertension in FinnGen R5 and (E) type 2 diabetes in FinnGen R5. The solid line and shaded band show the full conventional IVW estimate (14 variants) and its 95% CI. Data are given in Table S9. BP indicates blood pressure; and IVW, inverse-variance weighted.

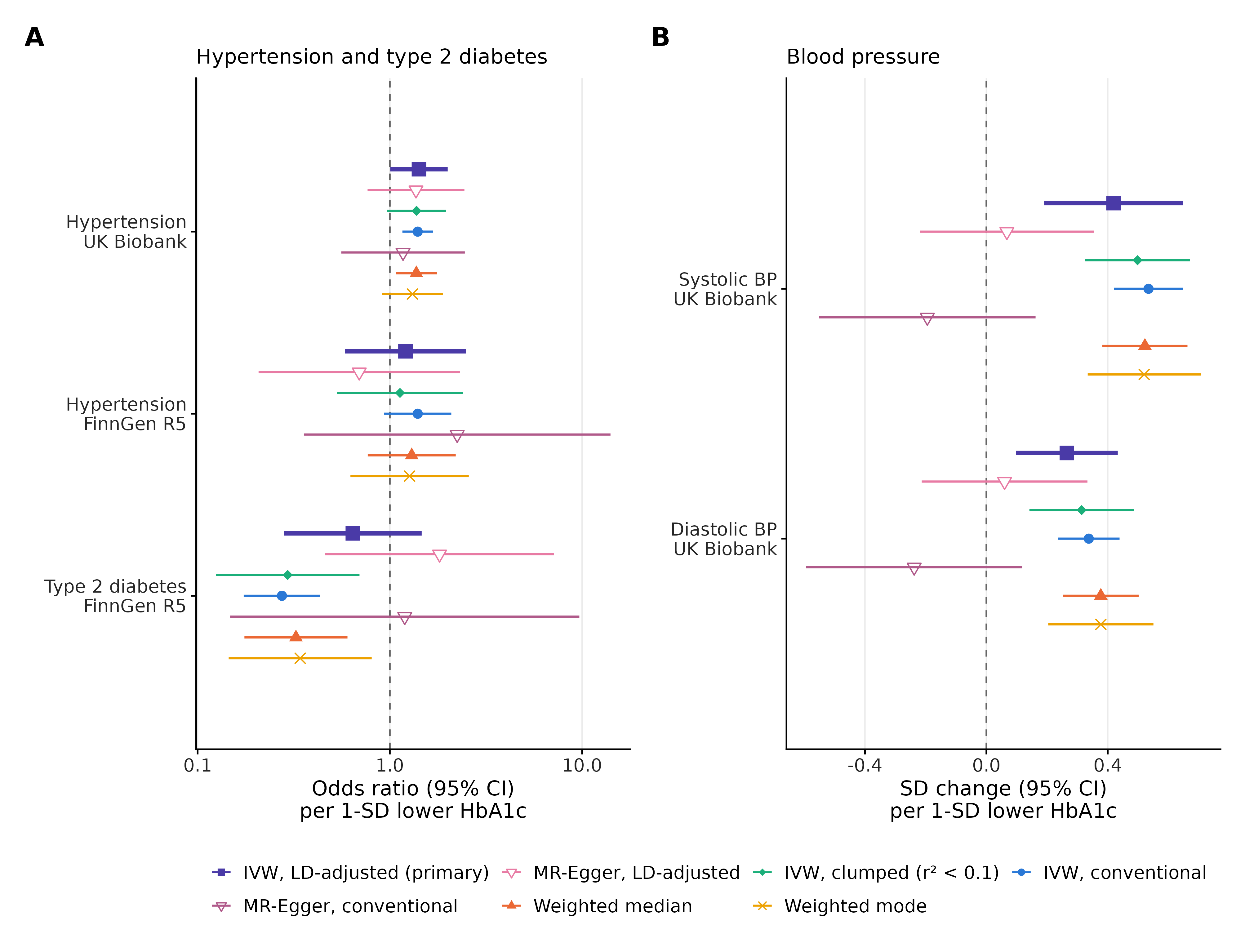

**Figure S5. Extended comparison of Mendelian randomization estimators.** Estimates per 1-SD genetically lower HbA1c from all seven estimators: LD-adjusted IVW (primary; 13 variants), LD-adjusted MR-Egger (13 variants), IVW with instruments clumped at r² < 0.1 (3 variants), and conventional IVW, MR-Egger, weighted median and weighted mode (14 variants). (A) Odds ratios (log scale) for hypertension (UK Biobank and FinnGen R5) and type 2 diabetes (FinnGen R5). (B) SD change in systolic and diastolic BP (UK Biobank). Lines show 95% CIs; the dashed line marks the null. Data are given in Table S5. BP indicates blood pressure; IVW, inverse-variance weighted; and LD, linkage disequilibrium.

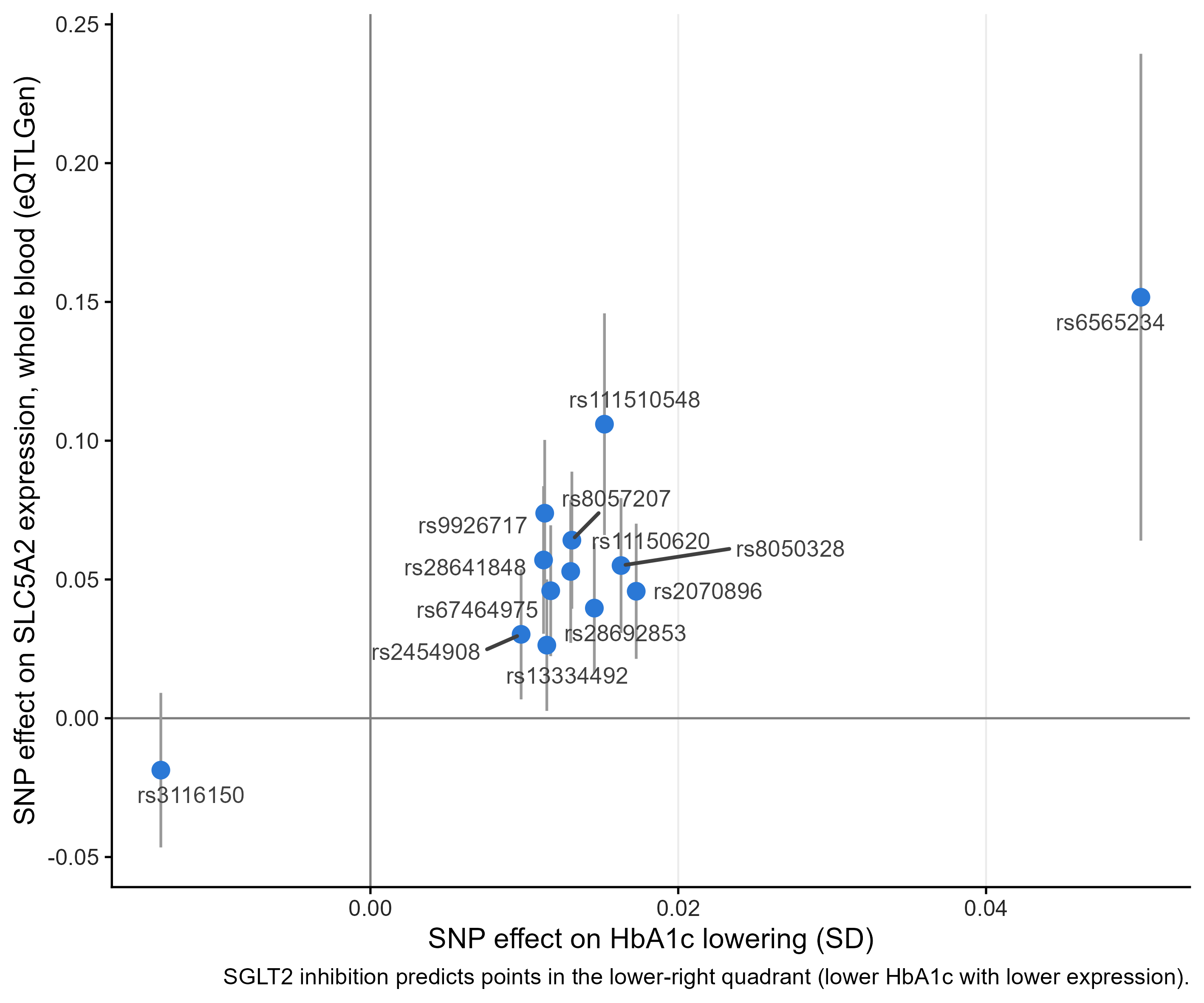

**Figure S6. Instrument effects on HbA1c and blood *SLC5A2* expression.** Effect of each instrument on HbA1c (x-axis, SD, oriented to HbA1c lowering) and on whole-blood *SLC5A2* expression in eQTLGen (y-axis), with 95% CIs. Under SGLT2 inhibition, HbA1c-lowering alleles would be expected to lower *SLC5A2* expression (lower-right quadrant). Data are given in Table S14.

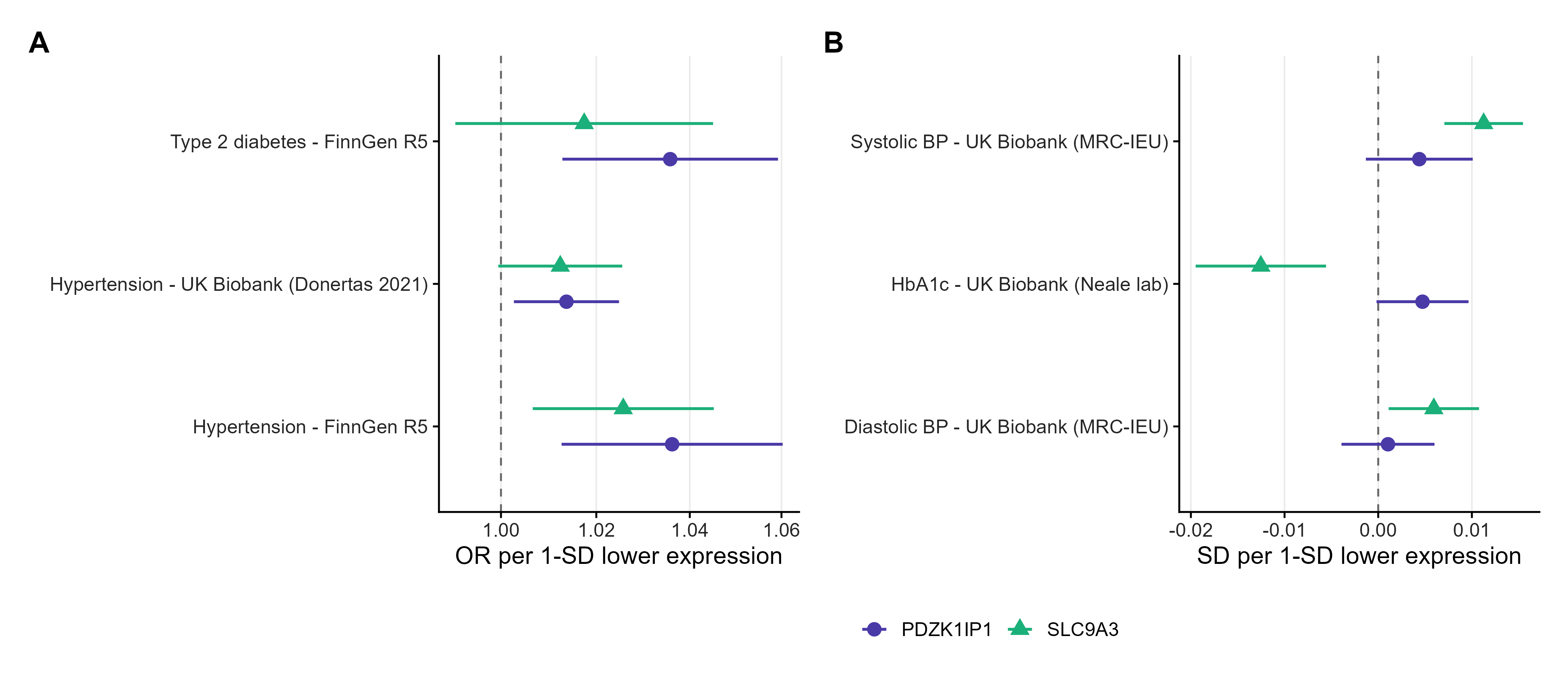

**Figure S7. Partner-gene expression-anchored MR.** Estimates per 1-SD lower blood expression of *PDZK1IP1* (MAP17) and *SLC9A3* (NHE3) for systolic BP, diastolic BP, hypertension (UK Biobank and FinnGen), type 2 diabetes and HbA1c, with 95% CIs. Data are given in Table S27.

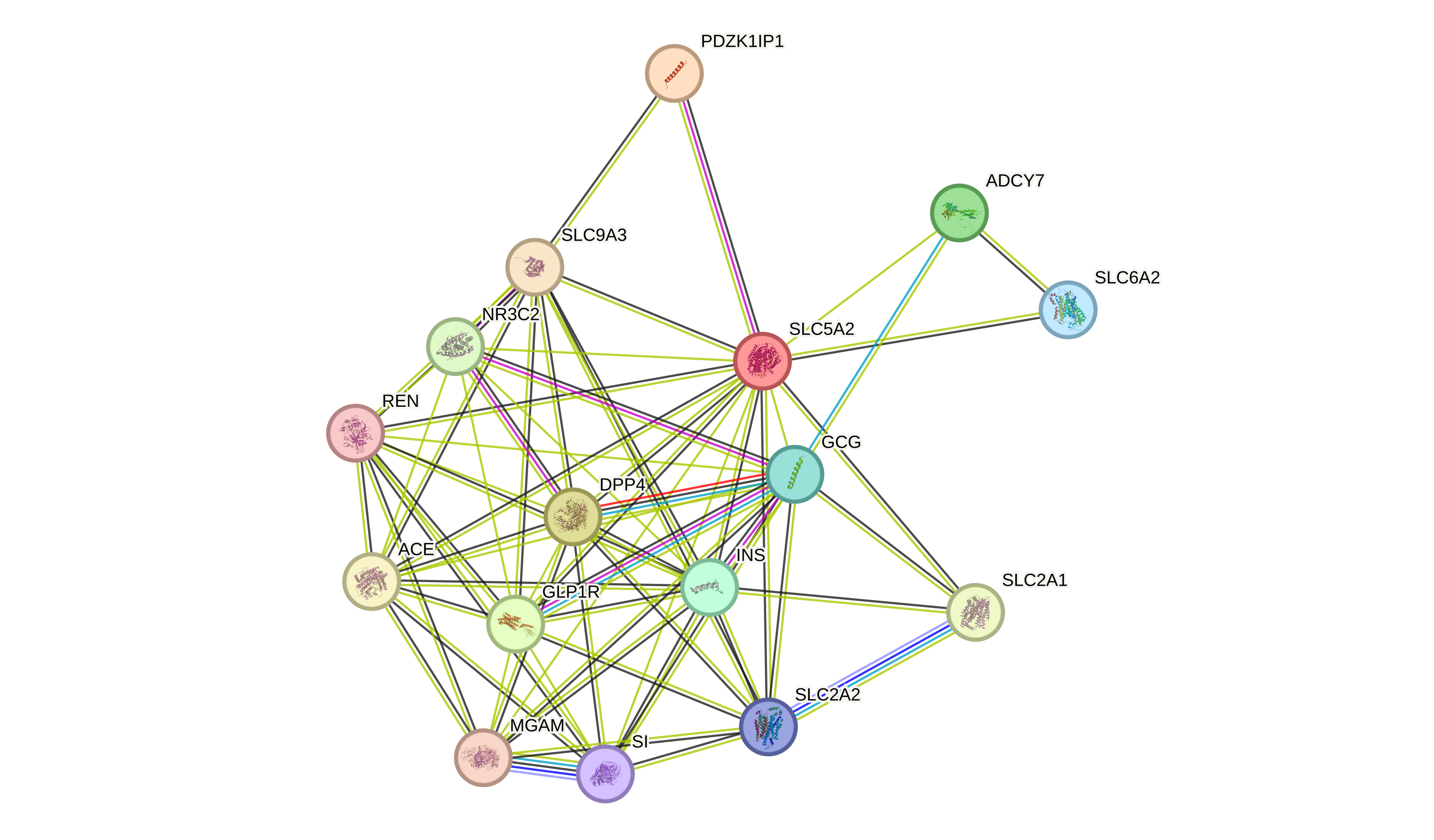

**Figure S8. SGLT2 protein interaction network (STRING v12).** STRING v12 network of *SLC5A2* (SGLT2) and its top 15 interaction partners (Homo sapiens; combined score ≥ 0.4). Data are given in Table S28.

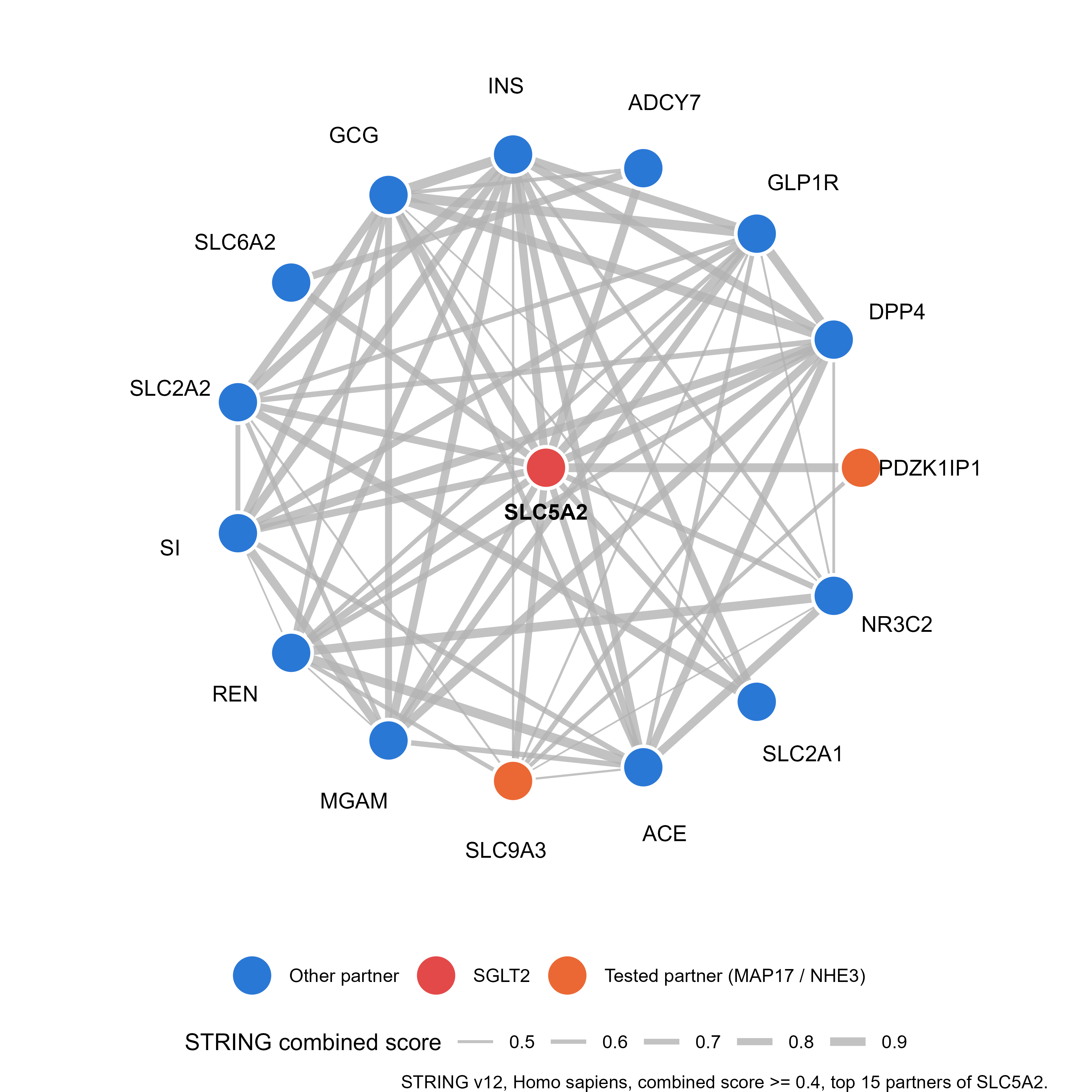

**Figure S9. SGLT2 interaction partners by evidence type.** Combined STRING score for each SGLT2 partner, with its experimental, curated-database and text-mining components. MAP17 (*PDZK1IP1*) was the only partner with experimental evidence. Data are given in Table S28.

### Supplementary Tables

**Table S1. Instrumental variables (*SLC5A2* cis-variants), oriented to HbA1c lowering**

| **Variant** | **Chr** | **Position (GRCh37)** | **EA** | **OA** | **EAF** | **β (HbA1c lowering)** | **SE** | **P** | **F** | **R²** |
| --- | --- | --- | --- | --- | --- | --- | --- | --- | --- | --- |
| rs2070896 | 16 | 31384554 | C | T | 0.375 | 0.017 | 2.45×10⁻³ | 1.7×10⁻¹² | 49.808 | 1.40×10⁻⁴ |
| rs11150620 | 16 | 31392189 | C | G | 0.302 | 0.013 | 2.54×10⁻³ | 2.9×10⁻⁷ | 26.320 | 7.13×10⁻⁵ |
| rs8050328 | 16 | 31404467 | G | T | 0.364 | 0.016 | 2.40×10⁻³ | 1.1×10⁻¹¹ | 46.152 | 1.23×10⁻⁴ |
| rs2454908 | 16 | 31411185 | T | C | 0.565 | 9.79×10⁻³ | 2.33×10⁻³ | 2.6×10⁻⁵ | 17.723 | 4.71×10⁻⁵ |
| rs116943658 | 16 | 31435366 | A | G | 0.330 | 0.013 | 2.45×10⁻³ | 3.0×10⁻⁷ | 26.244 | 6.99×10⁻⁵ |
| rs28641848 | 16 | 31455117 | T | C | 0.279 | 0.011 | 2.57×10⁻³ | 1.2×10⁻⁵ | 19.151 | 5.09×10⁻⁵ |
| rs9926717 | 16 | 31471378 | G | A | 0.284 | 0.011 | 2.56×10⁻³ | 9.6×10⁻⁶ | 19.588 | 5.22×10⁻⁵ |
| rs111510548 | 16 | 31476695 | C | T | 0.103 | 0.015 | 3.81×10⁻³ | 6.7×10⁻⁵ | 15.897 | 4.29×10⁻⁵ |
| rs3116150 | 16 | 31498021 | A | G | 0.241 | -0.014 | 2.69×10⁻³ | 4.2×10⁻⁷ | 25.619 | 6.78×10⁻⁵ |
| rs6565234 | 16 | 31515110 | C | T | 0.983 | 0.050 | 9.38×10⁻³ | 9.4×10⁻⁸ | 28.501 | 8.43×10⁻⁵ |
| rs8057207 | 16 | 31524580 | T | C | 0.362 | 0.013 | 2.39×10⁻³ | 4.5×10⁻⁸ | 29.900 | 7.92×10⁻⁵ |
| rs67464975 | 16 | 31544252 | T | C | 0.470 | 0.012 | 2.31×10⁻³ | 4.0×10⁻⁷ | 25.682 | 6.84×10⁻⁵ |
| rs28692853 | 16 | 31573030 | A | C | 0.507 | 0.015 | 2.31×10⁻³ | 2.8×10⁻¹⁰ | 39.827 | 1.06×10⁻⁴ |
| rs13334492 | 16 | 31617625 | A | G | 0.442 | 0.011 | 2.32×10⁻³ | 7.6×10⁻⁷ | 24.463 | 6.48×10⁻⁵ |

*Note:* β is oriented to HbA1c lowering (variant–HbA1c association multiplied by −1). F = β²/SE²; R² = 2f(1 − f)β². EA, effect allele; EAF, effect allele frequency; OA, other allele.

**Table S2. Data sources, sample sizes, units and conversions (unit audit)**

| **outcome key** | **GWAS ID** | **Trait** | **Source** | **Role** | **N** | **Scale as downloaded** | **analyzed scale** | **Conversion** | **Reported as** | **Cases** | **Controls** | **Ancestry** | **Unit (OpenGWAS)** | **UKB overlap with exposure** |
| --- | --- | --- | --- | --- | --- | --- | --- | --- | --- | --- | --- | --- | --- | --- |
| HbA1c (exposure) | ukb-d-30750_irnt | HbA1c (IRNT) | UK Biobank (Neale lab) | Exposure | 344182 | SD (inverse-rank normalised); effect allele coded | SD, multiplied by -1 | sign reversed -> per 1-SD lower HbA1c | per 1-SD lower HbA1c (~6.7 mmol/mol) |  |  |  |  |  |
| Hypertension (UKB) | ebi-a-GCST90038604 | Hypertension | UK Biobank (Dönertaş 2021) | Discovery | 484598 | Linear probability | log-odds | beta and SE divided by s(1-s) = 0.1962 | OR per 1-SD lower HbA1c | 129909 | 354689 |  |  | Complete (UK Biobank) |
| Systolic BP (UKB) | ukb-b-20175 | Systolic BP | UK Biobank (MRC-IEU) | Discovery | 436419 | SD | SD | none | SD (and approx. mmHg) per 1-SD lower HbA1c |  |  | European | SD | Complete (UK Biobank) |
| Diastolic BP (UKB) | ukb-b-7992 | Diastolic BP | UK Biobank (MRC-IEU) | Discovery | 436424 | SD | SD | none | SD (and approx. mmHg) per 1-SD lower HbA1c |  |  | European | SD | Complete (UK Biobank) |
| Hypertension (FinnGen) | finn-b-I9_HYPTENS | Hypertension | FinnGen R5 | Replication | 218754 | logOR | log-odds | none | OR per 1-SD lower HbA1c | 55917 | 162837 | European |  | None |
| Type 2 diabetes (FinnGen) | finn-b-E4_DM2 | Type 2 diabetes | FinnGen R5 | Positive control | 215654 | logOR | log-odds | none | OR per 1-SD lower HbA1c | 32469 | 183185 | European |  | None |

*Note:* UK Biobank hypertension β and SE were converted from the linear (0/1) scale to log odds by dividing by s(1 − s), with s = 0.268.

**Table S3. Harmonized SNP-exposure and SNP-outcome associations**

*This table (70 rows) is provided in Additional file 2 (Excel workbook), sheet "Table_S3".*

**Table S4. Instruments used per outcome (after harmonization)**

| **Outcome** | **Variants used** |
| --- | --- |
| Hypertension - UK Biobank (Dönertaş 2021) | 14 |
| Systolic BP - UK Biobank (MRC-IEU) | 14 |
| Diastolic BP - UK Biobank (MRC-IEU) | 14 |
| Hypertension - FinnGen R5 | 14 |
| Type 2 diabetes - FinnGen R5 | 14 |

**Table S5. Mendelian randomization estimates, all methods (incl. LD-corrected and clumped)**

| **Role** | **Outcome** | **Source** | **Method** | **No. of variants** | **β** | **SE** | **P** | **β scale** | **Estimate scale** | **Estimate** | **95% CI lower** | **95% CI upper** | **≈ mmHg** | **Overlap with HbA1c (exposure)** | **Bonferroni significant (primary analysis)** |
| --- | --- | --- | --- | --- | --- | --- | --- | --- | --- | --- | --- | --- | --- | --- | --- |
| Discovery | Hypertension | UK Biobank (Dönertaş 2021) | IVW (random effects) | 14 | 0.333 | 0.093 | 3.5×10⁻⁴ | log-odds | OR per 1-SD lower HbA1c | 1.396 | 1.162 | 1.676 |  | Complete (UK Biobank) | – |
| Discovery | Hypertension | UK Biobank (Dönertaş 2021) | IVW (fixed effects) | 14 | 0.333 | 0.093 | 3.5×10⁻⁴ | log-odds | OR per 1-SD lower HbA1c | 1.396 | 1.162 | 1.676 |  | Complete (UK Biobank) | – |
| Discovery | Hypertension | UK Biobank (Dönertaş 2021) | MR-Egger | 14 | 0.158 | 0.377 | 0.683 | log-odds | OR per 1-SD lower HbA1c | 1.171 | 0.559 | 2.454 |  | Complete (UK Biobank) | – |
| Discovery | Hypertension | UK Biobank (Dönertaş 2021) | Weighted median | 14 | 0.318 | 0.126 | 0.012 | log-odds | OR per 1-SD lower HbA1c | 1.374 | 1.073 | 1.759 |  | Complete (UK Biobank) | – |
| Discovery | Hypertension | UK Biobank (Dönertaş 2021) | Simple mode | 14 | 0.265 | 0.196 | 0.200 | log-odds | OR per 1-SD lower HbA1c | 1.303 | 0.887 | 1.915 |  | Complete (UK Biobank) | – |
| Discovery | Hypertension | UK Biobank (Dönertaş 2021) | Weighted mode | 14 | 0.270 | 0.187 | 0.171 | log-odds | OR per 1-SD lower HbA1c | 1.310 | 0.909 | 1.889 |  | Complete (UK Biobank) | – |
| Discovery | Hypertension | UK Biobank (Dönertaş 2021) | IVW (LD-corrected; primary) | 13 | 0.349 | 0.176 | 0.047 | log-odds | OR per 1-SD lower HbA1c | 1.417 | 1.004 | 1.999 |  | Complete (UK Biobank) | No |
| Discovery | Hypertension | UK Biobank (Dönertaş 2021) | MR-Egger (LD-corrected) | 13 | 0.313 | 0.296 | 0.290 | log-odds | OR per 1-SD lower HbA1c | 1.368 | 0.766 | 2.443 |  | Complete (UK Biobank) | – |
| Discovery | Hypertension | UK Biobank (Dönertaş 2021) | IVW (clumped r² < 0.1) | 3 | 0.320 | 0.180 | 0.077 | log-odds | OR per 1-SD lower HbA1c | 1.377 | 0.966 | 1.961 |  | Complete (UK Biobank) | – |
| Discovery | Hypertension | UK Biobank (Dönertaş 2021) | IVW (clumped r² < 0.01) | 1 | 0.252 | 0.262 | 0.334 | log-odds | OR per 1-SD lower HbA1c | 1.287 | 0.771 | 2.149 |  | Complete (UK Biobank) | – |
| Discovery | Hypertension | UK Biobank (Dönertaş 2021) | IVW (clumped r² < 0.001) | 1 | 0.252 | 0.262 | 0.334 | log-odds | OR per 1-SD lower HbA1c | 1.287 | 0.771 | 2.149 |  | Complete (UK Biobank) | – |
| Discovery | Systolic BP | UK Biobank (MRC-IEU) | IVW (random effects) | 14 | 0.534 | 0.058 | 3.7×10⁻²⁰ | SD | SD per 1-SD lower HbA1c | 0.534 | 0.420 | 0.648 | 10.42 (8.20, 12.64) | Complete (UK Biobank) | – |
| Discovery | Systolic BP | UK Biobank (MRC-IEU) | IVW (fixed effects) | 14 | 0.534 | 0.045 | 7.1×10⁻³² | SD | SD per 1-SD lower HbA1c | 0.534 | 0.445 | 0.623 | 10.42 (8.68, 12.16) | Complete (UK Biobank) | – |
| Discovery | Systolic BP | UK Biobank (MRC-IEU) | MR-Egger | 14 | -0.195 | 0.182 | 0.306 | SD | SD per 1-SD lower HbA1c | -0.195 | -0.551 | 0.162 | -3.79 (-10.75, 3.16) | Complete (UK Biobank) | – |
| Discovery | Systolic BP | UK Biobank (MRC-IEU) | Weighted median | 14 | 0.522 | 0.072 | 2.8×10⁻¹³ | SD | SD per 1-SD lower HbA1c | 0.522 | 0.382 | 0.663 | 10.19 (7.45, 12.92) | Complete (UK Biobank) | – |
| Discovery | Systolic BP | UK Biobank (MRC-IEU) | Simple mode | 14 | 0.566 | 0.107 | 1.4×10⁻⁴ | SD | SD per 1-SD lower HbA1c | 0.566 | 0.357 | 0.775 | 11.04 (6.96, 15.12) | Complete (UK Biobank) | – |
| Discovery | Systolic BP | UK Biobank (MRC-IEU) | Weighted mode | 14 | 0.520 | 0.095 | 1.1×10⁻⁴ | SD | SD per 1-SD lower HbA1c | 0.520 | 0.334 | 0.707 | 10.14 (6.51, 13.78) | Complete (UK Biobank) | – |
| Discovery | Systolic BP | UK Biobank (MRC-IEU) | IVW (LD-corrected; primary) | 13 | 0.419 | 0.117 | 3.3×10⁻⁴ | SD | SD per 1-SD lower HbA1c | 0.419 | 0.190 | 0.648 | 8.17 (3.71, 12.63) | Complete (UK Biobank) | Yes |
| Discovery | Systolic BP | UK Biobank (MRC-IEU) | MR-Egger (LD-corrected) | 13 | 0.068 | 0.146 | 0.644 | SD | SD per 1-SD lower HbA1c | 0.068 | -0.219 | 0.354 | 1.32 (-4.27, 6.90) | Complete (UK Biobank) | – |
| Discovery | Systolic BP | UK Biobank (MRC-IEU) | IVW (clumped r² < 0.1) | 3 | 0.498 | 0.088 | 1.5×10⁻⁸ | SD | SD per 1-SD lower HbA1c | 0.498 | 0.326 | 0.671 | 9.71 (6.35, 13.08) | Complete (UK Biobank) | – |
| Discovery | Systolic BP | UK Biobank (MRC-IEU) | IVW (clumped r² < 0.01) | 1 | 0.449 | 0.128 | 4.5×10⁻⁴ | SD | SD per 1-SD lower HbA1c | 0.449 | 0.198 | 0.700 | 8.75 (3.86, 13.64) | Complete (UK Biobank) | – |
| Discovery | Systolic BP | UK Biobank (MRC-IEU) | IVW (clumped r² < 0.001) | 1 | 0.449 | 0.128 | 4.5×10⁻⁴ | SD | SD per 1-SD lower HbA1c | 0.449 | 0.198 | 0.700 | 8.75 (3.86, 13.64) | Complete (UK Biobank) | – |
| Discovery | Diastolic BP | UK Biobank (MRC-IEU) | IVW (random effects) | 14 | 0.337 | 0.052 | 7.1×10⁻¹¹ | SD | SD per 1-SD lower HbA1c | 0.337 | 0.236 | 0.439 | 3.58 (2.50, 4.65) | Complete (UK Biobank) | – |
| Discovery | Diastolic BP | UK Biobank (MRC-IEU) | IVW (fixed effects) | 14 | 0.337 | 0.045 | 1.0×10⁻¹³ | SD | SD per 1-SD lower HbA1c | 0.337 | 0.249 | 0.426 | 3.58 (2.63, 4.52) | Complete (UK Biobank) | – |
| Discovery | Diastolic BP | UK Biobank (MRC-IEU) | MR-Egger | 14 | -0.238 | 0.182 | 0.215 | SD | SD per 1-SD lower HbA1c | -0.238 | -0.594 | 0.118 | -2.52 (-6.29, 1.25) | Complete (UK Biobank) | – |
| Discovery | Diastolic BP | UK Biobank (MRC-IEU) | Weighted median | 14 | 0.377 | 0.064 | 3.1×10⁻⁹ | SD | SD per 1-SD lower HbA1c | 0.377 | 0.252 | 0.502 | 4.00 (2.68, 5.32) | Complete (UK Biobank) | – |
| Discovery | Diastolic BP | UK Biobank (MRC-IEU) | Simple mode | 14 | 0.406 | 0.093 | 7.8×10⁻⁴ | SD | SD per 1-SD lower HbA1c | 0.406 | 0.223 | 0.589 | 4.30 (2.37, 6.24) | Complete (UK Biobank) | – |
| Discovery | Diastolic BP | UK Biobank (MRC-IEU) | Weighted mode | 14 | 0.377 | 0.088 | 9.2×10⁻⁴ | SD | SD per 1-SD lower HbA1c | 0.377 | 0.204 | 0.551 | 4.00 (2.16, 5.84) | Complete (UK Biobank) | – |
| Discovery | Diastolic BP | UK Biobank (MRC-IEU) | IVW (LD-corrected; primary) | 13 | 0.265 | 0.086 | 0.002 | SD | SD per 1-SD lower HbA1c | 0.265 | 0.098 | 0.433 | 2.81 (1.03, 4.59) | Complete (UK Biobank) | Yes |
| Discovery | Diastolic BP | UK Biobank (MRC-IEU) | MR-Egger (LD-corrected) | 13 | 0.060 | 0.139 | 0.666 | SD | SD per 1-SD lower HbA1c | 0.060 | -0.213 | 0.333 | 0.64 (-2.26, 3.53) | Complete (UK Biobank) | – |
| Discovery | Diastolic BP | UK Biobank (MRC-IEU) | IVW (clumped r² < 0.1) | 3 | 0.314 | 0.088 | 3.5×10⁻⁴ | SD | SD per 1-SD lower HbA1c | 0.314 | 0.142 | 0.486 | 3.33 (1.50, 5.15) | Complete (UK Biobank) | – |
| Discovery | Diastolic BP | UK Biobank (MRC-IEU) | IVW (clumped r² < 0.01) | 1 | 0.338 | 0.128 | 0.008 | SD | SD per 1-SD lower HbA1c | 0.338 | 0.088 | 0.589 | 3.59 (0.93, 6.24) | Complete (UK Biobank) | – |
| Discovery | Diastolic BP | UK Biobank (MRC-IEU) | IVW (clumped r² < 0.001) | 1 | 0.338 | 0.128 | 0.008 | SD | SD per 1-SD lower HbA1c | 0.338 | 0.088 | 0.589 | 3.59 (0.93, 6.24) | Complete (UK Biobank) | – |
| Replication | Hypertension | FinnGen R5 | IVW (random effects) | 14 | 0.334 | 0.205 | 0.104 | log-odds | OR per 1-SD lower HbA1c | 1.397 | 0.934 | 2.088 |  | None | – |
| Replication | Hypertension | FinnGen R5 | IVW (fixed effects) | 14 | 0.334 | 0.205 | 0.104 | log-odds | OR per 1-SD lower HbA1c | 1.397 | 0.934 | 2.088 |  | None | – |
| Replication | Hypertension | FinnGen R5 | MR-Egger | 14 | 0.807 | 0.937 | 0.406 | log-odds | OR per 1-SD lower HbA1c | 2.240 | 0.357 | 14.059 |  | None | – |
| Replication | Hypertension | FinnGen R5 | Weighted median | 14 | 0.262 | 0.269 | 0.330 | log-odds | OR per 1-SD lower HbA1c | 1.300 | 0.767 | 2.202 |  | None | – |
| Replication | Hypertension | FinnGen R5 | Simple mode | 14 | 0.262 | 0.434 | 0.556 | log-odds | OR per 1-SD lower HbA1c | 1.300 | 0.555 | 3.043 |  | None | – |
| Replication | Hypertension | FinnGen R5 | Weighted mode | 14 | 0.237 | 0.362 | 0.524 | log-odds | OR per 1-SD lower HbA1c | 1.267 | 0.624 | 2.574 |  | None | – |
| Replication | Hypertension | FinnGen R5 | IVW (LD-corrected; primary) | 13 | 0.187 | 0.369 | 0.612 | log-odds | OR per 1-SD lower HbA1c | 1.206 | 0.585 | 2.486 |  | None | – |
| Replication | Hypertension | FinnGen R5 | MR-Egger (LD-corrected) | 13 | -0.367 | 0.615 | 0.551 | log-odds | OR per 1-SD lower HbA1c | 0.693 | 0.207 | 2.315 |  | None | – |
| Replication | Hypertension | FinnGen R5 | IVW (clumped r² < 0.1) | 3 | 0.121 | 0.385 | 0.752 | log-odds | OR per 1-SD lower HbA1c | 1.129 | 0.531 | 2.402 |  | None | – |
| Replication | Hypertension | FinnGen R5 | IVW (clumped r² < 0.01) | 1 | 0.116 | 0.544 | 0.832 | log-odds | OR per 1-SD lower HbA1c | 1.123 | 0.386 | 3.263 |  | None | – |
| Replication | Hypertension | FinnGen R5 | IVW (clumped r² < 0.001) | 1 | 0.116 | 0.544 | 0.832 | log-odds | OR per 1-SD lower HbA1c | 1.123 | 0.386 | 3.263 |  | None | – |
| Positive control | Type 2 diabetes | FinnGen R5 | IVW (random effects) | 14 | -1.293 | 0.234 | 3.2×10⁻⁸ | log-odds | OR per 1-SD lower HbA1c | 0.274 | 0.174 | 0.434 |  | None | – |
| Positive control | Type 2 diabetes | FinnGen R5 | IVW (fixed effects) | 14 | -1.293 | 0.234 | 3.2×10⁻⁸ | log-odds | OR per 1-SD lower HbA1c | 0.274 | 0.174 | 0.434 |  | None | – |
| Positive control | Type 2 diabetes | FinnGen R5 | MR-Egger | 14 | 0.178 | 1.067 | 0.870 | log-odds | OR per 1-SD lower HbA1c | 1.195 | 0.148 | 9.682 |  | None | – |
| Positive control | Type 2 diabetes | FinnGen R5 | Weighted median | 14 | -1.125 | 0.315 | 3.5×10⁻⁴ | log-odds | OR per 1-SD lower HbA1c | 0.325 | 0.175 | 0.602 |  | None | – |
| Positive control | Type 2 diabetes | FinnGen R5 | Simple mode | 14 | -1.055 | 0.527 | 0.067 | log-odds | OR per 1-SD lower HbA1c | 0.348 | 0.124 | 0.979 |  | None | – |
| Positive control | Type 2 diabetes | FinnGen R5 | Weighted mode | 14 | -1.074 | 0.437 | 0.029 | log-odds | OR per 1-SD lower HbA1c | 0.342 | 0.145 | 0.805 |  | None | – |
| Positive control | Type 2 diabetes | FinnGen R5 | IVW (LD-corrected; primary) | 13 | -0.443 | 0.421 | 0.292 | log-odds | OR per 1-SD lower HbA1c | 0.642 | 0.281 | 1.464 |  | None | – |
| Positive control | Type 2 diabetes | FinnGen R5 | MR-Egger (LD-corrected) | 13 | 0.595 | 0.700 | 0.395 | log-odds | OR per 1-SD lower HbA1c | 1.814 | 0.460 | 7.154 |  | None | – |
| Positive control | Type 2 diabetes | FinnGen R5 | IVW (clumped r² < 0.1) | 3 | -1.224 | 0.439 | 0.005 | log-odds | OR per 1-SD lower HbA1c | 0.294 | 0.124 | 0.695 |  | None | – |
| Positive control | Type 2 diabetes | FinnGen R5 | IVW (clumped r² < 0.01) | 1 | -1.413 | 0.620 | 0.023 | log-odds | OR per 1-SD lower HbA1c | 0.243 | 0.072 | 0.820 |  | None | – |
| Positive control | Type 2 diabetes | FinnGen R5 | IVW (clumped r² < 0.001) | 1 | -1.413 | 0.620 | 0.023 | log-odds | OR per 1-SD lower HbA1c | 0.243 | 0.072 | 0.820 |  | None | – |
| Meta-analysis | Hypertension | UK Biobank + FinnGen R5 (fixed effect) | IVW (LD-corrected; primary) | 2 cohorts | 0.319 | 0.159 | 0.044 | log-odds | OR per 1-SD lower HbA1c | 1.376 | 1.008 | 1.877 |  | Partial (UK Biobank only) | – |
| Meta-analysis | Hypertension | UK Biobank + FinnGen R5 (fixed effect) | IVW (conventional) | 2 cohorts | 0.334 | 0.085 | 8.7×10⁻⁵ | log-odds | OR per 1-SD lower HbA1c | 1.396 | 1.182 | 1.649 |  | Partial (UK Biobank only) | – |

*Note:* All estimates are per 1-SD genetically lower HbA1c. Binary outcomes are odds ratios; BP is in SD units, with approximate mmHg using SDs of 19.5 mmHg (SBP) and 10.6 mmHg (DBP). The primary analysis was IVW for correlated instruments (LD-corrected; 13 variants; rs6565234 absent from the LD reference panel); all other methods are sensitivity analyses. The Bonferroni threshold (P < 0.017, 0.05/3) applies to the primary estimates for the three primary outcomes only (– = not applicable). Pooled rows: fixed-effect inverse-variance meta-analysis of the UK Biobank and FinnGen hypertension estimates (LD-corrected: Cochran’s Q = 0.16, P = 0.69, I² = 0%; conventional: Q < 0.01, P = 1.00, I² = 0%).

**Table S6. Heterogeneity (Cochran's Q) and instrument precision (I²GX)**

| **Outcome** | **Method** | **Q** | **df** | **Q P** | **I²GX** |
| --- | --- | --- | --- | --- | --- |
| Hypertension - UK Biobank (Dönertaş 2021) | MR Egger | 4.169 | 12 | 0.980 | 0.476 |
| Hypertension - UK Biobank (Dönertaş 2021) | Inverse variance weighted | 4.399 | 13 | 0.986 | 0.476 |
| Systolic BP - UK Biobank (MRC-IEU) | MR Egger | 4.112 | 12 | 0.981 | 0.476 |
| Systolic BP - UK Biobank (MRC-IEU) | Inverse variance weighted | 21.220 | 13 | 0.069 | 0.476 |
| Diastolic BP - UK Biobank (MRC-IEU) | MR Egger | 6.216 | 12 | 0.905 | 0.476 |
| Diastolic BP - UK Biobank (MRC-IEU) | Inverse variance weighted | 16.927 | 13 | 0.203 | 0.476 |
| Hypertension - FinnGen R5 | MR Egger | 3.616 | 12 | 0.989 | 0.476 |
| Hypertension - FinnGen R5 | Inverse variance weighted | 3.883 | 13 | 0.992 | 0.476 |
| Type 2 diabetes - FinnGen R5 | MR Egger | 6.399 | 12 | 0.895 | 0.476 |
| Type 2 diabetes - FinnGen R5 | Inverse variance weighted | 8.395 | 13 | 0.817 | 0.476 |

*Note:* I²GX < 0.9 indicates dilution bias in MR-Egger.

**Table S7. Horizontal pleiotropy: MR-Egger intercept**

| **Outcome** | **Egger intercept** | **SE** | **P** |
| --- | --- | --- | --- |
| Hypertension - UK Biobank (Dönertaş 2021) | 2.47×10⁻³ | 5.16×10⁻³ | 0.640 |
| Systolic BP - UK Biobank (MRC-IEU) | 0.010 | 2.49×10⁻³ | 0.001 |
| Diastolic BP - UK Biobank (MRC-IEU) | 8.13×10⁻³ | 2.48×10⁻³ | 0.007 |
| Hypertension - FinnGen R5 | -6.55×10⁻³ | 0.013 | 0.615 |
| Type 2 diabetes - FinnGen R5 | -0.020 | 0.014 | 0.183 |

**Table S8. Steiger directionality test**

| **Outcome** | **R² exposure** | **R² outcome** | **Correct direction** | **Steiger P** |
| --- | --- | --- | --- | --- |
| Hypertension - UK Biobank (Dönertaş 2021) | 1.15×10⁻³ | 2.38×10⁻⁵ | Yes | 1.1×10⁻³⁸ |
| Systolic BP - UK Biobank (MRC-IEU) | 1.15×10⁻³ | 3.65×10⁻⁴ | Yes | 9.1×10⁻¹¹ |
| Diastolic BP - UK Biobank (MRC-IEU) | 1.15×10⁻³ | 1.66×10⁻⁴ | Yes | 3.0×10⁻²⁰ |
| Hypertension - FinnGen R5 | 1.15×10⁻³ | 4.20×10⁻⁵ | Yes | 1.2×10⁻²³ |
| Type 2 diabetes - FinnGen R5 | 1.15×10⁻³ | 3.20×10⁻⁴ | Yes | 5.8×10⁻⁹ |

**Table S9. Leave-one-out analysis (IVW)**

*This table (75 rows) is provided in Additional file 2 (Excel workbook), sheet "Table_S9".*

**Table S10. Single-SNP (Wald ratio) estimates**

*This table (80 rows) is provided in Additional file 2 (Excel workbook), sheet "Table_S10".*

**Table S11. Colocalization (coloc.abf), ±500 kb and ±100 kb**

| **Window** | **Trait 1** | **Trait 2** | **No. of variants** | **PP.H0** | **PP.H1** | **PP.H2** | **PP.H3** | **PP.H4** | **Top variant** | **Top variant PP** | **95% credible set size** | **Instruments in credible set** |
| --- | --- | --- | --- | --- | --- | --- | --- | --- | --- | --- | --- | --- |
| ±500 kb | *SLC5A2* expression (eQTLGen) | HbA1c | 2036 | <0.001 | <0.001 | <0.001 | 0.997 | 0.002 | rs8050328 | 0.281 | 15 | rs8050328;rs2070896 |
| ±500 kb | HbA1c | Hypertension (UKB) | 1924 | <0.001 | 0.534 | <0.001 | 0.305 | 0.161 | rs61320757 | 0.113 | 21 |  |
| ±500 kb | HbA1c | SBP (UKB) | 1873 | <0.001 | 0.075 | <0.001 | 0.895 | 0.030 | rs2070896 | 0.247 | 15 | rs2070896;rs8050328 |
| ±500 kb | HbA1c | DBP (UKB) | 1873 | <0.001 | <0.001 | <0.001 | 0.133 | 0.867 | rs8062719 | 0.173 | 14 |  |
| ±500 kb | HbA1c | Hypertension (FinnGen) | 1995 | <0.001 | 0.904 | <0.001 | 0.089 | 0.007 | rs2070896 | 0.085 | 29 | rs2070896;rs8050328 |
| ±500 kb | *SLC5A2* expression (eQTLGen) | Hypertension (UKB) | 1803 | <0.001 | 0.651 | <0.001 | 0.345 | 0.004 | rs6565236 | 0.252 | 10 |  |
| ±500 kb | *SLC5A2* expression (eQTLGen) | SBP (UKB) | 1858 | <0.001 | 0.066 | <0.001 | 0.791 | 0.143 | rs6565236 | 0.221 | 14 | rs8057207 |
| ±500 kb | *SLC5A2* expression (eQTLGen) | DBP (UKB) | 1858 | <0.001 | <0.001 | <0.001 | 1.000 | <0.001 | rs8062719 | 0.098 | 46 |  |
| ±500 kb | *SLC5A2* expression (eQTLGen) | Hypertension (FinnGen) | 2073 | <0.001 | 0.904 | <0.001 | 0.090 | 0.005 | rs6565236 | 0.221 | 10 |  |
| ±100 kb | *SLC5A2* expression (eQTLGen) | HbA1c | 486 | <0.001 | <0.001 | <0.001 | 0.992 | 0.007 | rs8050328 | 0.336 | 12 | rs8050328 |
| ±100 kb | HbA1c | Hypertension (UKB) | 463 | <0.001 | 0.991 | <0.001 | 0.006 | 0.004 | rs28675289 | 0.225 | 17 | rs8050328;rs28692853 |
| ±100 kb | HbA1c | SBP (UKB) | 475 | <0.001 | 0.397 | <0.001 | 0.155 | 0.448 | rs8050328 | 0.244 | 13 | rs8050328 |
| ±100 kb | HbA1c | DBP (UKB) | 475 | <0.001 | 0.934 | <0.001 | 0.008 | 0.058 | rs8050328 | 0.176 | 13 | rs8050328 |
| ±100 kb | HbA1c | Hypertension (FinnGen) | 468 | <0.001 | 0.985 | <0.001 | 0.009 | 0.006 | rs28675289 | 0.264 | 14 | rs8050328 |
| ±100 kb | *SLC5A2* expression (eQTLGen) | Hypertension (UKB) | 450 | <0.001 | 0.989 | <0.001 | 0.004 | 0.006 | rs6565236 | 0.253 | 10 |  |
| ±100 kb | *SLC5A2* expression (eQTLGen) | SBP (UKB) | 471 | <0.001 | 0.281 | <0.001 | 0.109 | 0.609 | rs6565236 | 0.221 | 14 | rs8057207 |
| ±100 kb | *SLC5A2* expression (eQTLGen) | DBP (UKB) | 471 | <0.001 | 0.967 | <0.001 | 0.008 | 0.025 | rs6565236 | 0.200 | 11 |  |
| ±100 kb | *SLC5A2* expression (eQTLGen) | Hypertension (FinnGen) | 480 | <0.001 | 0.983 | <0.001 | 0.011 | 0.006 | rs6565236 | 0.221 | 10 |  |

*Note:* rs8050500 was excluded before colocalization as a probable genotyping artifact. PP.H3, distinct causal variants; PP.H4, shared causal variant.

**Table S12. Colocalization prior (p12) sensitivity**

*This table (90 rows) is provided in Additional file 2 (Excel workbook), sheet "Table_S12".*

**Table S13. Colocalization allowing multiple causal variants (coloc.susie, 1000 Genomes EUR LD)**

| **Window** | **Trait 1** | **Trait 2** | **Variants in LD panel** | **Credible sets (trait 1)** | **Credible sets (trait 2)** | **Credible-set pairs** | **Max PP.H4** | **PP.H3 at max** | **Lead (trait 1)** | **Lead (trait 2)** | **Note** |
| --- | --- | --- | --- | --- | --- | --- | --- | --- | --- | --- | --- |
| ±500 kb | *SLC5A2* expression (eQTLGen) | HbA1c | 300 | 1.000 | 5.000 | 5 | 0.278 | 0.720 | rs6565236 | rs9935222 |  |
| ±500 kb | HbA1c | Hypertension (UKB) | 300 | 5.000 | 1.000 | 5 | 0.011 | 0.292 | rs1232538 | rs9972727 |  |
| ±500 kb | HbA1c | SBP (UKB) | 300 | 5.000 | 0 |  |  |  |  |  | No credible set in >=1 trait (no independent signal detected); rely on coloc.abf |
| ±500 kb | HbA1c | DBP (UKB) | 300 | 5.000 | 0 |  |  |  |  |  | No credible set in >=1 trait (no independent signal detected); rely on coloc.abf |
| ±500 kb | HbA1c | Hypertension (FinnGen) | 300 | 5.000 | 0 |  |  |  |  |  | No credible set in >=1 trait (no independent signal detected); rely on coloc.abf |
| ±500 kb | *SLC5A2* expression (eQTLGen) | Hypertension (UKB) | 300 | 1.000 | 1.000 | 1 | 0.005 | 0.823 | rs6565236 | rs9972727 |  |
| ±500 kb | *SLC5A2* expression (eQTLGen) | SBP (UKB) | 300 | 1.000 | 0 |  |  |  |  |  | No credible set in >=1 trait (no independent signal detected); rely on coloc.abf |
| ±500 kb | *SLC5A2* expression (eQTLGen) | DBP (UKB) | 300 | 1.000 | 0 |  |  |  |  |  | No credible set in >=1 trait (no independent signal detected); rely on coloc.abf |
| ±500 kb | *SLC5A2* expression (eQTLGen) | Hypertension (FinnGen) | 300 | 1.000 | 0 |  |  |  |  |  | No credible set in >=1 trait (no independent signal detected); rely on coloc.abf |
| ±100 kb | *SLC5A2* expression (eQTLGen) | HbA1c | 300 | 1.000 | 5.000 | 5 | 0.175 | 0.825 | rs6565236 | rs9935222 |  |
| ±100 kb | HbA1c | Hypertension (UKB) | 300 | 5.000 | 0 |  |  |  |  |  | No credible set in >=1 trait (no independent signal detected); rely on coloc.abf |
| ±100 kb | HbA1c | SBP (UKB) | 300 | 5.000 | 0 |  |  |  |  |  | No credible set in >=1 trait (no independent signal detected); rely on coloc.abf |
| ±100 kb | HbA1c | DBP (UKB) | 300 | 5.000 | 0 |  |  |  |  |  | No credible set in >=1 trait (no independent signal detected); rely on coloc.abf |
| ±100 kb | HbA1c | Hypertension (FinnGen) | 300 | 5.000 | 0 |  |  |  |  |  | No credible set in >=1 trait (no independent signal detected); rely on coloc.abf |
| ±100 kb | *SLC5A2* expression (eQTLGen) | Hypertension (UKB) | 300 | 1.000 | 0 |  |  |  |  |  | No credible set in >=1 trait (no independent signal detected); rely on coloc.abf |
| ±100 kb | *SLC5A2* expression (eQTLGen) | SBP (UKB) | 300 | 1.000 | 0 |  |  |  |  |  | No credible set in >=1 trait (no independent signal detected); rely on coloc.abf |
| ±100 kb | *SLC5A2* expression (eQTLGen) | DBP (UKB) | 300 | 1.000 | 0 |  |  |  |  |  | No credible set in >=1 trait (no independent signal detected); rely on coloc.abf |
| ±100 kb | *SLC5A2* expression (eQTLGen) | Hypertension (FinnGen) | 300 | 1.000 | 0 |  |  |  |  |  | No credible set in >=1 trait (no independent signal detected); rely on coloc.abf |

**Table S14. Instrument direction: HbA1c lowering vs *SLC5A2* expression (eQTLGen)**

| **Variant** | **EA** | **β (HbA1c lowering)** | **SE (HbA1c)** | **β (SLC5A2 expression)** | **SE (eQTL)** | **P (eQTL)** | **HbA1c-lowering allele →** |
| --- | --- | --- | --- | --- | --- | --- | --- |
| rs11150620 | C | 0.013 | 2.54×10⁻³ | 0.053 | 0.013 | 5.6×10⁻⁵ | higher *SLC5A2* |
| rs111510548 | C | 0.015 | 3.81×10⁻³ | 0.106 | 0.020 | 2.0×10⁻⁷ | higher *SLC5A2* |
| rs13334492 | A | 0.011 | 2.32×10⁻³ | 0.026 | 0.012 | 0.029 | higher *SLC5A2* |
| rs2070896 | C | 0.017 | 2.45×10⁻³ | 0.046 | 0.012 | 2.3×10⁻⁴ | higher *SLC5A2* |
| rs2454908 | T | 9.79×10⁻³ | 2.33×10⁻³ | 0.030 | 0.012 | 0.011 | higher *SLC5A2* |
| rs28641848 | T | 0.011 | 2.57×10⁻³ | 0.057 | 0.014 | 2.6×10⁻⁵ | higher *SLC5A2* |
| rs28692853 | A | 0.015 | 2.31×10⁻³ | 0.040 | 0.012 | 8.7×10⁻⁴ | higher *SLC5A2* |
| rs3116150 | A | -0.014 | 2.69×10⁻³ | -0.019 | 0.014 | 0.188 | higher *SLC5A2* |
| rs6565234 | C | 0.050 | 9.38×10⁻³ | 0.152 | 0.045 | 7.0×10⁻⁴ | higher *SLC5A2* |
| rs67464975 | T | 0.012 | 2.31×10⁻³ | 0.046 | 0.012 | 1.3×10⁻⁴ | higher *SLC5A2* |
| rs8050328 | G | 0.016 | 2.40×10⁻³ | 0.055 | 0.012 | 9.0×10⁻⁶ | higher *SLC5A2* |
| rs8057207 | T | 0.013 | 2.39×10⁻³ | 0.064 | 0.013 | 3.6×10⁻⁷ | higher *SLC5A2* |
| rs9926717 | G | 0.011 | 2.56×10⁻³ | 0.074 | 0.013 | 4.2×10⁻⁸ | higher *SLC5A2* |

**Table S15. Cross-check: reproduction of the original analysis vs corrected analysis**

| **outcome key** | **original IVW beta** | **original IVW p** | **original nsnp** | **Reproduced β** | **Reproduced P** | **No. of variants** | **corrected IVW beta per SD lower HbA1c** | **corrected scale** | **corrected p** | **Sign flipped** | **Interpretation** |
| --- | --- | --- | --- | --- | --- | --- | --- | --- | --- | --- | --- |
| Diastolic BP (UKB) | -0.394 | 7.3×10⁻¹⁶ | 12 | -0.337 | 7.1×10⁻¹¹ | 14 | 0.337 | SD | 7.1×10⁻¹¹ | Yes | Original estimate was per 1-SD higher HbA1c; corrected direction reverses the conclusion |
| Hypertension (UKB) | -0.061 | 8.1×10⁻⁴ | 14 | -0.065 | 3.5×10⁻⁴ | 14 | 0.333 | log-odds | 3.5×10⁻⁴ | Yes | Original estimate was per 1-SD higher HbA1c; corrected direction reverses the conclusion |
| Systolic BP (UKB) | -0.590 | 1.7×10⁻³³ | 12 | -0.534 | 3.7×10⁻²⁰ | 14 | 0.534 | SD | 3.7×10⁻²⁰ | Yes | Original estimate was per 1-SD higher HbA1c; corrected direction reverses the conclusion |

**Table S16. Cross-check: manual estimators vs TwoSampleMR and leave-one-out bracketing**

| **Outcome** | **No. of variants** | **IVW TwoSampleMR** | **IVW manual** | **IVW se TwoSampleMR** | **IVW se manual MRE** | **Egger TwoSampleMR** | **Egger manual** | **WM TwoSampleMR** | **WM manual** | **LOO min** | **LOO max** | **LOO brackets full** | **IVW agree** |
| --- | --- | --- | --- | --- | --- | --- | --- | --- | --- | --- | --- | --- | --- |
| Hypertension - UK Biobank (Dönertaş 2021) | 14 | 0.333 | 0.333 | 0.093 | 0.093 | 0.158 | 0.158 | 0.318 | 0.318 | 0.309 | 0.351 | Yes | Yes |
| Systolic BP - UK Biobank (MRC-IEU) | 14 | 0.534 | 0.534 | 0.058 | 0.058 | -0.195 | -0.195 | 0.522 | 0.522 | 0.518 | 0.586 | Yes | Yes |
| Diastolic BP - UK Biobank (MRC-IEU) | 14 | 0.337 | 0.337 | 0.052 | 0.052 | -0.238 | -0.238 | 0.377 | 0.377 | 0.324 | 0.382 | Yes | Yes |
| Hypertension - FinnGen R5 | 14 | 0.334 | 0.334 | 0.205 | 0.205 | 0.807 | 0.807 | 0.262 | 0.262 | 0.290 | 0.373 | Yes | Yes |
| Type 2 diabetes - FinnGen R5 | 14 | -1.293 | -1.293 | 0.234 | 0.234 | 0.178 | 0.178 | -1.125 | -1.125 | -1.377 | -1.219 | Yes | Yes |

**Table S17. Pairwise LD (r, 1000 Genomes EUR) among instruments, aligned to effect alleles**

| **Variant** | **rs2070896** | **rs11150620** | **rs8050328** | **rs2454908** | **rs116943658** | **rs28641848** | **rs9926717** | **rs111510548** | **rs3116150** | **rs8057207** | **rs67464975** | **rs28692853** | **rs13334492** |
| --- | --- | --- | --- | --- | --- | --- | --- | --- | --- | --- | --- | --- | --- |
| rs2070896 | 1.000 | 0.794 | 0.873 | 0.616 | 0.769 | 0.684 | 0.616 | 0.294 | -0.139 | 0.433 | 0.355 | 0.251 | 0.122 |
| rs11150620 | 0.794 | 1.000 | 0.813 | 0.577 | 0.726 | 0.598 | 0.517 | 0.408 | -0.087 | 0.315 | 0.300 | 0.210 | 0.259 |
| rs8050328 | 0.873 | 0.813 | 1.000 | 0.683 | 0.862 | 0.763 | 0.675 | 0.302 | -0.131 | 0.450 | 0.374 | 0.262 | 0.136 |
| rs2454908 | 0.616 | 0.577 | 0.683 | 1.000 | 0.637 | 0.564 | 0.484 | 0.228 | -0.234 | 0.389 | 0.528 | 0.394 | 0.324 |
| rs116943658 | 0.769 | 0.726 | 0.862 | 0.637 | 1.000 | 0.867 | 0.785 | 0.375 | -0.081 | 0.536 | 0.508 | 0.380 | 0.247 |
| rs28641848 | 0.684 | 0.598 | 0.763 | 0.564 | 0.867 | 1.000 | 0.877 | 0.387 | -0.245 | 0.627 | 0.590 | 0.480 | 0.319 |
| rs9926717 | 0.616 | 0.517 | 0.675 | 0.484 | 0.785 | 0.877 | 1.000 | 0.455 | -0.254 | 0.705 | 0.650 | 0.532 | 0.340 |
| rs111510548 | 0.294 | 0.408 | 0.302 | 0.228 | 0.375 | 0.387 | 0.455 | 1.000 | -0.161 | 0.380 | 0.328 | 0.274 | 0.321 |
| rs3116150 | -0.139 | -0.087 | -0.131 | -0.234 | -0.081 | -0.245 | -0.254 | -0.161 | 1.000 | -0.352 | -0.418 | -0.428 | -0.408 |
| rs8057207 | 0.433 | 0.315 | 0.450 | 0.389 | 0.536 | 0.627 | 0.705 | 0.380 | -0.352 | 1.000 | 0.795 | 0.596 | 0.434 |
| rs67464975 | 0.355 | 0.300 | 0.374 | 0.528 | 0.508 | 0.590 | 0.650 | 0.328 | -0.418 | 0.795 | 1.000 | 0.795 | 0.672 |
| rs28692853 | 0.251 | 0.210 | 0.262 | 0.394 | 0.380 | 0.480 | 0.532 | 0.274 | -0.428 | 0.596 | 0.795 | 1.000 | 0.874 |
| rs13334492 | 0.122 | 0.259 | 0.136 | 0.324 | 0.247 | 0.319 | 0.340 | 0.321 | -0.408 | 0.434 | 0.672 | 0.874 | 1.000 |

*Note:* Values are correlation coefficients (r), not r², from the 1000 Genomes Phase 3 European panel.

**Table S18. Candidate blood pressure GWAS in OpenGWAS considered for replication outside UK Biobank**

| **GWAS ID** | **Trait** | **First author** | **Ancestry** | **N** | **Year** | **PMID** | **Includes UK Biobank** | **Reason not used** |
| --- | --- | --- | --- | --- | --- | --- | --- | --- |
| ebi-a-GCST90000066 | Systolic blood pressure | Surendran P | European | 810865 | 2020 | 33230300 | Yes | Includes UK Biobank |
| ebi-a-GCST90000063 | Diastolic blood pressure | Surendran P | European | 810865 | 2020 | 33230300 | Yes | Includes UK Biobank |
| ebi-a-GCST90000062 | Systolic blood pressure | Surendran P | European | 810865 | 2020 | 33230300 | Yes | Includes UK Biobank |
| ebi-a-GCST90000059 | Diastolic blood pressure | Surendran P | European | 810865 | 2020 | 33230300 | Yes | Includes UK Biobank |
| ieu-b-38 | Systolic blood pressure | Evangelou E | European | 757601 | 2018 | 30224653 | Yes | Includes UK Biobank (ICBP + UK Biobank) |
| ieu-b-39 | Diastolic blood pressure | Evangelou E | European | 757601 | 2018 | 30224653 | Yes | Includes UK Biobank (ICBP + UK Biobank) |
| ebi-a-GCST90029010 | Diastolic blood pressure | Loh PR | European | 490469 | 2018 | 29892013 | Yes | UK Biobank only |
| ebi-a-GCST90029011 | Systolic blood pressure | Loh PR | European | 469767 | 2018 | 29892013 | Yes | UK Biobank only |
| ebi-a-GCST90025981 | Diastolic blood pressure | Barton AR | European | 422713 | 2021 | 34226706 | Yes | UK Biobank only |
| ebi-a-GCST90025968 | Systolic blood pressure | Barton AR | European | 422713 | 2021 | 34226706 | Yes | UK Biobank only |
| ebi-a-GCST90014017 | Diastolic blood pressure automated reading (UKB data field 4079) | Mbatchou J | European | 385801 | 2021 | 34017140 | Yes | UK Biobank only |
| ebi-a-GCST90014018 | Systolic blood pressure automated reading (UKB data field 4080) | Mbatchou J | European | 385798 | 2021 | 34017140 | Yes | UK Biobank only |
| ebi-a-GCST90018952 | Diastolic blood pressure | Sakaue S | European | 340162 | 2021 | 34594039 | Yes | UK Biobank + FinnGen |
| ebi-a-GCST90018972 | Systolic blood pressure | Sakaue S | European | 340159 | 2021 | 34594039 | Yes | UK Biobank + FinnGen |
| ebi-a-GCST90018732 | Diastolic blood pressure | Sakaue S | East Asian | 145515 | 2021 | 34594039 | No | East Asian ancestry (BioBank Japan) |
| ebi-a-GCST90018752 | Systolic blood pressure | Sakaue S | East Asian | 145505 | 2021 | 34594039 | No | East Asian ancestry (BioBank Japan) |
| ieu-b-5075 | Systolic blood pressure | Sakaue S | East Asian | 145505 | 2021 | 34594039 | No | East Asian ancestry (BioBank Japan) |
| bbj-a-17 | Diastolic blood pressure | Ishigaki K | East Asian | 136615 | 2019 | 29403010 | No | East Asian ancestry (BioBank Japan) |
| bbj-a-52 | Systolic blood pressure | Ishigaki K | East Asian | 136597 | 2019 | 29403010 | No | East Asian ancestry (BioBank Japan) |
| ieu-b-4818 | Systolic blood pressure | Howe LJ | European | 97656 | 2022 |  | Yes | Includes UK Biobank siblings; small (population estimate) |
| ieu-b-4817 | Systolic blood pressure | Howe LJ | European | 38434 | 2022 |  | Yes | Includes UK Biobank siblings; small (sibling estimate) |
| ebi-a-GCST008029 | Diastolic blood pressure | Wojcik GL | Hispanic or Latin American | 21549 | 2019 | 31217584 | No | Hispanic/Latino or unspecified ancestry; small |
| ebi-a-GCST008044 | Systolic blood pressure | Wojcik GL | Not reported | 782 | 2019 | 31217584 | No | Hispanic/Latino or unspecified ancestry; small |

*Note:* All European datasets include UK Biobank participants; datasets without UK Biobank were of East Asian or Hispanic/Latino ancestry or small. Inclusion of UK Biobank was determined from the source publications.

**Table S19. Expression-anchored instruments: *SLC5A2* cis-eQTLs (eQTLGen whole blood) and instrument sets**

| **Variant** | **Position (GRCh37)** | **EA** | **OA** | **EAF** | **β (expression)** | **SE** | **P** | **F** | **Instrument set** |
| --- | --- | --- | --- | --- | --- | --- | --- | --- | --- |
| rs6565236 | 31517648 | T | A | 0.249 | 0.084 | 0.014 | 9.9×10⁻¹⁰ | 37.353 | Lead cis-eQTL (SMR); Clumped r² < 0.1, P<5e-8; Clumped r² < 0.1, P<1e-5; LD-corrected set |

**Table S20. Expression-anchored MR: per 1-SD lower *SLC5A2* expression (inhibition-like) on BP, hypertension, type 2 diabetes and HbA1c**

| **Role** | **Outcome** | **Source** | **β scale** | **Instrument set** | **Method** | **No. of variants** | **β** | **SE** | **P** | **Estimate** | **95% CI lower** | **95% CI upper** | **Estimate scale** | **≈ mmHg** | **consistent with BP lowering** |
| --- | --- | --- | --- | --- | --- | --- | --- | --- | --- | --- | --- | --- | --- | --- | --- |
| Discovery | Hypertension | UK Biobank (Dönertaş 2021) | log-odds | Lead cis-eQTL (SMR) | Wald ratio (SMR test) | 1 | -0.086 | 0.058 | 0.139 | 0.918 | 0.819 | 1.028 | OR per 1-SD lower *SLC5A2* expression |  | Yes |
| Discovery | Hypertension | UK Biobank (Dönertaş 2021) | log-odds | Clumped r² < 0.1, P<5e-8 | Wald ratio (SMR test) | 1 | -0.086 | 0.058 | 0.139 | 0.918 | 0.819 | 1.028 | OR per 1-SD lower *SLC5A2* expression |  | Yes |
| Discovery | Hypertension | UK Biobank (Dönertaş 2021) | log-odds | Clumped r² < 0.1, P<1e-5 | Wald ratio (SMR test) | 1 | -0.086 | 0.058 | 0.139 | 0.918 | 0.819 | 1.028 | OR per 1-SD lower *SLC5A2* expression |  | Yes |
| Discovery | Systolic BP | UK Biobank (MRC-IEU) | SD | Lead cis-eQTL (SMR) | Wald ratio (SMR test) | 1 | -0.105 | 0.032 | 0.001 | -0.105 | -0.168 | -0.041 | SD per 1-SD lower *SLC5A2* expression | -2.04 (-3.28, -0.80) | Yes |
| Discovery | Systolic BP | UK Biobank (MRC-IEU) | SD | Clumped r² < 0.1, P<5e-8 | Wald ratio (SMR test) | 1 | -0.105 | 0.032 | 0.001 | -0.105 | -0.168 | -0.041 | SD per 1-SD lower *SLC5A2* expression | -2.04 (-3.28, -0.80) | Yes |
| Discovery | Systolic BP | UK Biobank (MRC-IEU) | SD | Clumped r² < 0.1, P<1e-5 | Wald ratio (SMR test) | 1 | -0.105 | 0.032 | 0.001 | -0.105 | -0.168 | -0.041 | SD per 1-SD lower *SLC5A2* expression | -2.04 (-3.28, -0.80) | Yes |
| Discovery | Diastolic BP | UK Biobank (MRC-IEU) | SD | Lead cis-eQTL (SMR) | Wald ratio (SMR test) | 1 | -0.064 | 0.029 | 0.030 | -0.064 | -0.121 | -6.18×10⁻³ | SD per 1-SD lower *SLC5A2* expression | -0.68 (-1.29, -0.07) | Yes |
| Discovery | Diastolic BP | UK Biobank (MRC-IEU) | SD | Clumped r² < 0.1, P<5e-8 | Wald ratio (SMR test) | 1 | -0.064 | 0.029 | 0.030 | -0.064 | -0.121 | -6.18×10⁻³ | SD per 1-SD lower *SLC5A2* expression | -0.68 (-1.29, -0.07) | Yes |
| Discovery | Diastolic BP | UK Biobank (MRC-IEU) | SD | Clumped r² < 0.1, P<1e-5 | Wald ratio (SMR test) | 1 | -0.064 | 0.029 | 0.030 | -0.064 | -0.121 | -6.18×10⁻³ | SD per 1-SD lower *SLC5A2* expression | -0.68 (-1.29, -0.07) | Yes |
| Replication | Hypertension | FinnGen R5 | log-odds | Lead cis-eQTL (SMR) | Wald ratio (SMR test) | 1 | -0.070 | 0.124 | 0.572 | 0.932 | 0.731 | 1.189 | OR per 1-SD lower *SLC5A2* expression |  | Yes |
| Replication | Hypertension | FinnGen R5 | log-odds | Clumped r² < 0.1, P<5e-8 | Wald ratio (SMR test) | 1 | -0.070 | 0.124 | 0.572 | 0.932 | 0.731 | 1.189 | OR per 1-SD lower *SLC5A2* expression |  | Yes |
| Replication | Hypertension | FinnGen R5 | log-odds | Clumped r² < 0.1, P<1e-5 | Wald ratio (SMR test) | 1 | -0.070 | 0.124 | 0.572 | 0.932 | 0.731 | 1.189 | OR per 1-SD lower *SLC5A2* expression |  | Yes |
| Positive control | Type 2 diabetes | FinnGen R5 | log-odds | Lead cis-eQTL (SMR) | Wald ratio (SMR test) | 1 | 0.345 | 0.151 | 0.023 | 1.412 | 1.050 | 1.900 | OR per 1-SD lower *SLC5A2* expression |  |  |
| Positive control | Type 2 diabetes | FinnGen R5 | log-odds | Clumped r² < 0.1, P<5e-8 | Wald ratio (SMR test) | 1 | 0.345 | 0.151 | 0.023 | 1.412 | 1.050 | 1.900 | OR per 1-SD lower *SLC5A2* expression |  |  |
| Positive control | Type 2 diabetes | FinnGen R5 | log-odds | Clumped r² < 0.1, P<1e-5 | Wald ratio (SMR test) | 1 | 0.345 | 0.151 | 0.023 | 1.412 | 1.050 | 1.900 | OR per 1-SD lower *SLC5A2* expression |  |  |
| Instrument check | HbA1c | UK Biobank (Neale lab) | SD | Lead cis-eQTL (SMR) | Wald ratio (SMR test) | 1 | 0.129 | 0.037 | 5.0×10⁻⁴ | 0.129 | 0.056 | 0.202 | SD per 1-SD lower *SLC5A2* expression |  |  |
| Instrument check | HbA1c | UK Biobank (Neale lab) | SD | Clumped r² < 0.1, P<5e-8 | Wald ratio (SMR test) | 1 | 0.129 | 0.037 | 5.0×10⁻⁴ | 0.129 | 0.056 | 0.202 | SD per 1-SD lower *SLC5A2* expression |  |  |
| Instrument check | HbA1c | UK Biobank (Neale lab) | SD | Clumped r² < 0.1, P<1e-5 | Wald ratio (SMR test) | 1 | 0.129 | 0.037 | 5.0×10⁻⁴ | 0.129 | 0.056 | 0.202 | SD per 1-SD lower *SLC5A2* expression |  |  |

*Note:* Estimates are per 1-SD lower blood SLC5A2 expression (inhibition-like), from the Wald ratio (SMR test) for rs6565236.

**Table S21. Kidney cortex and whole-blood eQTL look-up of the HbA1c instruments (GTEx v8), aligned to the HbA1c-lowering allele**

| **Variant** | **Ref** | **Alt** | **Tissue** | **NES (alt)** | **t (alt)** | **P** | **MAF** | **Hom ref** | **Het** | **Hom alt** | **HbA1c-lowering allele** | **nes HbA1c lowering allele** | **t (HbA1c-lowering allele)** | **HbA1c-lowering allele →** |
| --- | --- | --- | --- | --- | --- | --- | --- | --- | --- | --- | --- | --- | --- | --- |
| rs11150620 | G | C | Kidney_Cortex | -0.255 | -2.131 | 0.038 | 0.247 | 41 | 28 | 4 | C | -0.255 | -2.131 | lower *SLC5A2* |
| rs11150620 | G | C | Whole_Blood | 0.069 | 1.349 | 0.178 | 0.278 | 352 | 263 | 55 | C | 0.069 | 1.349 | higher *SLC5A2* |
| rs111510548 | T | C | Kidney_Cortex | 6.95×10⁻³ | 0.034 | 0.973 | 0.075 | 62 | 11 | 0 | C | 6.95×10⁻³ | 0.034 | higher *SLC5A2* |
| rs111510548 | T | C | Whole_Blood | 0.074 | 0.945 | 0.345 | 0.089 | 559 | 103 | 8 | C | 0.074 | 0.945 | higher *SLC5A2* |
| rs116943658 | G | A | Kidney_Cortex | -0.267 | -2.800 | 0.007 | 0.329 | 33 | 32 | 8 | A | -0.267 | -2.800 | lower *SLC5A2* |
| rs116943658 | G | A | Whole_Blood | 0.047 | 0.966 | 0.334 | 0.300 | 331 | 276 | 63 | A | 0.047 | 0.966 | higher *SLC5A2* |
| rs13334492 | G | A | Kidney_Cortex | -0.046 | -0.479 | 0.634 | 0.356 | 30 | 34 | 9 | A | -0.046 | -0.479 | lower *SLC5A2* |
| rs13334492 | G | A | Whole_Blood | 0.049 | 1.071 | 0.285 | 0.420 | 231 | 315 | 124 | A | 0.049 | 1.071 | higher *SLC5A2* |
| rs2070896 | T | C | Kidney_Cortex | -0.250 | -2.499 | 0.016 | 0.411 | 24 | 38 | 11 | C | -0.250 | -2.499 | lower *SLC5A2* |
| rs2070896 | T | C | Whole_Blood | 0.052 | 1.121 | 0.263 | 0.372 | 266 | 310 | 94 | C | 0.052 | 1.121 | higher *SLC5A2* |
| rs2454908 | C | T | Kidney_Cortex | -0.214 | -2.047 | 0.046 | 0.459 | 14 | 39 | 20 | T | -0.214 | -2.047 | lower *SLC5A2* |
| rs2454908 | C | T | Whole_Blood | 0.031 | 0.654 | 0.513 | 0.440 | 132 | 326 | 212 | T | 0.031 | 0.654 | higher *SLC5A2* |
| rs28641848 | C | T | Kidney_Cortex | -0.233 | -2.245 | 0.029 | 0.301 | 35 | 32 | 6 | T | -0.233 | -2.245 | lower *SLC5A2* |
| rs28641848 | C | T | Whole_Blood | 0.081 | 1.607 | 0.109 | 0.265 | 364 | 257 | 49 | T | 0.081 | 1.607 | higher *SLC5A2* |
| rs28692853 | C | A | Kidney_Cortex | -0.027 | -0.272 | 0.787 | 0.459 | 21 | 37 | 15 | A | -0.027 | -0.272 | lower *SLC5A2* |
| rs28692853 | C | A | Whole_Blood | 0.047 | 1.026 | 0.305 | 0.464 | 200 | 318 | 152 | A | 0.047 | 1.026 | higher *SLC5A2* |
| rs3116150 | G | A | Kidney_Cortex | -0.134 | -1.047 | 0.300 | 0.240 | 40 | 31 | 2 | G | 0.134 | 1.047 | higher *SLC5A2* |
| rs3116150 | G | A | Whole_Blood | 2.62×10⁻³ | 0.047 | 0.963 | 0.225 | 404 | 230 | 36 | G | -2.62×10⁻³ | -0.047 | lower *SLC5A2* |
| rs6565234 | T | C | Kidney_Cortex | 0.066 | 0.190 | 0.850 | 0.021 | 0 | 3 | 70 | C | 0.066 | 0.190 | higher *SLC5A2* |
| rs6565234 | T | C | Whole_Blood | 0.068 | 0.422 | 0.673 | 0.021 | 0 | 28 | 642 | C | 0.068 | 0.422 | higher *SLC5A2* |
| rs6565236 | A | T | Kidney_Cortex | -0.162 | -1.690 | 0.098 | 0.288 | 39 | 26 | 8 |  |  |  |  |
| rs6565236 | A | T | Whole_Blood | 0.075 | 1.499 | 0.134 | 0.269 | 362 | 255 | 53 |  |  |  |  |
| rs67464975 | C | T | Kidney_Cortex | -0.048 | -0.452 | 0.654 | 0.404 | 26 | 35 | 12 | T | -0.048 | -0.452 | lower *SLC5A2* |
| rs67464975 | C | T | Whole_Blood | 0.086 | 1.818 | 0.070 | 0.410 | 230 | 330 | 110 | T | 0.086 | 1.818 | higher *SLC5A2* |
| rs8050328 | T | G | Kidney_Cortex | -0.324 | -3.157 | 0.003 | 0.377 | 26 | 39 | 8 | G | -0.324 | -3.157 | lower *SLC5A2* |
| rs8050328 | T | G | Whole_Blood | 0.060 | 1.255 | 0.210 | 0.366 | 266 | 317 | 87 | G | 0.060 | 1.255 | higher *SLC5A2* |
| rs8057207 | C | T | Kidney_Cortex | -0.086 | -0.837 | 0.407 | 0.329 | 33 | 32 | 8 | T | -0.086 | -0.837 | lower *SLC5A2* |
| rs8057207 | C | T | Whole_Blood | 0.052 | 1.059 | 0.290 | 0.334 | 290 | 313 | 67 | T | 0.052 | 1.059 | higher *SLC5A2* |
| rs9926717 | A | G | Kidney_Cortex | -0.159 | -1.459 | 0.151 | 0.342 | 33 | 30 | 10 | G | -0.159 | -1.459 | lower *SLC5A2* |
| rs9926717 | A | G | Whole_Blood | 0.045 | 0.924 | 0.356 | 0.317 | 325 | 265 | 80 | G | 0.045 | 0.924 | higher *SLC5A2* |

**Table S22. *SLC5A2* median expression across GTEx v8 tissues**

| **Tissue** | **Median** | **Unit** |
| --- | --- | --- |
| Kidney_Cortex | 36.005 | TPM |
| Kidney_Medulla | 25.330 | TPM |
| Testis | 16.033 | TPM |
| Brain_Cerebellar_Hemisphere | 1.074 | TPM |
| Brain_Cerebellum | 0.980 | TPM |
| Small_Intestine_Terminal_Ileum | 0.740 | TPM |
| Cervix_Endocervix | 0.690 | TPM |
| Lung | 0.672 | TPM |
| Fallopian_Tube | 0.620 | TPM |
| Colon_Sigmoid | 0.571 | TPM |
| Pituitary | 0.544 | TPM |
| Cervix_Ectocervix | 0.515 | TPM |
| Uterus | 0.515 | TPM |
| Artery_Tibial | 0.400 | TPM |
| Colon_Transverse | 0.399 | TPM |
| Thyroid | 0.396 | TPM |
| Artery_Aorta | 0.322 | TPM |
| Ovary | 0.317 | TPM |
| Prostate | 0.315 | TPM |
| Artery_Coronary | 0.304 | TPM |
| Stomach | 0.296 | TPM |
| Vagina | 0.292 | TPM |
| Bladder | 0.290 | TPM |
| Esophagus_Gastroesophageal_Junction | 0.280 | TPM |
| Pancreas | 0.278 | TPM |
| Skin_Sun_Exposed_Lower_leg | 0.270 | TPM |
| Brain_Hypothalamus | 0.269 | TPM |
| Spleen | 0.253 | TPM |
| Skin_Not_Sun_Exposed_Suprapubic | 0.226 | TPM |
| Esophagus_Muscularis | 0.207 | TPM |
| Nerve_Tibial | 0.185 | TPM |
| Breast_Mammary_Tissue | 0.165 | TPM |
| Brain_Cortex | 0.151 | TPM |
| Brain_Anterior_cingulate_cortex_BA24 | 0.148 | TPM |
| Whole_Blood | 0.142 | TPM |
| Brain_Frontal_Cortex_BA9 | 0.131 | TPM |
| Minor_Salivary_Gland | 0.119 | TPM |
| Brain_Nucleus_accumbens_basal_ganglia | 0.113 | TPM |
| Brain_Amygdala | 0.112 | TPM |
| Adipose_Subcutaneous | 0.109 | TPM |
| Adipose_Visceral_Omentum | 0.101 | TPM |
| Brain_Hippocampus | 0.097 | TPM |
| Liver | 0.094 | TPM |
| Esophagus_Mucosa | 0.089 | TPM |
| Brain_Substantia_nigra | 0.081 | TPM |
| Brain_Spinal_cord_cervical_c-1 | 0.079 | TPM |
| Cells_Cultured_fibroblasts | 0.065 | TPM |
| Brain_Caudate_basal_ganglia | 0.063 | TPM |
| Brain_Putamen_basal_ganglia | 0.049 | TPM |
| Heart_Atrial_Appendage | 0.040 | TPM |
| Adrenal_Gland | 0.035 | TPM |
| Muscle_Skeletal | 0.025 | TPM |
| Heart_Left_Ventricle | 0.023 | TPM |
| Cells_EBV-transformed_lymphocytes | 0.023 | TPM |

**Table S23. Neighboring-gene eQTL look-up (eQTLGen): HbA1c instruments and blood *SLC5A2* eQTL lead, aligned to the reference allele**

*This table (350 rows) is provided in Additional file 2 (Excel workbook), sheet "Table_S23".*

**Table S24. Neighboring-gene summary and colocalization (PP.H3/PP.H4) with HbA1c, BP and hypertension (±100 kb of *SLC5A2*)**

| **Gene** | **Instruments tested** | **Min P (instruments)** | **Instruments P < 5×10⁻⁸** | **Direction (HbA1c-lowering allele)** | **P (rs6565236)** | **β (rs6565236)** | **PP.H4 DBP** | **PP.H4 SLC5A2 eQTL** | **PP.H4 HbA1c** | **PP.H4 HTN FinnGen** | **PP.H4 HTN UKB** | **PP.H4 SBP** |
| --- | --- | --- | --- | --- | --- | --- | --- | --- | --- | --- | --- | --- |
| AHSP | 13 | 1.8×10⁻¹⁶ | 4 | 7 up / 2 down | 5.1×10⁻¹¹ | -0.090 | 0.003 | <0.001 | <0.001 | 0.006 | 0.003 | 0.002 |
| *ARMC5* | 13 | 1.7×10⁻⁶⁰ | 12 | 12 up / 0 down | 4.8×10⁻⁵⁸ | -0.219 | 0.025 | 0.960 | <0.001 | 0.006 | 0.006 | 0.534 |
| *BCKDK* | 13 | 4.1×10⁻³⁶ | 8 | 0 up / 11 down | 2.1×10⁻³³ | 0.165 | 0.012 | 0.970 | <0.001 | 0.005 | 0.005 | 0.303 |
| *C16orf58* | 13 | 4.1×10⁻¹¹ | 4 | 11 up / 0 down | 4.8×10⁻¹⁵ | -0.108 | 0.019 | 0.981 | <0.001 | 0.006 | 0.004 | 0.387 |
| C16orf98 | 13 | 0.003 | 0 | 0 up / 1 down | 0.228 | -0.017 |  |  |  |  |  |  |
| FUS | 13 | 0.024 | 0 | 1 up / 0 down | 0.315 | -0.014 |  |  |  |  |  |  |
| HSD3B7 | 13 | 9.7×10⁻¹⁰ | 4 | 0 up / 9 down | 1.7×10⁻⁸ | 0.077 | 0.028 | 0.654 | 0.318 | 0.006 | 0.004 | 0.292 |
| *ITGAD* | 13 | 8.0×10⁻¹⁵⁰ | 8 | 3 up / 7 down | 8.1×10⁻¹⁰⁰ | 0.287 | 0.002 | <0.001 | <0.001 | 0.007 | 0.010 | 0.002 |
| ITGAM | 13 | 4.0×10⁻⁹ | 2 | 0 up / 11 down | 1.0×10⁻⁶ | 0.067 | 0.040 | 0.148 | 0.266 | 0.007 | 0.003 | 0.112 |
| *ITGAX* | 13 | 2.4×10⁻¹⁷² | 11 | 0 up / 12 down | 1.5×10⁻¹⁴⁷ | 0.348 | 0.048 | 0.003 | <0.001 | 0.008 | 0.002 | 0.114 |
| KAT8 | 13 | 0.005 | 0 | 0 up / 5 down | 0.235 | 0.016 |  |  |  |  |  |  |
| PRSS36 | 13 | 0.030 | 0 | 0 up / 1 down | 0.393 | -0.012 |  |  |  |  |  |  |
| PRSS53 | 13 | 0.001 | 0 | 0 up / 7 down | 0.003 | 0.040 |  |  |  |  |  |  |
| PRSS8 | 13 | 0.087 | 0 | n.s. | 0.859 | -2.45×10⁻³ |  |  |  |  |  |  |
| PYCARD | 13 | 0.146 | 0 | n.s. | 0.275 | -0.015 |  |  |  |  |  |  |
| SETD1A | 13 | 9.6×10⁻⁴ | 0 | 7 up / 0 down | 0.012 | -0.035 |  |  |  |  |  |  |
| *SLC5A2* | 13 | 4.2×10⁻⁸ | 1 | 12 up / 0 down | 9.9×10⁻¹⁰ | -0.084 | 0.025 |  | 0.007 | 0.006 | 0.006 | 0.609 |
| STX1B | 13 | 0.078 | 0 | n.s. | 0.187 | 0.018 |  |  |  |  |  |  |
| STX4 | 13 | 7.8×10⁻¹⁹ | 7 | 12 up / 0 down | 6.7×10⁻¹⁷ | -0.115 | 0.043 | 0.139 | <0.001 | 0.008 | 0.003 | 0.120 |
| *TGFB1I1* | 13 | 1.8×10⁻²⁶ | 10 | 12 up / 0 down | 3.9×10⁻²⁵ | -0.142 | 0.018 | 0.961 | 0.002 | 0.006 | 0.006 | 0.442 |
| VKORC1 | 13 | 0.001 | 0 | 0 up / 7 down | 0.002 | 0.043 |  |  |  |  |  |  |
| ZNF267 | 13 | 0.294 | 0 | n.s. | 0.991 | -1.60×10⁻⁴ |  |  |  |  |  |  |
| ZNF646 | 13 | 0.046 | 0 | 1 up / 0 down | 0.088 | -0.023 |  |  |  |  |  |  |
| ZNF668 | 13 | 1.9×10⁻²¹ | 8 | 0 up / 9 down | 1.2×10⁻¹³ | 0.102 | 0.009 | 0.615 | <0.001 | 0.009 | 0.004 | 0.070 |
| ZNF720 | 13 | 2.6×10⁻⁷ | 0 | 0 up / 4 down | 0.202 | 0.018 | 0.003 | <0.001 | <0.001 | 0.007 | 0.006 | 0.016 |

**Table S25. Effect of genetically lower HbA1c (*SLC5A2* instruments) on glucose and red-cell traits**

| **Key** | **Trait** | **Method** | **No. of variants** | **β** | **SE** | **P** | **Q P** | **95% CI lower** | **95% CI upper** |
| --- | --- | --- | --- | --- | --- | --- | --- | --- | --- |
| glucose | Glucose (random) | IVW | 14 | -0.325 | 0.054 | 2.3×10⁻⁹ | 0.971 | -0.432 | -0.218 |
| glucose | Glucose (random) | MR-Egger | 14 | -0.509 | 0.217 | 0.037 | 0.971 | -0.934 | -0.084 |
| glucose | Glucose (random) | Weighted median | 14 | -0.309 | 0.072 | 1.7×10⁻⁵ | 0.971 | -0.451 | -0.168 |
| glucose | Glucose (random) | IVW (LD-corrected) | 13 | -0.260 | 0.103 | 0.011 | 0.971 | -0.461 | -0.059 |
| hgb | Hemoglobin concentration | IVW | 14 | -0.053 | 0.041 | 0.197 | 0.988 | -0.135 | 0.028 |
| hgb | Hemoglobin concentration | MR-Egger | 14 | 0.088 | 0.165 | 0.606 | 0.988 | -0.236 | 0.411 |
| hgb | Hemoglobin concentration | Weighted median | 14 | -0.015 | 0.052 | 0.773 | 0.988 | -0.118 | 0.087 |
| hgb | Hemoglobin concentration | IVW (LD-corrected) | 13 | 2.19×10⁻³ | 0.078 | 0.978 | 0.988 | -0.151 | 0.155 |
| rbc | Red blood cell count | IVW | 14 | -0.350 | 0.061 | 9.6×10⁻⁹ | 0.028 | -0.470 | -0.230 |
| rbc | Red blood cell count | MR-Egger | 14 | -0.156 | 0.247 | 0.538 | 0.028 | -0.640 | 0.327 |
| rbc | Red blood cell count | Weighted median | 14 | -0.334 | 0.071 | 2.7×10⁻⁶ | 0.028 | -0.474 | -0.195 |
| rbc | Red blood cell count | IVW (LD-corrected) | 13 | -0.230 | 0.119 | 0.053 | 0.028 | -0.463 | 3.14×10⁻³ |
| hct | Hematocrit | IVW | 14 | -0.129 | 0.043 | 0.002 | 0.992 | -0.213 | -0.046 |
| hct | Hematocrit | MR-Egger | 14 | -0.043 | 0.170 | 0.803 | 0.992 | -0.376 | 0.290 |
| hct | Hematocrit | Weighted median | 14 | -0.121 | 0.056 | 0.030 | 0.992 | -0.230 | -0.012 |
| hct | Hematocrit | IVW (LD-corrected) | 13 | -0.051 | 0.080 | 0.525 | 0.992 | -0.209 | 0.106 |
| mcv | Mean corpuscular volume | IVW | 14 | 0.438 | 0.123 | 3.5×10⁻⁴ | 2.5×10⁻¹⁰ | 0.198 | 0.679 |
| mcv | Mean corpuscular volume | MR-Egger | 14 | 0.226 | 0.505 | 0.663 | 2.5×10⁻¹⁰ | -0.765 | 1.216 |
| mcv | Mean corpuscular volume | Weighted median | 14 | 0.264 | 0.105 | 0.011 | 2.5×10⁻¹⁰ | 0.059 | 0.469 |
| mcv | Mean corpuscular volume | IVW (LD-corrected) | 13 | 0.349 | 0.214 | 0.103 | 2.5×10⁻¹⁰ | -0.071 | 0.769 |
| mch | Mean corpuscular hemoglobin | IVW | 14 | 0.543 | 0.131 | 3.5×10⁻⁵ | 2.4×10⁻¹² | 0.286 | 0.800 |
| mch | Mean corpuscular hemoglobin | MR-Egger | 14 | 0.439 | 0.544 | 0.435 | 2.4×10⁻¹² | -0.626 | 1.505 |
| mch | Mean corpuscular hemoglobin | Weighted median | 14 | 0.361 | 0.131 | 0.006 | 2.4×10⁻¹² | 0.105 | 0.618 |
| mch | Mean corpuscular hemoglobin | IVW (LD-corrected) | 13 | 0.434 | 0.261 | 0.096 | 2.4×10⁻¹² | -0.077 | 0.945 |
| rdw | Red cell distribution width | IVW | 14 | -0.975 | 0.097 | 5.3×10⁻²⁴ | 2.2×10⁻⁵ | -1.165 | -0.786 |
| rdw | Red cell distribution width | MR-Egger | 14 | -0.524 | 0.378 | 0.190 | 2.2×10⁻⁵ | -1.265 | 0.216 |
| rdw | Red cell distribution width | Weighted median | 14 | -0.888 | 0.111 | 1.1×10⁻¹⁵ | 2.2×10⁻⁵ | -1.105 | -0.671 |
| rdw | Red cell distribution width | IVW (LD-corrected) | 13 | -0.979 | 0.160 | 8.5×10⁻¹⁰ | 2.2×10⁻⁵ | -1.291 | -0.666 |
| retic | Reticulocyte count | IVW | 14 | 0.568 | 0.105 | 6.6×10⁻⁸ | 8.2×10⁻⁷ | 0.362 | 0.774 |
| retic | Reticulocyte count | MR-Egger | 14 | 0.547 | 0.436 | 0.234 | 8.2×10⁻⁷ | -0.308 | 1.403 |
| retic | Reticulocyte count | Weighted median | 14 | 0.334 | 0.106 | 0.002 | 8.2×10⁻⁷ | 0.127 | 0.542 |
| retic | Reticulocyte count | IVW (LD-corrected) | 13 | 0.476 | 0.204 | 0.019 | 8.2×10⁻⁷ | 0.077 | 0.875 |

**Table S26. Per-variant z-scores across traits, aligned to the HbA1c-lowering allele**

| **Variant** | **HbA1c (lower)** | **Glucose (random)** | **Type 2 diabetes (FinnGen)** | **Hemoglobin concentration** | **Red blood cell count** | **Hematocrit** | **Mean corpuscular volume** | **Mean corpuscular hemoglobin** | **Red cell distribution width** | **Reticulocyte count** | **SLC5A2 expression, kidney cortex (GTEx)** | **SLC5A2 expression, blood (eQTLGen)** | **Systolic BP** | **Diastolic BP** | **Hypertension (UKB)** | **Hypertension (FinnGen)** |
| --- | --- | --- | --- | --- | --- | --- | --- | --- | --- | --- | --- | --- | --- | --- | --- | --- |
| rs2070896 | 7.058 | -2.135 | -2.280 | 0.361 | -3.187 | -0.429 | 4.689 | 5.513 | -8.256 | 5.303 | -2.499 | 3.682 | 3.508 | 2.650 | 0.965 | 0.213 |
| rs11150620 | 5.130 | -1.031 | -2.568 | -0.081 | -3.190 | -0.613 | 4.480 | 4.975 | -6.285 | 5.297 | -2.131 | 4.027 | 3.513 | 2.792 | 0.644 | 1.096 |
| rs8050328 | 6.793 | -1.905 | -1.710 | 0.192 | -3.163 | -0.193 | 5.007 | 5.308 | -7.718 | 5.913 | -3.157 | 4.439 | 3.917 | 2.982 | 1.226 | 0.553 |
| rs2454908 | 4.210 | -1.200 | -1.087 | -0.893 | -0.016 | -0.509 | -0.839 | -1.297 | -2.100 | 0.816 | -2.047 | 2.528 | 3.783 | 2.761 | -0.099 | 0.462 |
| rs116943658 | 5.123 | -1.400 | -2.209 | 0.056 | -3.235 | -0.447 | 4.700 | 5.163 | -6.924 | 5.441 | -2.800 |  | 3.813 | 2.518 | 0.636 | -0.277 |
| rs28641848 | 4.376 | -1.633 | -2.051 | -0.024 | -3.196 | -0.650 | 4.357 | 4.930 | -6.075 | 4.109 | -2.245 | 4.202 | 2.572 | 1.593 | 0.786 | -0.350 |
| rs9926717 | 4.426 | -1.518 | -2.124 | -0.092 | -3.452 | -0.855 | 4.407 | 5.180 | -6.018 | 3.051 | -1.459 | 5.481 | 3.587 | 2.241 | 1.631 | 0.481 |
| rs111510548 | 3.987 | 0.342 | -1.911 | -0.764 | -2.563 | -1.181 | 2.562 | 3.015 | -4.293 | 1.590 | 0.034 | 5.199 | 2.856 | 1.732 | -0.120 | -0.266 |
| rs3116150 | 5.062 | -1.707 | -0.961 | -1.125 | -0.232 | -0.713 | -0.724 | -1.311 | -2.999 | -0.654 | 1.047 | 1.317 | 2.932 | 1.310 | 0.439 | 1.097 |
| rs6565234 | 5.339 | -2.998 | 0.491 | -0.025 | -0.301 | -0.771 | -0.705 | 0.373 | -1.017 | 1.582 | 0.190 | 3.390 | -0.781 | -1.464 | 0.544 | 1.349 |
| rs8057207 | 5.468 | -1.606 | -1.220 | -1.051 | -3.569 | -2.108 | 2.869 | 4.251 | -4.767 | 4.037 | -0.837 | 5.090 | 4.419 | 3.048 | 1.326 | 0.260 |
| rs67464975 | 5.068 | -2.046 | -1.029 | -1.350 | -1.329 | -1.571 | -0.154 | 0.217 | -3.077 | 1.487 | -0.452 | 3.820 | 3.314 | 2.275 | 1.174 | 0.239 |
| rs28692853 | 6.311 | -1.799 | -0.827 | -0.329 | -1.108 | -0.917 | 0.301 | 1.232 | -5.421 | 0.911 | -0.272 | 3.329 | 3.491 | 1.765 | 1.870 | 0.418 |
| rs13334492 | 4.946 | -1.127 | -1.206 | -0.314 | -0.681 | -0.810 | -0.154 | 0.628 | -3.867 | 0.564 | -0.479 | 2.179 | 3.304 | 1.606 | 1.864 | 0.968 |

*Note:* Values are z-scores aligned to the HbA1c-lowering allele.

**Table S27. Partner-gene expression-anchored MR: *PDZK1IP1* (MAP17) and *SLC9A3* (NHE3), per 1-SD lower expression**

| **Gene** | **Protein** | **Outcome** | **Source** | **β scale** | **Method** | **No. of variants** | **β** | **SE** | **P** | **Estimate** | **95% CI lower** | **95% CI upper** |
| --- | --- | --- | --- | --- | --- | --- | --- | --- | --- | --- | --- | --- |
| *PDZK1IP1* | MAP17 (SGLT2 accessory subunit) | Systolic BP | UK Biobank (MRC-IEU) | SD | IVW | 16 | 4.39×10⁻³ | 2.91×10⁻³ | 0.132 | 4.39×10⁻³ | -1.32×10⁻³ | 0.010 |
| *PDZK1IP1* | MAP17 (SGLT2 accessory subunit) | Diastolic BP | UK Biobank (MRC-IEU) | SD | IVW | 16 | 1.04×10⁻³ | 2.53×10⁻³ | 0.680 | 1.04×10⁻³ | -3.92×10⁻³ | 6.01×10⁻³ |
| *PDZK1IP1* | MAP17 (SGLT2 accessory subunit) | Hypertension | UK Biobank (Dönertaş 2021) | log-odds | IVW | 15 | 0.014 | 5.57×10⁻³ | 0.015 | 1.014 | 1.003 | 1.025 |
| *PDZK1IP1* | MAP17 (SGLT2 accessory subunit) | Hypertension | FinnGen R5 | log-odds | IVW | 15 | 0.036 | 0.012 | 0.002 | 1.036 | 1.013 | 1.060 |
| *PDZK1IP1* | MAP17 (SGLT2 accessory subunit) | Type 2 diabetes | FinnGen R5 | log-odds | IVW | 15 | 0.035 | 0.011 | 0.002 | 1.036 | 1.013 | 1.059 |
| *PDZK1IP1* | MAP17 (SGLT2 accessory subunit) | HbA1c | UK Biobank (Neale lab) | SD | IVW | 16 | 4.73×10⁻³ | 2.51×10⁻³ | 0.059 | 4.73×10⁻³ | -1.82×10⁻⁴ | 9.64×10⁻³ |
| *SLC9A3* | NHE3 (Na+/H+ exchanger 3) | Systolic BP | UK Biobank (MRC-IEU) | SD | IVW | 11 | 0.011 | 2.14×10⁻³ | 1.5×10⁻⁷ | 0.011 | 7.06×10⁻³ | 0.015 |
| *SLC9A3* | NHE3 (Na+/H+ exchanger 3) | Diastolic BP | UK Biobank (MRC-IEU) | SD | IVW | 11 | 5.94×10⁻³ | 2.46×10⁻³ | 0.016 | 5.94×10⁻³ | 1.11×10⁻³ | 0.011 |
| *SLC9A3* | NHE3 (Na+/H+ exchanger 3) | Hypertension | UK Biobank (Dönertaş 2021) | log-odds | IVW | 11 | 0.012 | 6.57×10⁻³ | 0.061 | 1.012 | 0.999 | 1.026 |
| *SLC9A3* | NHE3 (Na+/H+ exchanger 3) | Hypertension | FinnGen R5 | log-odds | IVW | 11 | 0.025 | 9.59×10⁻³ | 0.008 | 1.026 | 1.007 | 1.045 |
| *SLC9A3* | NHE3 (Na+/H+ exchanger 3) | Type 2 diabetes | FinnGen R5 | log-odds | IVW | 11 | 0.017 | 0.014 | 0.206 | 1.017 | 0.991 | 1.045 |
| *SLC9A3* | NHE3 (Na+/H+ exchanger 3) | HbA1c | UK Biobank (Neale lab) | SD | IVW | 11 | -0.013 | 3.55×10⁻³ | 4.2×10⁻⁴ | -0.013 | -0.019 | -5.57×10⁻³ |

*Note:* Bonferroni threshold P < 0.004 (0.05/12; two genes × six outcomes).

**Table S28. STRING v12 interaction partners of SGLT2 (*SLC5A2*)**

| **Protein A** | **Protein B** | **Combined score** | **Neighborhood** | **Fusion** | **Co-occurrence** | **Co-expression** | **Experimental** | **Database** | **Text mining** |
| --- | --- | --- | --- | --- | --- | --- | --- | --- | --- |
| *SLC5A2* | *PDZK1IP1* | 0.925 | 0.000 | 0.000 | 0.000 | 0.060 | 0.900 | 0.000 | 0.268 |
| *SLC5A2* | DPP4 | 0.909 | 0.000 | 0.000 | 0.000 | 0.042 | 0.000 | 0.000 | 0.909 |
| *SLC5A2* | GLP1R | 0.909 | 0.000 | 0.000 | 0.000 | 0.053 | 0.000 | 0.000 | 0.908 |
| *SLC5A2* | ADCY7 | 0.903 | 0.000 | 0.000 | 0.000 | 0.000 | 0.000 | 0.000 | 0.903 |
| *SLC5A2* | INS | 0.885 | 0.000 | 0.000 | 0.000 | 0.076 | 0.000 | 0.000 | 0.881 |
| *SLC5A2* | GCG | 0.883 | 0.000 | 0.000 | 0.000 | 0.000 | 0.000 | 0.000 | 0.883 |
| *SLC5A2* | SLC6A2 | 0.840 | 0.000 | 0.000 | 0.000 | 0.087 | 0.000 | 0.000 | 0.832 |
| *SLC5A2* | SLC2A2 | 0.828 | 0.000 | 0.000 | 0.000 | 0.121 | 0.000 | 0.000 | 0.812 |
| *SLC5A2* | SI | 0.810 | 0.000 | 0.000 | 0.000 | 0.000 | 0.000 | 0.000 | 0.810 |
| *SLC5A2* | REN | 0.802 | 0.000 | 0.000 | 0.000 | 0.075 | 0.000 | 0.000 | 0.795 |
| *SLC5A2* | MGAM | 0.796 | 0.000 | 0.000 | 0.000 | 0.000 | 0.000 | 0.000 | 0.796 |
| *SLC5A2* | *SLC9A3* | 0.795 | 0.000 | 0.000 | 0.000 | 0.049 | 0.000 | 0.000 | 0.794 |
| *SLC5A2* | ACE | 0.780 | 0.000 | 0.000 | 0.000 | 0.070 | 0.000 | 0.000 | 0.773 |
| *SLC5A2* | SLC2A1 | 0.735 | 0.000 | 0.000 | 0.000 | 0.104 | 0.000 | 0.000 | 0.716 |
| *SLC5A2* | NR3C2 | 0.715 | 0.000 | 0.000 | 0.000 | 0.000 | 0.000 | 0.000 | 0.715 |
