## Supplementary material for "Dissecting genetic and pharmacological discordance at the *SLC5A2* locus: implications for drug-target validation": Suppl File 3

**STROBE-MR checklist of recommended items to address in reports of Mendelian randomization studies^1,2^**

*Manuscript: Cardiovascular and glycemic association profiles of HbA1c-anchored genetic instruments at the SLC5A2 locus. Page numbers refer to the submitted manuscript file (Genome Medicine submission).*

| **Item No.** | **Section** | **Checklist item** | **Page No.** | **Relevant text from manuscript** |
| --- | --- | --- | --- | --- |
| 1 | **TITLE and ABSTRACT** | Indicate Mendelian randomization (MR) as the study’s design in the title and/or the abstract if that is a main purpose of the study | 1–2 | Title page: short title “SGLT2 genetic proxies and Mendelian randomization”. Abstract (Methods): two-sample drug-target Mendelian randomization with LD-aware analyses and colocalization; Mendelian randomization listed among the keywords. |
|  | **INTRODUCTION** |  |  |  |
| 2 | **Background** | Explain the scientific background and rationale for the reported study. What is the exposure? Is a potential causal relationship between exposure and outcome plausible? Justify why MR is a helpful method to address the study question | 3–4 | Background, paragraphs 1–4: use of drug-target MR in cardiovascular therapeutic development; SGLT2 biology and BP lowering in randomized trials (≈3–4 mmHg SBP, 1.5–2 mmHg DBP) with candidate mechanisms; previous use of HbA1c-anchored SLC5A2 cis-variants; biological and methodological concerns about their validity (erythrocyte effects on HbA1c, neighboring genes, tissue specificity, correlated variants, sample overlap). |
| 3 | **Objectives** | State specific objectives clearly, including pre-specified causal hypotheses (if any). State that MR is a method that, under specific assumptions, intends to estimate causal effects | 4–5 | Background, final paragraph: aim to evaluate the biological and pharmacological validity of SLC5A2 genetic proxies against BP, hypertension and glycemic phenotypes, and the stated hypothesis. Methods, “Study design and analytical framework” (p. 5): the three core instrumental variable assumptions. |
|  | **METHODS** |  |  |  |
| 4 | **Study design and data sources** | Present key elements of the study design early in the article. Consider including a table listing sources of data for all phases of the study. For each data source contributing to the analysis, describe the following: | 4–7 | Methods, “Study design and analytical framework” (four analytical stages; Figure 1A) and “GWAS and molecular data sources” (pp. 6–7). Data sources, identifiers, sample sizes and units: Additional file 1, Table S2. |
|  | a) | Setting: Describe the study design and the underlying population, if possible. Describe the setting, locations, and relevant dates, including periods of recruitment, exposure, follow-up, and data collection, when available. | 6–7 | Methods, “GWAS and molecular data sources”: two-sample drug-target MR using European-ancestry, sex-combined GWAS summary statistics from UK Biobank, FinnGen release 5, eQTLGen and GTEx v8; data accessed through IEU OpenGWAS in September 2026 (p. 7). Recruitment periods are given in the source publications [30,33–35]. |
|  | b) | Participants: Give the eligibility criteria, and the sources and methods of selection of participants. Report the sample size, and whether any power or sample size calculations were carried out prior to the main analysis | 5–7 | Methods: HbA1c GWAS (n = 344,182; p. 5); cases/controls and sample sizes for each outcome (“Primary cardiovascular outcomes”, “Independent outcome assessment”, “Glycemic pharmacological benchmarks”, pp. 6–7); Additional file 1, Table S2. No a priori power calculation was performed (p. 5). |
|  | c) | Describe measurement, quality control and selection of genetic variants | 5–9 | Methods, “Selection and characterization of HbA1c-anchored genetic instruments” (pp. 5–6): ±250 kb of SLC5A2; eQTL P < 0.001; HbA1c P < 1 × 10⁻⁴; expression–HbA1c colocalization PP > 0.70; clumping r² < 0.8; F-statistics and LD (1000 Genomes EUR). “Allele harmonization and effect scaling” (pp. 7–8). “Regional colocalization” (p. 9): rs8050500 excluded. Variant filtering, palindromic variants and QC: Additional file 1, Supplementary Methods; Tables S1 and S17. |
|  | d) | For each exposure, outcome, and other relevant variables, describe methods of assessment and diagnostic criteria for diseases | 5–7 | Methods: HbA1c (UK Biobank, inverse-rank normalized; p. 5); hypertension (Dönertaş et al., GCST90038604; FinnGen I9_HYPTENS), with source-GWAS covariates (p. 6); SBP/DBP from automated readings, not corrected for antihypertensive medication (p. 6); type 2 diabetes (FinnGen E4_DM2) and random glucose (p. 7); erythrocytic traits and eQTL resources (p. 7). Data-field codes: Additional file 1, Supplementary Methods and Table S2. |
|  | e) | Provide details of ethics committee approval and participant informed consent, if relevant | 25 | Declarations, “Ethics approval and consent to participate”: publicly available summary-level data were used and no new ethical approval was required; approvals and consent were obtained by the original studies. |
| 5 | **Assumptions** | Explicitly state the three core IV assumptions for the main analysis (relevance, independence and exclusion restriction) as well assumptions for any additional or sensitivity analysis | 5; 8–9 | Methods, “Study design and analytical framework” (p. 5): relevance, independence and exclusion restriction, plus the drug-target consideration. “Statistical sensitivity analyses and instrument diagnostics” (pp. 8–9): assumptions of MR-Egger (I²GX) and of conventional estimators for independent instruments. “Regional colocalization” (p. 9): single- vs multiple-causal-variant assumptions. |
| 6 | **Statistical methods: main analysis** | Describe statistical methods and statistics used | 8–9 | Methods, “Primary LD-aware Mendelian randomization analysis” (p. 8): IVW for correlated instruments using the LD matrix (primary; 13 variants) and MR-Egger for correlated instruments. “Statistical sensitivity analyses and instrument diagnostics” (pp. 8–9): clumped IVW (r² < 0.1, < 0.01, < 0.001); conventional IVW, MR-Egger, weighted median and weighted mode. “Independent hypertension assessment and meta-analysis” (p. 9): fixed-effect meta-analysis of UK Biobank and FinnGen. |
|  | a) | Describe how quantitative variables were handled in the analyses (i.e., scale, units, model) | 5–8 | Methods: estimates per 1-SD genetically lower HbA1c on the inverse-rank-normalized scale (p. 5); hypertension coefficients converted from the linear to the log-odds scale (case fraction 0.268; p. 6); binary outcomes as OR; SBP and DBP in SD units with approximate mmHg (SD 19.5 and 10.6 mmHg; “Allele harmonization and effect scaling”, p. 8). |
|  | b) | Describe how genetic variants were handled in the analyses and, if applicable, how their weights were selected | 5; 8 | Methods: 14 correlated cis-variants treated as candidate proxies (p. 5); LD matrix in correlated-instrument models, near-duplicates with \|r\| > 0.95 eligible for exclusion, and rs6565234 excluded from LD-based analyses because it is absent from the LD reference (p. 8); clumping at r² < 0.1, < 0.01 and < 0.001 (p. 8). |
|  | c) | Describe the MR estimator (e.g. two-stage least squares, Wald ratio) and related statistics. Detail the included covariates and, in case of two-sample MR, whether the same covariate set was used for adjustment in the two samples | 6; 8–10 | Methods, “Primary LD-aware Mendelian randomization analysis” and “Statistical sensitivity analyses” (pp. 8–9): IVW and robust estimators; “Expression-anchored genetic instruments” (pp. 9–10): Wald ratio and SMR test. Covariates of the source GWAS are described under “Primary cardiovascular outcomes” (p. 6); covariate sets differed between GWAS (the UK Biobank hypertension GWAS was adjusted for BMI). |
|  | d) | Explain how missing data were addressed | 8 | Methods, “Allele harmonization and effect scaling”: all 14 variants were available for the principal outcomes, so proxy substitution was not required. “Primary LD-aware Mendelian randomization analysis”: rs6565234 was absent from the LD reference and excluded from LD-based analyses. |
|  | e) | If applicable, indicate how multiple testing was addressed | 11 | Methods, “Statistical inference and integrated proxy assessment”: Bonferroni threshold P < 0.017 (0.05/3) for the three primary outcomes; P < 0.004 (0.05/12) for partner-gene analyses; neighboring-gene and erythrocytic analyses described as hypothesis-generating. |
| 7 | **Assessment of assumptions** | Describe any methods or prior knowledge used to assess the assumptions or justify their validity | 5–11 | Relevance: F-statistics (pp. 5–6). Exclusion restriction: Cochran’s Q, MR-Egger intercept with I²GX, single-variant and leave-one-out estimates (pp. 8–9); regional colocalization (p. 9); expression-anchored MR (pp. 9–10); tissue-specific expression (p. 10); neighboring-gene regulation (p. 10); glycemic and erythrocytic traits, based on prior knowledge that HbA1c depends on erythrocyte physiology (pp. 4, 10). |
| 8 | **Sensitivity analyses and additional analyses** | Describe any sensitivity analyses or additional analyses performed (e.g. comparison of effect estimates from different approaches, independent replication, bias analytic techniques, validation of instruments, simulations) | 8–11 | Methods: LD-aware, clumped and conventional estimators and Steiger tests (pp. 8–9); independent FinnGen assessment and meta-analysis (p. 9); colocalization with prior sensitivity and coloc.susie (p. 9); expression-anchored MR, tissue-specific expression, neighboring genes, glycemic/erythrocytic traits and functionally related genes with STRING (pp. 9–11). Further details: Additional file 1, Supplementary Methods. |
| 9 | **Software and pre-registration** |  |  |  |
|  | a) | Name statistical software and package(s), including version and settings used | 11 | Methods, “Software and reproducibility”: R 4.5.1; TwoSampleMR 0.7.11; MendelianRandomization 0.10.0; coloc 5.2.3; susieR 0.14.2; ieugwasr 1.2.0; PLINK 1.9; random seed 2026. Settings: harmonization action = 2 (p. 7), coloc priors (p. 9), correl = TRUE (p. 8); full list in Additional file 1, Supplementary Methods. |
|  | b) | State whether the study protocol and details were pre-registered (as well as when and where) | 5 | Methods, “Study design and analytical framework”: the study protocol was not preregistered. |
|  | **RESULTS** |  |  |  |
| 10 | **Descriptive data** |  |  |  |
|  | a) | Report the numbers of individuals at each stage of included studies and reasons for exclusion. Consider use of a flow diagram | 5–8; 11–12 | Figure 1A (study workflow; to be inserted). Methods (pp. 5–8) and Results, “Characteristics and statistical properties of candidate genetic proxies” (pp. 11–12): 14 variants, all available for the principal outcomes (Additional file 1, Table S4); 13 in LD-adjusted analyses; 3 after clumping at r² < 0.1; rs8050500 excluded from colocalization. Sample sizes: Additional file 1, Table S2. |
|  | b) | Report summary statistics for phenotypic exposure(s), outcome(s), and other relevant variables (e.g. means, SDs, proportions) | 5–8 | Methods: SD of BP (19.5 and 10.6 mmHg; p. 8), case and control numbers and case fraction (0.268; pp. 6–7); HbA1c on the inverse-rank-normalized scale (p. 5). Only summary-level data were available; Additional file 1, Table S2. |
|  | c) | If the data sources include meta-analyses of previous studies, provide the assessments of heterogeneity across these studies | 13 | eQTLGen is a meta-analysis; heterogeneity is reported in the source publication [34]. For the UK Biobank–FinnGen meta-analysis: Cochran’s Q P = 0.69, I² = 0% (Results, “Independent assessment of hypertension associations”; Additional file 1, Table S5). |
|  | d) | For two-sample MR:  i. Provide justification of the similarity of the genetic variant-exposure associations between the exposure and outcome samples  ii. Provide information on the number of individuals who overlap between the exposure and outcome studies | 6–7; 23 | i. All principal samples were of European ancestry; the HbA1c exposure and UK Biobank outcomes come from the same population (Methods, p. 6). ii. Substantial overlap was expected for the UK Biobank outcomes and none for FinnGen and eQTLGen (Methods, “Sample overlap and data access”, p. 7; Additional file 1, Table S18); the resulting bias is discussed in the first limitation (p. 23). |
| 11 | **Main results** |  |  |  |
|  | a) | Report the associations between genetic variant and exposure, and between genetic variant and outcome, preferably on an interpretable scale | 12–13 | Variant–exposure associations: Additional file 1, Table S1. Harmonized variant–exposure and variant–outcome associations: Additional file 2, Table S3. Single-variant estimates: Additional file 1, Table S10 and Figures S2–S3. |
|  | b) | Report MR estimates of the relationship between exposure and outcome, and the measures of uncertainty from the MR analysis, on an interpretable scale, such as odds ratio or relative risk per SD difference | 12–13 | Results, “Cardiovascular associations of HbA1c-anchored genetic instruments” and “Sensitivity of cardiovascular associations…”: primary LD-adjusted estimates first, then sensitivity estimates; OR per 1-SD lower HbA1c for hypertension and type 2 diabetes, SD and approximate mmHg for SBP and DBP, with 95% CIs and P values (Figure 2; Additional file 1, Table S5). |
|  | c) | If relevant, consider translating estimates of relative risk into absolute risk for a meaningful time period | – | Not applicable: estimates reflect lifelong genetic differences and were not translated into absolute risks (Discussion, fifth limitation, p. 24). |
|  | d) | Consider plots to visualize results (e.g. forest plot, scatterplot of associations between genetic variants and outcome versus between genetic variants and exposure) | 12–13 | Figure 2 (forest plot of the three principal estimators); Additional file 1, Figure S3 (scatter plots) and Figure S5 (all estimators). |
| 12 | **Assessment of assumptions** |  |  |  |
|  | a) | Report the assessment of the validity of the assumptions | 11–17 | Results: F-statistics 15.9–49.8 and residual LD (pp. 11–12); heterogeneity, MR-Egger intercept, I²GX, single-variant and leave-one-out analyses (pp. 12–13); colocalization (pp. 13–14); expression-anchored MR (p. 14); glycemic and erythrocytic associations (pp. 14–15); tissue-dependent expression (p. 16); neighboring genes (p. 16). Additional file 1, Tables S6–S7, S11–S14, S20–S26. |
|  | b) | Report any additional statistics (e.g., assessments of heterogeneity across genetic variants, such as I², Q statistic or E-value) | 12–14 | Results: Cochran’s Q P values, MR-Egger intercept P values and I²GX = 0.48 (pp. 12–13); Steiger tests (p. 13); Q and I² for the meta-analysis (p. 13); PP.H3/PP.H4 (pp. 13–14). Additional file 1, Tables S6–S8 and S11–S13. |
| 13 | **Sensitivity analyses and additional analyses** |  |  |  |
|  | a) | Report any sensitivity analyses to assess the robustness of the main results to violations of the assumptions | 12–13 | Results, “Sensitivity of cardiovascular associations to instrument selection and statistical assumptions”: LD-adjusted MR-Egger, clumped and conventional estimates (Additional file 1, Table S5, Figure S5); leave-one-out (Figure S4, Table S9); single-variant estimates (Figures S1–S3, Table S10); independently coded estimators (Table S16). |
|  | b) | Report results from other sensitivity analyses or additional analyses | 13–17 | Results: FinnGen assessment and meta-analysis (p. 13); colocalization with prior sensitivity and coloc.susie (Figure 3; pp. 13–14); expression-anchored MR (Figure 4; p. 14); glycemic and erythrocytic associations (Figure 5; pp. 14–15); tissue-dependent regulation and neighboring genes (Figure 6; p. 16); functionally related genes and STRING (Additional file 1, Figures S7–S9; pp. 16–17). |
|  | c) | Report any assessment of direction of causal relationship (e.g., bidirectional MR) | 13 | Results, “Sensitivity of cardiovascular associations…”: Steiger tests supported the assumed exposure–outcome direction (Additional file 1, Table S8). Bidirectional MR was not performed. |
|  | d) | When relevant, report and compare with estimates from non-MR analyses | 18; 22 | Discussion, “Pharmacological discordance as a signal of uncertain genetic-proxy validity” (p. 18): comparison with randomized trial meta-analyses (SBP ≈3–4 mmHg, DBP 1.5–2 mmHg lower). “Toward multidimensional evaluation…” (p. 22): comparison with previous SGLT2 drug-target MR studies [13–19,24,25]. |
|  | e) | Consider additional plots to visualize results (e.g., leave-one-out analyses) | 13–16 | Figure 3 (regional plots and colocalization), Figure 4 (HbA1c- vs expression-anchored profiles), Figure 5 (glycemic/erythrocytic associations), Figure 6 (tissue and neighboring-gene expression); Additional file 1, Figures S1–S9 (including leave-one-out, Figure S4). |
|  | **DISCUSSION** |  |  |  |
| 14 | **Key results** | Summarize key results with reference to study objectives | 17–18; 24 | Discussion, first paragraph, and Conclusions: HbA1c-anchored instruments were associated with higher SBP and DBP despite evidence of glucose lowering, whereas genetically lower whole-blood SLC5A2 expression was associated with lower BP but higher HbA1c and type 2 diabetes risk; neither strategy reproduced both pharmacological effects. |
| 15 | **Limitations** | Discuss limitations of the study, taking into account the validity of the IV assumptions, other sources of potential bias, and imprecision. Discuss both direction and magnitude of any potential bias and any efforts to address them | 23–24 | Discussion, “Strengths and limitations”: UK Biobank sample overlap and weak-instrument bias; imprecise FinnGen replication and BMI-adjusted hypertension GWAS; attenuated MR-Egger estimates and single-variant expression instrument; window-dependent colocalization and limited power; inverse-rank-normalized exposure and approximate BP conversions; hypothesis-generating erythrocytic and neighboring-gene analyses; European ancestry and sex-combined data. |
| 16 | **Interpretation** |  |  |  |
|  | a) | Meaning: Give a cautious overall interpretation of results in the context of their limitations and in comparison with other studies | 17–23 | Discussion, all subsections: interpretation against randomized trial evidence [6–12] and previous MR studies [13–19,24,25]; discordance treated as uncertainty about proxy validity, not as evidence that SGLT2 inhibition raises BP (p. 18); hypothesis-generating analyses labelled as such. |
|  | b) | Mechanism: Discuss underlying biological mechanisms that could drive a potential causal relationship between the investigated exposure and the outcome, and whether the gene-environment equivalence assumption is reasonable. Use causal language carefully, clarifying that IV estimates may provide causal effects only under certain assumptions | 18–22 | Discussion: lifelong genetic variation vs pharmacological inhibition (p. 18); erythrocytic contribution to HbA1c (“Biomarker-based instruments…”); neighboring genes including ARMC5 (“Cis-regulatory architecture…”); tissue relevance, expression vs protein activity and SGLT2–MAP17 coupling (“Tissue relevance…”). Associative language is used throughout. |
|  | c) | Clinical relevance: Discuss whether the results have clinical or public policy relevance, and to what extent they inform effect sizes of possible interventions | 22–24 | Discussion, “Toward multidimensional evaluation of cardiovascular drug-target genetic proxies” and Conclusions: implications for cardiovascular precision medicine; the findings do not challenge the established benefits of SGLT2 inhibitors; genetic estimates are not interpreted as drug effect sizes. |
| 17 | **Generalizability** | Discuss the generalizability of the study results (a) to other populations, (b) across other exposure periods/timings, and (c) across other levels of exposure | 18; 24 | (a) European ancestry and sex-combined data (final limitation, p. 24). (b) Lifelong genetic perturbation vs treatment started in adulthood, and trial vs general populations (p. 18). (c) Standardized estimates cannot be equated with drug-induced HbA1c or BP changes (fifth limitation, p. 24). |
|  | **OTHER INFORMATION** |  |  |  |
| 18 | **Funding** | Describe sources of funding and the role of funders in the present study and, if applicable, sources of funding for the databases and original study or studies on which the present study is based | 26 | Declarations, “Funding”: College of Health and Life Sciences, Hamad Bin Khalifa University; the funder had no role in the design or conduct of the study. Funding of the source studies is described in their publications [30,33–35]. |
| 19 | **Data and data sharing** | Provide the data used to perform all analyses or report where and how the data can be accessed, and reference these sources in the article. Provide the statistical code needed to reproduce the results in the article, or report whether the code is publicly accessible and if so, where | 25 | Declarations, “Availability of data and materials”: IEU OpenGWAS (identifiers in Additional file 1, Table S2), FinnGen, eQTLGen, GTEx, STRING and the 1000 Genomes LD reference; analysis code at https://github.com/NismabiG/SGLT2-drug-target-MR. |
| 20 | **Conflicts of Interest** | All authors should declare all potential conflicts of interest | 25 | Declarations, “Competing interests”: the authors declare that they have no competing interests. |

This checklist is copyrighted by the Equator Network under the Creative Commons Attribution 3.0 Unported (CC BY 3.0) license.

1. Skrivankova VW, Richmond RC, Woolf BAR, Yarmolinsky J, Davies NM, Swanson SA, et al. Strengthening the Reporting of Observational Studies in Epidemiology Using Mendelian Randomization: the STROBE-MR statement. JAMA. 2021;326:1614–1621.

2. Skrivankova VW, Richmond RC, Woolf BAR, Davies NM, Swanson SA, VanderWeele TJ, et al. Strengthening the Reporting of Observational Studies in Epidemiology using Mendelian Randomisation (STROBE-MR): explanation and elaboration. BMJ. 2021;375:n2233.
